# Longitudinal fixel-based analysis reveals degeneration of speech motor white matter networks in nonfluent primary progressive aphasia

**DOI:** 10.64898/2026.11.29.26369220

**Authors:** Jessica L Hazelton, Ting-Chih Chuang, Sophie Matis, Halle Quang, Penelope Monroe, Olivier Piguet, Kirrie Ballard, Ramon Landin-Romero

**Author notes:** These authors contributed equally to the manuscript (Jessica L Hazelton, Ting-Chih Chuang). **Corresponding author:** A/Prof Ramon Landin-Romero, Brain and Mind Centre, The University of Sydney 94 Mallet St, Camperdown, NSW 2050, Australia.

## Abstract

Speech production depends on distributed white matter networks. How degeneration of these networks, however, relates to progressive motor speech impairment in primary progressive aphasia (PPA) remains unclear. Previous characterisations of white matter integrity in PPAs have largely used diffusion tensor imaging analyses. Single-orientation tensor metrics, however, cannot accurately model crossing fibres and offer limited biological specificity. Fixel-based analysis (FBA) addresses these limitations by resolving individual fibre populations within each voxel. We applied whole-brain FBA, with a two-stage longitudinal slope approach, to characterise fibre-specific degeneration in the nonfluent (nfvPPA) and logopenic (lvPPA) variants of PPA, and the relationship with acoustic measures of motor speech over time.

One hundred and eight people (36 nfvPPA, 36 lvPPA, and 36 healthy controls) participated. People with PPA were followed annually. Longitudinal diffusion MRI scans were available for 41 people with PPA (19 nfvPPA, 22 lvPPA; 104 scans in total), and speech assessments(64 nfvPPA, 78 lvPPA; 142 assessments in total) were followed for up to 3.3 years. Word duration and the pairwise variability index (PVI), a measure of stress contrast, were derived from a word repetition task.

Speech timing deteriorated in nfvPPA only. At baseline, fibre density and cross-section (FDC) was reduced in callosal and left fronto-subcortical motor pathways in nfvPPA and in left temporoparietal pathways in lvPPA. Over time, more extensive white matter degeneration was observed than previously reported. In nfvPPA, the pattern of decline followed association, commissural, and subcortical-cortical pathways bilaterally. Whereas, in lvPPA, the pattern of decline was extensive and spread from temporoparietal pathways to include association, commissural, limbic, projection, subcortical, and cerebellar pathways bilaterally. In nfvPPA only, speech timing measures at baseline was associated with FDC of corticospinal, cortico-pontine, cerebellar, and thalamo- and striato-cortical projections. Significant associations between FDC and speech measures over time were observed, with right-lateralised striato-cortical regions associated with worse PVI, in line with disease progression in nfvPPA.

Together, acoustic speech measures and fixel-based metrics of speech-motor pathways represent promising, clinically feasible markers for tracking disease progression in nfvPPA. This work advances the development of diffusion MRI biomarkers for disease monitoring and therapeutic trials in PPA and may be applied to other neurodegenerative diseases.

## Introduction

Speech production is a complex neurological process requiring coordinated integration of motor planning, programming, execution, and sensory feedback to transform linguistic representations into fluent spoken output (Ackermann & Ziegler, 2010; Jürgens, 2002). Contemporary models conceptualise speech motor control as an emergent property of distributed feedforward and feedback processes (Maas et al., 2015). These processes span frontal, temporal, parietal, subcortical, and cerebellar regions interconnected by large-scale white matter networks (Ackermann & Ziegler, 2010; Guenther, 2016; Guenther et al., 2006). Disruption of these networks can result in motor speech disorders, including dysarthria and apraxia of speech (AOS) (Ballard et al., 2000; Duffy, 2012; Josephs et al., 2014; Josephs et al., 2012). Dysarthria primarily reflects impairments in neuromuscular execution, whereas AOS is characterised by impaired spatiotemporal planning and programming of speech movements. Given the distributed nature of the speech motor system (Guenther, 2016; New et al., 2015), understanding how neurodegeneration affects underlying white matter pathways may provide insight into the mechanisms driving progressive speech impairment.

Primary progressive aphasia (PPA) provides a unique opportunity to investigate how degeneration of distinct large-scale brain networks gives rise to progressive speech and language dysfunction. PPA is a neurodegenerative dementia syndrome characterised by gradual deterioration of language and is classified into three major variants: nonfluent/agrammatic variant PPA (nfvPPA), logopenic variant PPA (lvPPA), and semantic variant PPA (Gorno-Tempini et al., 2011; Kertesz et al., 2024). The present study focuses on nfvPPA and lvPPA. This focus is because both variants may present clinically with reduced speech fluency, despite distinct cognitive, neuroanatomical, and pathological profiles driving disease (Kertesz et al., 2024). In nfvPPA, speech production is often effortful and characterised by halting speech, agrammatism, and/or AOS. In contrast, lvPPA is predominantly characterised by word-finding difficulties and phonological processing deficits, with relatively preserved speech motor planning (Gorno-Tempini et al., 2011; Josephs et al., 2014; Leyton et al., 2012). Pathologically, nfvPPA is most frequently associated with frontotemporal lobar degeneration and tau pathology, whereas lvPPA is typically associated with Alzheimer’s disease pathology (Kertesz et al., 2024; Mesulam et al., 2008). Distinguishing these syndromes remains challenging, particularly early in the disease course when impaired fluency is prominent in both conditions. Understanding their neural mechanisms remains clinically important (Josephs et al., 2014; Landin-Romero et al., 2024; Landin-Romero et al., 2021; Leyton et al., 2019; Leyton et al., 2012), given their distinct disease trajectories, prognoses, and therapeutic implications.

Objective acoustic measures have emerged as sensitive markers of speech impairment in PPA (Antonicelli et al., 2026; Vonk et al., 2026), providing a bridge between clinical symptoms and their underlying neurobiology. Word duration reflects articulation rate and overall speech slowing (Ash et al., 2019; Cordella et al., 2019). Although prolonged word duration is frequently observed in nfvPPA, it is a relatively non-specific marker that may reflect disruption at multiple stages of speech production (Ash et al., 2019). In contrast, the normalised pairwise variability index (PVI) quantifies lexical stress contrast and rhythmic timing through the relative duration of adjacent vowels within multisyllabic words (Ballard et al., 2016; Ballard et al., 2014; Duffy et al., 2017). Reduced PVI values reflect diminished stress contrasts between syllables and are thought to capture impairments in the temporal coordination of speech movements associated with AOS. Previous cross-sectional and longitudinal studies, including our own work, have shown that word duration and PVI differentiate nfvPPA from lvPPA and progressively deteriorate over time, particularly in nfvPPA (Ash et al., 2019; Cordella et al., 2019; Landin-Romero et al., 2021). Together, these findings support acoustic measures of speech timing as sensitive behavioural markers of disease progression, while the white matter mechanisms underlying their deterioration remain poorly understood.

The network degeneration hypothesis proposes that pathogenic proteins spread through the brain along structurally connected pathways in a prion-like manner, leading to progressive dysfunction of large-scale neural networks beyond the initial site of pathology (Raj et al., 2012; Seeley et al., 2009; Vogel et al., 2020; Warren et al., 2013; Zhou et al., 2012). Converging neuropathological, animal, and neuroimaging evidence supports this framework (Vogel et al., 2023), although the mechanisms underlying disease propagation in the human brain remain incompletely understood. PPA is well suited to investigating network-based neurodegeneration because its clinical variants target distinct yet partially overlapping speech and language networks (Kumfor et al., 2016; Landin-Romero & Piguet, 2017; Leyton et al., 2019; Leyton et al., 2012). In nfvPPA, degeneration initially affects left inferior frontal, premotor, and insular regions before extending to interconnected frontal, subcortical, and contralateral homologous regions (Landin-Romero et al., 2024; Landin-Romero et al., 2021). In contrast, lvPPA preferentially affects the left temporoparietal language network, with degeneration extending to interconnected posterior cortical and subcortical systems (Landin-Romero et al., 2024; Landin-Romero et al., 2021; Leyton et al., 2019). These syndrome-specific trajectories are consistent with network-based models of disease spread, yet the white matter changes underpinning these processes remain incompletely characterised.

To date, most diffusion MRI studies in nfvPPA and lvPPA have relied on diffusion tensor imaging (DTI), demonstrating abnormalities in major speech and language pathways, including the arcuate fasciculus, superior longitudinal fasciculus, uncinate fasciculus, and frontal association tracts (Agosta et al., 2013; Agosta et al., 2012; Mandelli et al., 2014; Michelutti et al., 2025; Schwindt et al., 2013; Singh et al., 2023), with temporoparietal involvement in lvPPA (Singh et al., 2023). Conventional DTI metrics, such as fractional anisotropy and mean diffusivity, have limited biological specificity and are particularly difficult to interpret in regions containing crossing fibre populations, which comprise a substantial proportion of white matter voxels (Calamante, 2019; Jeurissen et al., 2013; Jones et al., 2013; Wheeler-Kingshott & Cercignani, 2009). Fixel-based analysis (FBA) addresses these limitations by resolving multiple fibre populations within a voxel and enabling fibre-specific characterisation of white matter degeneration (Dhollander et al., 2021; Raffelt et al., 2015; Raffelt et al., 2017; Tournier et al., 2019). FBA provides complementary metrics: fibre density (FD), sensitive to microstructural changes; fibre cross-section (FC), reflecting macroscopic changes in fibre bundle morphology; and their combined measure of overall white matter integrity (FDC) (Raffelt et al., 2017). These metrics offer greater anatomical specificity and complementary insights into white matter degeneration than conventional DTI approaches (Ahmadi et al., 2024; Dhollander et al., 2021; Mandelli et al., 2026; Mito et al., 2018; Raffelt et al., 2017). These qualities make FBA well suited to investigating network mechanisms of disease progression in PPA (Tian & Whitwell, 2026).

Several gaps are outstanding in the current literature. For instance, previous diffusion MRI investigations in PPA have been predominantly cross-sectional, involved relatively short follow-up periods (∼12 months), relied on conventional DTI-derived metrics, or focused on predefined tracts only, limiting our ability to characterise fibre-specific mechanisms of disease progression (Agosta et al., 2013; Agosta et al., 2012; Lam et al., 2014; Mandelli et al., 2014; Schwindt et al., 2013; Singh et al., 2023). Consequently, it remains unclear how fibre-specific white matter degeneration evolves over time in nfvPPA and lvPPA and how these changes may relate to progressive speech impairment. This question is particularly relevant given the sensitivity of objective acoustic markers, such as word duration and PVI, to the presence and progression of motor speech dysfunction in nfvPPA (Ballard et al., 2014; Landin-Romero et al., 2021). Addressing this gap could provide mechanistic insight into speech motor network degeneration while advancing diffusion MRI biomarkers for disease monitoring and therapeutic trials in PPA.

The present study investigated the relationship between progressive speech impairment and white matter degeneration in nfvPPA and lvPPA using objective acoustic measures and FBA. We first characterised baseline and longitudinal profiles of speech impairment and white matter degeneration in both variants. We then examined associations between acoustic speech measures and whole-brain FBA metrics at baseline, and whether degeneration of specific white matter pathways was associated with worsening speech performance over time (Ballard et al., 2014; Landin-Romero et al., 2021). We hypothesised that: (i) nfvPPA would show greater longitudinal deterioration in speech timing than lvPPA; (ii) FBA would reveal progressive degeneration predominantly within frontal and fronto-subcortical speech motor networks in nfvPPA, and temporoparietal networks in lvPPA; and (iii) worsening speech performance in nfvPPA would be associated with degeneration of speech motor pathways.

## Methods

### 2.1. Participants

Seventy-two individuals diagnosed with primary progressive aphasia (36 nfvPPA, 36 lvPPA) and 36 healthy controls (HC) were recruited through FRONTIER, the specialist young-onset dementia research clinic at the University of Sydney (Figure 1 for workflow). All participants underwent comprehensive multidisciplinary assessment, including neurological examination, neuropsychological testing, speech-language assessment, and structural neuroimaging. Diagnoses were established according to current consensus criteria for PPA (Gorno-Tempini et al., 2011). Disease severity was quantified using the Frontotemporal Dementia Rating Scale (FRS)(Mioshi et al., 2010). Global cognitive function was assessed using the Addenbrooke’s Cognitive Examination (ACE-R or ACE-III)(Hsieh et al., 2013; Mioshi et al., 2006), which were harmonized based on previously published algorithms (So et al., 2018). Participants with PPA underwent annual clinical and neuroimaging follow-up, with assessments spanning up to four clinical visits (Table 1).

**Figure 1.**
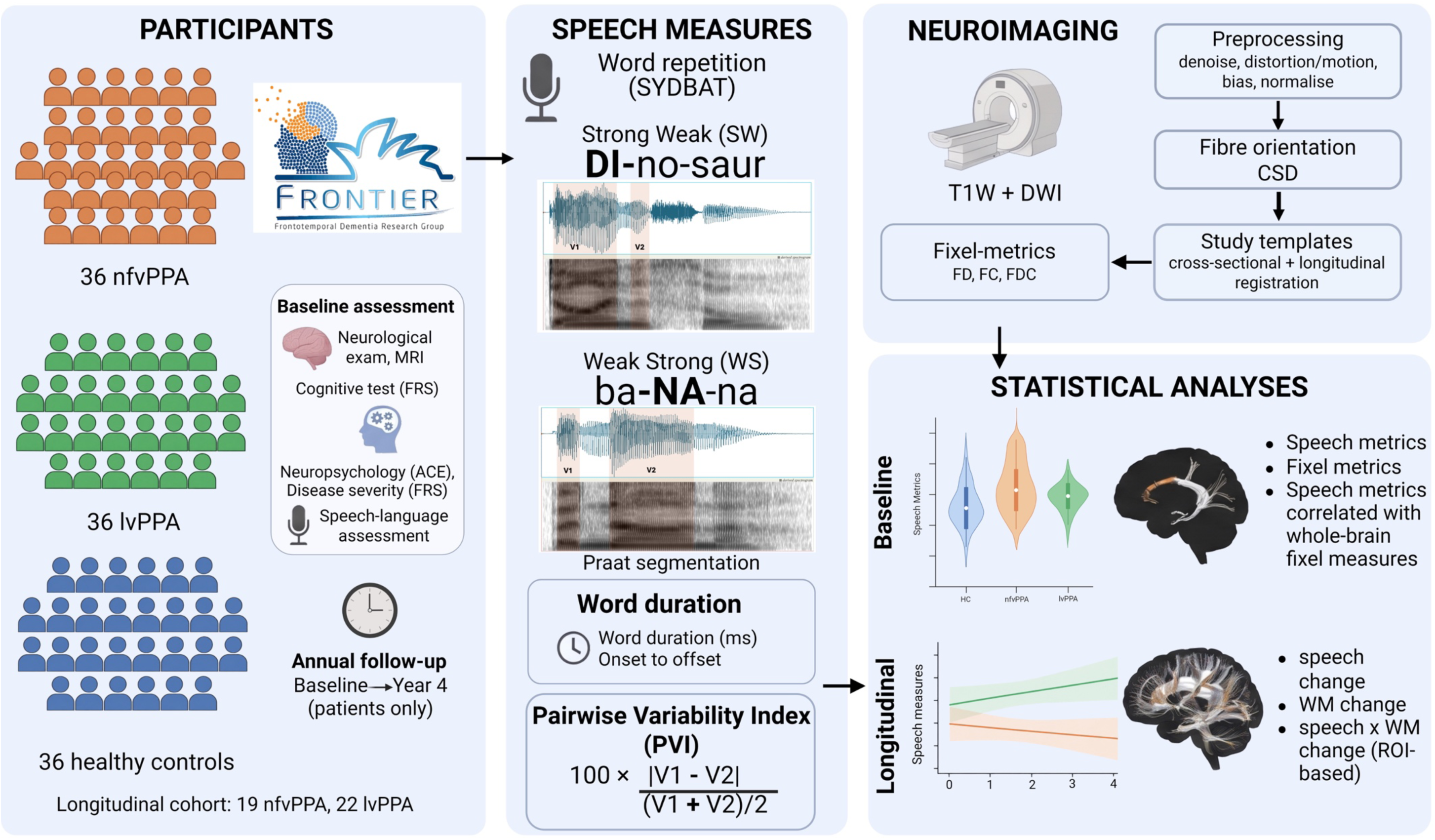
Workflow diagram of the current study. Note. Created in BioRender. Hazelton, J. (2027) https://BioRender.com/m0xdyt0

**Table 1.**
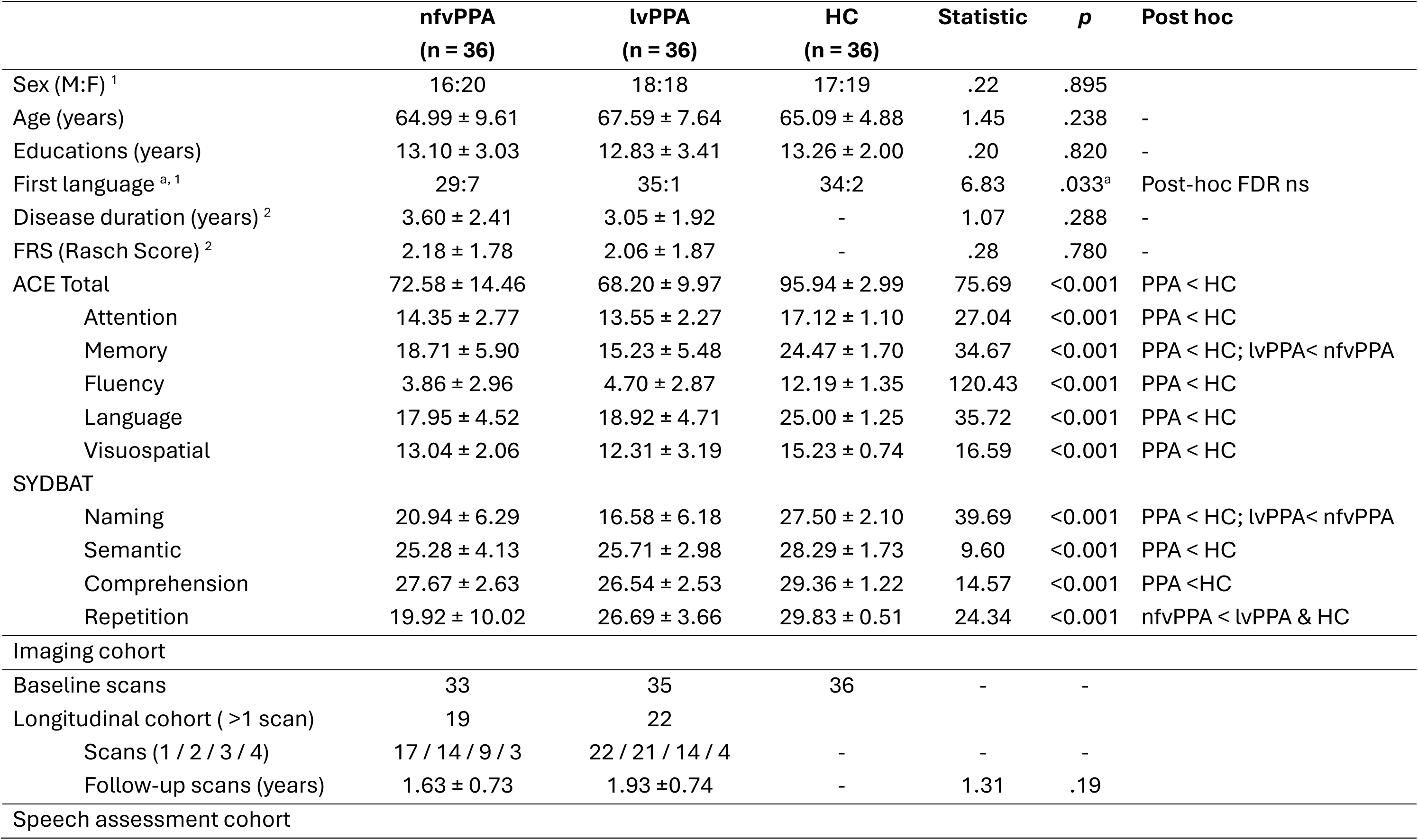
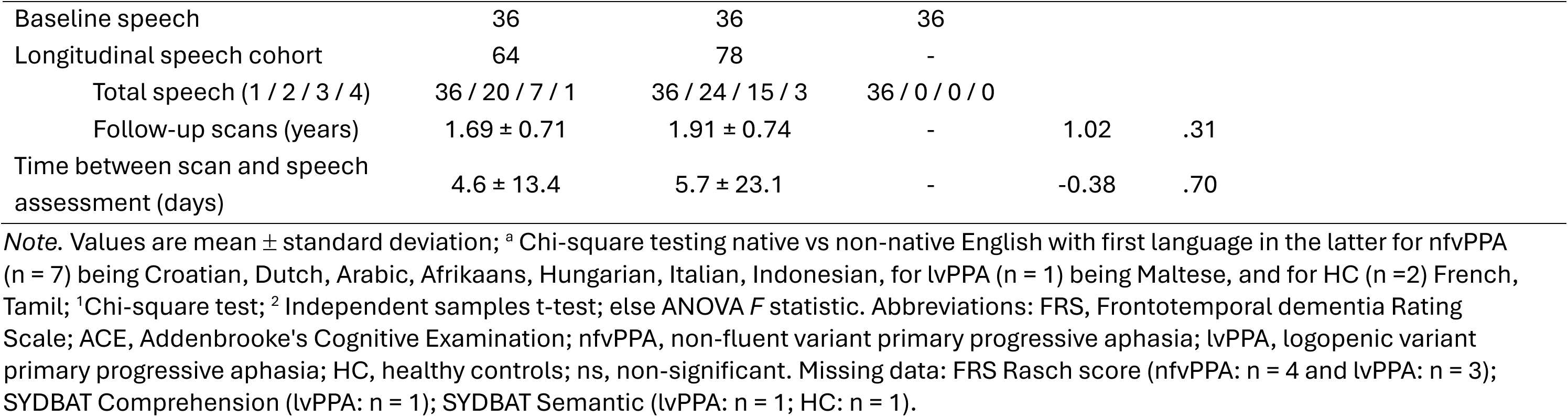
Baseline demographic and clinical characteristics across groups.

|  | **nfvPPA<br>(n = 36)** | **lvPPA<br>(n = 36)** | **HC<br>(n = 36)** | **Statistic** | ***p*** | **Post hoc** |
|---|---|---|---|---|---|---|
| Sex (M:F)<sup>1</sup> | 16:20 | 18:18 | 17:19 | .22 | .895 |  |
| Age (years) | 64.99 ± 9.61 | 67.59 ± 7.64 | 65.09 ± 4.88 | 1.45 | .238 | - |
| Educations (years) | 13.10 ± 3.03 | 12.83 ± 3.41 | 13.26 ± 2.00 | .20 | .820 | - |
| First language<sup>a, 1</sup> | 29:7 | 35:1 | 34:2 | 6.83 | .033<sup>a</sup> | Post-hoc FDR ns |
| Disease duration (years)<sup>2</sup> | 3.60 ± 2.41 | 3.05 ± 1.92 | - | 1.07 | .288 | - |
| FRS (Rasch Score)<sup>2</sup> | 2.18 ± 1.78 | 2.06 ± 1.87 | - | .28 | .780 | - |
| ACE Total | 72.58 ± 14.46 | 68.20 ± 9.97 | 95.94 ± 2.99 | 75.69 | <0.001 | PPA < HC |
| Attention | 14.35 ± 2.77 | 13.55 ± 2.27 | 17.12 ± 1.10 | 27.04 | <0.001 | PPA < HC |
| Memory | 18.71 ± 5.90 | 15.23 ± 5.48 | 24.47 ± 1.70 | 34.67 | <0.001 | PPA < HC; lvPPA< nfvPPA |
| Fluency | 3.86 ± 2.96 | 4.70 ± 2.87 | 12.19 ± 1.35 | 120.43 | <0.001 | PPA < HC |
| Language | 17.95 ± 4.52 | 18.92 ± 4.71 | 25.00 ± 1.25 | 35.72 | <0.001 | PPA < HC |
| Visuospatial | 13.04 ± 2.06 | 12.31 ± 3.19 | 15.23 ± 0.74 | 16.59 | <0.001 | PPA < HC |
| SYDBAT |  |  |  |  |  |  |
| Naming | 20.94 ± 6.29 | 16.58 ± 6.18 | 27.50 ± 2.10 | 39.69 | <0.001 | PPA < HC; lvPPA< nfvPPA |
| Semantic | 25.28 ± 4.13 | 25.71 ± 2.98 | 28.29 ± 1.73 | 9.60 | <0.001 | PPA < HC |
| Comprehension | 27.67 ± 2.63 | 26.54 ± 2.53 | 29.36 ± 1.22 | 14.57 | <0.001 | PPA <HC |
| Repetition | 19.92 ± 10.02 | 26.69 ± 3.66 | 29.83 ± 0.51 | 24.34 | <0.001 | nfvPPA < lvPPA & HC |
| Imaging cohort |  |  |  |  |  |  |
| Baseline scans | 33 | 35 | 36 | - | - |  |
| Longitudinal cohort ( >1 scan) | 19 | 22 |  |  |  |  |
| Scans (1 / 2 / 3 / 4) | 17 / 14 / 9 / 3 | 22 / 21 / 14 / 4 | - | - | - |  |
| Follow-up scans (years) | 1.63 ± 0.73 | 1.93 ±0.74 | - | 1.31 | .19 |  |
| Speech assessment cohort |  |  |  |  |  |  |
| Baseline speech | 36 | 36 | 36 |  |  |  |
| Longitudinal speech cohort | 64 | 78 | - |  |  |  |
| Total speech (1 / 2 / 3 / 4) | 36 / 20 / 7 / 1 | 36 / 24 / 15 / 3 | 36 / 0 / 0 / 0 |  |  |  |
| Follow-up scans (years) | 1.69 ± 0.71 | 1.91 ± 0.74 | - | 1.02 | .31 |  |
| Time between scan and speech assessment (days) | 4.6 ± 13.4 | 5.7 ± 23.1 | - | -0.38 | .70 |  |

*Note.* Values are mean ± standard deviation; <sup>a</sup> Chi-square testing native vs non-native English with first language in the latter for nfvPPA (n = 7) being Croatian, Dutch, Arabic, Afrikaans, Hungarian, Italian, Indonesian, for lvPPA (n = 1) being Maltese, and for HC (n =2) French, Tamil; <sup>1</sup>Chi-square test; <sup>2</sup> Independent samples t-test; else ANOVA *F* statistic. Abbreviations: FRS, Frontotemporal dementia Rating Scale; ACE, Addenbrooke's Cognitive Examination; nfvPPA, non-fluent variant primary progressive aphasia; lvPPA, logopenic variant primary progressive aphasia; HC, healthy controls; ns, non-significant. Missing data: FRS Rasch score (nfvPPA: n = 4 and lvPPA: n = 3); SYDBAT Comprehension (lvPPA: n = 1); SYDBAT Semantic (lvPPA: n = 1; HC: n = 1).

For all participants, exclusion criteria included a history of major psychiatric illness, other neurological disorders, substance misuse, traumatic brain injury with loss of consciousness > 5 minutes, MRI contraindications, and limited English proficiency. Participants were required to have acquired English before the age of 12 years and completed at least 10 years of formal English education. Healthy controls were additionally required to score ≥88/100 on the ACE and have no evidence of cognitive impairment.

The study was approved by the University of Sydney Human Research Ethics Committee (HREC2020-244; HREC2020-408), and all participants provided written informed consent in accordance with the Declaration of Helsinki.

### 2.2 Speech assessments

Speech samples were obtained from the repetition subtest of the Sydney Language Battery (SYDBAT)(Savage et al., 2013). Participants repeated a series of three-syllable words with either strong-weak (SW) or weak-strong (WS) stress patterns. The final stimulus set included five SW words (i.e., bicycle, dinosaur, cardigan, motorbike, barbecue) and seven WS words (i.e., banana, computer, pagoda, potato, tomato, pyjamas, zucchini). Speech recordings were analysed using Praat (www.praat.org). For each word, the onset and offset of individual phonemes were manually identified according to established acoustic segmentation procedures (Peterson & Lehiste, 1960). As the vowels of the selected words were adjacent to a plosive (e.g., /b, d, k/), a fricative or affricate (e.g., /s, dʒ/) or a nasal (e.g., /m, n/), boundaries between phonemes were well-demarcated, making the transcription reliable (Alwan et al., 2011; Styler, 2022). Using the durations (milliseconds), two measures were extracted for each production: whole word duration and the pairwise variability index (PVI). Word duration was calculated as the interval between the onset of the initial phoneme and the offset of the final phoneme and served as a measure of articulation rate (i.e., all words were three syllables in length and so duration is equivalent to the rate measure of syllables/sec). PVI quantifies stress contrast by measuring the relative duration difference between adjacent vowels within multisyllabic words and normalising by individual speaker rate, to provide an objective measure of speech rhythm and temporal control.

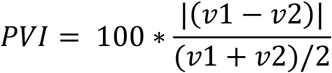

where *V*_1_and *V*_2_represent the durations of the first and second vowels respectively. Median values across words within each stress category were calculated for each participant, resulting in four speech metrics: SW word duration, WS word duration, SW PVI, WS PVI. Inter-rater reliability was assessed on 20% of recordings and demonstrated excellent agreement (r = 0.93, p < .001, mean difference of 18.78 milliseconds and standard error of mean = 1.16 milliseconds).

### 2.3. MRI acquisition and fixel-based analysis

#### 2.3.1 MRI acquisition

MRI data were acquired on a 3T Philips scanner equipped with an 8-channel head coil. For each participant, two high-resolution three-dimensional T1-weighted structural scans and a diffusion-weighted imaging (DWI) sequence were obtained. T1-weighted images were acquired in the coronal plane using the following parameters: matrix size = 256 × 256, 200 slices, 1 mm isotropic voxel resolution, slice thickness = 1 mm, echo time (TE) = 2.6 ms, repetition time (TR) = 5.8 ms, and flip angle = 8°. Diffusion-weighted imaging used 32 non-collinear gradient directions (TR = 8400ms, TE = 68 ms, b = 1000 s/mm2, 55 slices, 2.5 mm isotropic resolution, FOV 240×240 mm, 96×96 matrix, flip angle 90 degrees), plus 2 b = 0 s/mm2 reference images.

#### 2.3.2 Pre-processing and data reduction

##### 2.3.2.1 Standard Preprocessing

Diffusion MRI data were processed using the standard FBA framework implemented in MRtrix3 (version 3.0.8) (Raffelt et al., 2017; Tournier et al., 2019). Preprocessing included denoising, Gibb’s ringing removal, correction for eddy-current induced distortions and participant motion, bias field correction, and global intensity normalisation. A study-specific white matter response function was estimated across all participants following the method proposed by (Tournier et al., 2013), enabling the derivation of a common response function for fibre orientation estimation across the cohort.

##### 2.3.2.2 Imaging sample

During diffusion MRI preprocessing, four participants (three nfvPPA and one lvPPA) were excluded due to unsuccessful mask generation. Behavioural data from these participants were retained for all non-imaging analyses. A total of 104 baseline MRI scans (33 nfvPPA, 35 lvPPA, and 36 HC) were included in the cross-sectional imaging analyses. In the longitudinal analyses, a total of 106 scans were used where participants had > 1 MRI scan available (43 nfvPPA scans; 61 lvPPA scans)(Table 1). MRI and speech assessments were acquired within close temporal proximity (Table 1).

##### 2.3.2.3 Upsampling

To improve anatomical contrast and registration accuracy, diffusion images were upsampled to 1.25 mm isotropic voxel resolution prior to template construction. Fibre orientation distributions (FODs) were subsequently estimated using constrained spherical deconvolution (CSD) (Tournier et al., 2007), which resolves multiple fibre populations within individual voxels and provides a fibre-specific representation of white matter architecture. This approach overcomes a key limitation of conventional diffusion tensor imaging (DTI), which is unable to accurately characterise crossing-fibre regions.

##### 2.3.2.4 Baseline template creation

A study-specific baseline template was created based on a representative subset of 36 participants (12 nfvPPA, 12 lvPPA, and 12 HC), selected following visual quality assessment. Demographic details of the participants selected for template creation are reported in Supplementary Table 1. Individual FOD images from all participants were then non-linearly registered to this representative template. Participant-specific brain masks were transformed into template space and combined to generate a study-specific template mask encompassing all participants.

##### 2.3.2.5 Longitudinal template creation

PPA groups with at least two scans that passed quality control were included in the longitudinal analysis (nfvPPA = 19; lvPPA = 22). Template creation of a study-specific unbiased FOD template for longitudinal analysis followed previously published methods (Genc et al., 2018). For the longitudinal template, 28 subjects (nfvPPA = 14; lvPPA = 14) were randomly selected from the longitudinal cohort to produce a subject-specific intra-template (Supplementary Table 2). Here, for each selected subject, data from all available timepoints were used to compute an individual subject-specific template. These intra-templates were entered as input for generation of a single inter-subject template. Individual FOD data from every subject and timepoint were registered to it, and FD, FC, and FDC metrics extracted following the same procedure used for the baseline template.

##### 2.3.2.6 Fixel based metrics

Fibre density and cross-section (FDC) was selected as the primary index of white matter degeneration as it captures both microscopic fibre density loss and macroscopic tract atrophy (Raffelt et al., 2017). Fixel-wise metrics were generated by segmenting fibre populations (fixels) from the study-specific FOD template, reorienting them into template space, and assigning each participant’s fixels to their corresponding template fixels according to established FBA procedures (Raffelt et al., 2017). This methodology enables fibre population-specific quantification of white matter degeneration, even in regions containing complex crossing-fibre architecture.

### 2.4. Statistical analyses

Analyses were conducted in python (v3.13.9) using pandas (v2.2.3), SciPy (v1.15.3), and statsmodels (v0.14.4) and in R (v 4.5.1) using lme4 (2.0.6), lmerTest (3.2.1) and emmeans (2.0.4) packages. Figures were produced with Matplotlib (3.10.0) and seaborn (0.13.2). All group level data and unique code supporting analyses are available here (https://github.com/jhaz7639/WM_AOS_PPA).

#### 2.4.1. Demographic and clinical characteristics

Group differences for continuous demographic and clinical variables (e.g., age, education, ACE, and SYDBAT subtests) were assessed using separate one-way analyses of variance (ANOVA), followed by Sidak-corrected post hoc comparisons. Independent t tests were used for patient-only comparisons (e.g., disease duration, FRS). Categorical variables were analysed using chi-square tests (e.g., sex, first language spoken). Statistical significance was set at *p*<.05.

#### 2.4.2. Baseline and longitudinal speech measures

Group differences in baseline speech performance (SW word duration, WS word duration, SW PVI, and WS PVI) were assessed using one-way ANOVA with Sidak-corrected post hoc comparisons where appropriate.

Longitudinal changes in speech performance were examined using linear mixed-effects (LME) models, to account for unequal follow-up intervals, missing observations, variable numbers of assessments across participants, and expected attrition in longitudinal clinical cohorts (Fitzmaurice et al., 2011). Separate models were fitted for each speech measure (SW PVI; SW Duration; WS PVI; and WS Duration) including all available observations. In total, the models included142 assessments from 72 participants (nfvPPA: n = 36; lvPPA: n = 36)(Table 1) who contributed one to five assessments over a maximum follow-up of 3.3 years. Each model included diagnosis, time (continuous in days), and time x diagnosis interaction as fixed effects. A random intercept for participant accounted for repeated assessment. The primary outcome of interest was the diagnosis x time interaction, which tested whether rates differed between nfvPPA and lvPPA. To characterise significant interactions, the rate of change within each group was estimated from the model and expressed per year, along with the between-group difference in annual rate of change. Estimated marginal means were derived for each group over time (0, 365, 730, 1095) with group differences at each of these time points tested with Sidak-corrected pairwise comparisons. Effect sizes were reported as unstandardised annual rate of change with 95% CI. Between group differences were reported as Cohen’s d. Partial η^2^ was calculated from the Type III F-Statistics. Model fit was summarised using marginal and conditional R^2^, and the intraclass correlation coefficient was calculated to quantify between-participant variability. Statistical significance was set at *p* < .05.

#### 2.4.3. Baseline and longitudinal white matter analyses

To allow readers to explore the white matter findings beyond the static figures, we provide an interactive, browser-based viewer (https://jhaz7639.github.io/ppa_results_viewer/). The viewer shows subsampled (50,000 streamlines), template-space group results; individual participant data are not shared in line with ethics protocol agreements. Imaging cohorts are detailed in Table 1.

##### 2.4.3.1 Baseline analyses

Baseline whole-brain group comparisons of FDC used connectivity-based smoothing and statistical inference via connectivity-based fixel enhancement (CFE), computed from a template tractogram of 2 million streamlines generated via Spherical-deconvolution Informed Filtering of Tractograms (SIFT)(Smith et al., 2013). Default CFE smoothing parameters were used: smoothing = 10 mm full-width at half-maximum, C = 0.5, E = 2, H = 3 (Raffelt et al., 2015).

Four pairwise contrasts were examined: HC versus nfvPPA, HC versus lvPPA, nfvPPA versus lvPPA, lvPPA versus nfvPPA. Statistical significance was assessed using connectivity-based fixel enhancement (CFE) with family-wise error (FWE) correction for multiple comparisons. Effects were considered significant at *p*<.05, FWE-corrected, and are displayed as percentage effects relative to controls (nfvPPA < HC; lvPPA < HC) or to lvPPA (nfvPPA < lvPPA).

##### 2.3.4.2 Longitudinal analyses

Longitudinal analyses were performed to characterise progressive changes in FDC within each PPA syndrome over time. Change over time was estimated with a two-stage summary statistics approach (Genc et al., 2018), as MRtrix3 does not support linear mixed-effects models to date. Time was expressed as years since each participant’s first scan (days/365.25). At each fixel, an OLS line was fitted to each participant’s smoothed FDC values (2-4 time points, 104 scans in total). This slope gave one map of annual change per participant (FDC units per year; lvPPA n =22, nfvPPA n = 19). These slope maps were then analysed with a GLM in fixelcfestats (Tournier et al., 2019), with one indicator per group, and mean-centred follow-up duration as a covariate, so that each group parameter represented that group’s mean annual change. Contrasts tested decline within each group, and faster decline in either group (nfvPPA < lvPPA; lvPPA < nfvPPA). Statistical inference used connectivity-based fixel enhancement (Raffelt et al., 2015), with 5,000 sign-flip permutations. Significance was set at *p*<.05, FWE-corrected.

#### 2.4.4. Associations between speech measures and white matter atrophy

##### 2.4.4.1 Baseline associations with speech measures

To investigate the relationship between speech performance and white matter integrity at baseline, separate whole-brain fixel-wise analyses were performed for each acoustic speech measure (SW word duration, WS word duration, SW PVI, and WS PVI) and FDC. For duration measures, contrasts were negative. For PVI measures, contrasts were positive. Analyses were conducted separately within the nfvPPA and lvPPA groups. Statistical significance was assessed using connectivity-based fixel enhancement with family-wise error correction (*p*<.05, FWE-corrected). Significant fixels were visualised on the study-specific glass brain as *t*-values.

##### 2.4.4.2 Longitudinal associations with speech measures

To examine whether progressive speech decline was associated with longitudinal white matter degeneration, 39 regions of interest (ROIs) were defined from significant baseline speech-white matter associations (Supplementary Table 3). Mean FDC values were extracted from these ROIs for all participants across all available time points. Longitudinal change in mean FDC and in speech measures were quantified for each participant as the symmetrised percent change (SPC)(Reuter et al., 2012). For each participant and measure, an OLS regression was fitted to all available timepoints, with time since baseline (years) as predictor. Time since baseline was calculated as the number of days between scans divided by 365.25. The slope (β, units/year) gave the participant’s absolute annual rate of change. SPC was then calculated as the slope relative to the participant’s mean value across all time points:

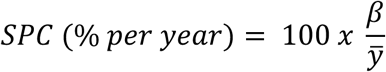

where *y̅* is the participant’s mean value across timepoints. Normalising by the mean rather than the baseline value makes SPC less sensitive to measurement noise at any single timepoint and treats all visits symmetrically. Only participants with at least two timepoints were included (nfvPPA: 19; lvPPA: 22)(Table 1). Associations between speech SPC and WM SPC were tested within each diagnostic group using Spearman’s rank correlations. Statistical significance was set at *p* < .05 following correction for multiple comparisons (FDR-corrected). Given the modest sample size, associations reaching a conservative uncorrected threshold of *p*<.01 were also reported as exploratory findings.

## Results

### 3.1. Participants

Demographic and clinical characteristics are summarised in Table 1. All participants met study inclusion criteria. No group differences were observed in demographic variables (i.e., age, sex, education) or in disease measures (i.e., disease duration or disease severity)(all *p* values >.05). A group difference in proportion of non-native English speakers was observed (*p*=.033). This effect appeared to be driven by the nfvPPA group, however, no post-hoc pairwise comparisons survived FDR correction (nfvPPA vs lvPPA, *p*FDR=.18; nfvPPA vs HC: *p*FDR=.23; lvPPA vs HC: *p*FDR=1.00).

#### Baseline cognitive and language measures

Both patient groups performed worse than controls on global cognition (both *p values*<.001), including ACE subtests of memory, attention, language, and visual spatial measures (all *p* values<.001). Both patient groups performed worse than controls on the semantic (nfvPPA: *p*<.001; lvPPA: *p*=.002), comprehension (nfvPPA: *p*=.005; lvPPA: *p*<.001) and naming tests (both *p* values <.001) of the SYDBAT. LvPPA performed worse than nfvPPA on the ACE memory subtest (*p* =.007) and SYDBAT naming subtest (*p*=.002), whereas nfvPPA performed worse than lvPPA and HC on the SYDBAT repetition subtest (both *p* values <.001).

### 3.2. Trajectories of speech impairment in PPA

#### 3.2.1. Baseline speech performance

Baseline group differences were observed for word duration in SW words [*F* (2, 105) = 12.98, *p*<.001, η^2^ = 0.198] and WS words [*F* (2, 105) = 19.75, *p*<.001, η^2^ = 0.273] (Figure 2). Post hoc analyses revealed that patients with nfvPPA exhibited longer word durations than both lvPPA (SW duration: *p*=.021, Cohen’s d = -.65; WS duration: *p*<.001, Cohen’s d = -1.04) and controls (SW duration: *p*<.001, Cohen’s d = -1.20; WS duration: *p*<.001, Cohen’s d = - 1.43), consistent with greater impairment in speech motor output (Figure 2; Supplementary Table 4). In contrast, no significant group differences were observed for either SW or WS PVI measures at baseline.

**Figure 2.**
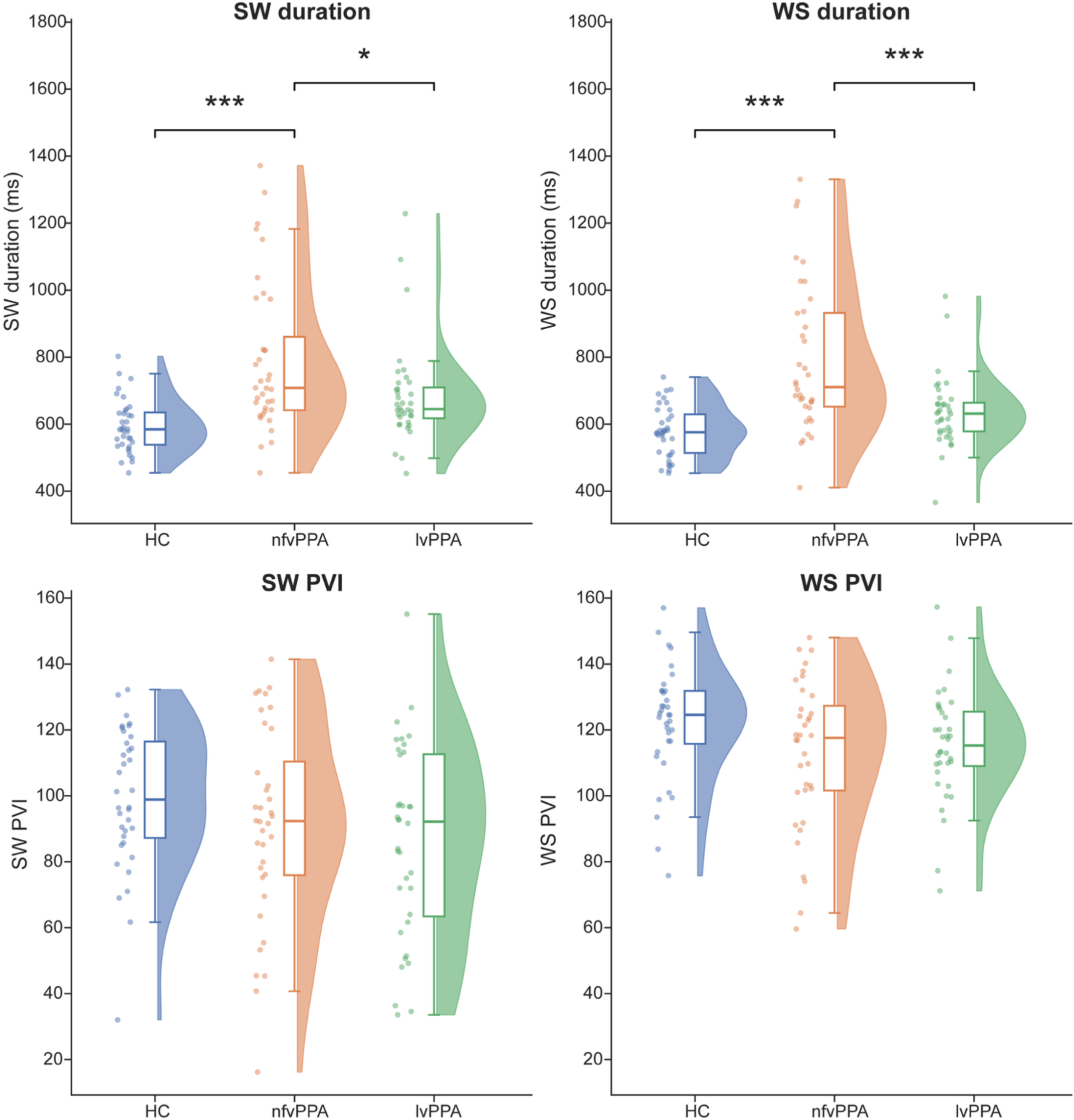
Baseline speech measures in PPA and HC. *Note.* nfvPPA, non-fluent variant primary progressive aphasia; lvPPA, logopenic variant primary progressive aphasia; HC, healthy controls. WD, word duration (msec); PVI; pairwise variability index; SW, strong-weak; WS, weak-strong. \**p*<.05; \*\**p*<.01; \*\*\**p*<.001.

#### 3.2.2. Longitudinal changes in speech measures

Linear mixed-effects models revealed significant diagnosis-by-time interactions for all speech measures, indicating greater deterioration in speech performance in nfvPPA compared with lvPPA over time (Figure 3).

**Figure 3.**
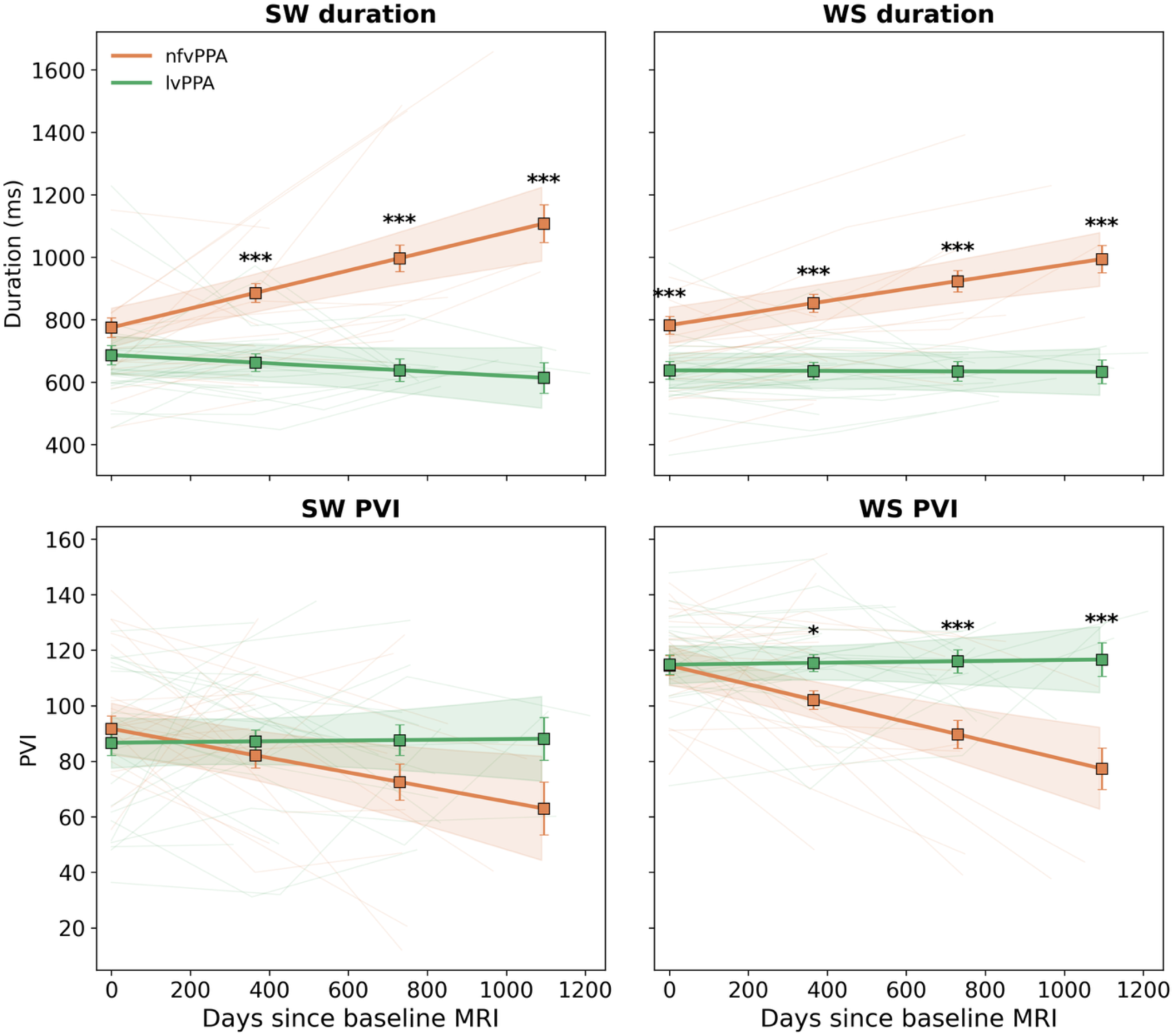
Longitudinal changes in acoustic speech measures in nfvPPA and lvPPA. *Note.* *p<.05, \*\**p*<.01, \*\*\**p*<.001. Post hoc comparisons between nfvPPA and lvPPA at each time point, Sidak-corrected for multiple comparisons. Spaghetti plots show raw data. Estimated marginal means (EMM) lines are plotted with shaded 95%CI. EMM markers are plotted from discrete bins (0, 365, 730, 1095) used in the statistical model ± 1 SEM. Word duration shown in milliseconds (ms). Abbreviations: nfvPPA, non-fluent primary progressive aphasia; lvPPA, logopenic primary progressive aphasia; PVI, pairwise variability index; SW, strong weak; WS, weak strong.

##### Word duration

For SW duration, the diagnosis x time interaction was significant, *F*(1, 82.4) = 23.71, *p*<.001, partial η^2^ = .22, b(SE) = 135.44 (27.82) per year. Comparison of slopes revealed that SW duration increased in nfvPPA by 111.1 ms per year (95% CI [68.46, 153.64], *p*<.001) but did not significantly change in lvPPA (-24.39 ms per year, 95%CI [-59.72, 10.94], *p*=.17). A similar pattern emerged for WS duration, with a significant diagnosis x time interaction also present, *F*(1, 70.76) = 17.34, *p*<.001, partial η^2^ = 0.20, b(SE) = 72.24 (17.35) per year. Comparison of slopes revealed that WS duration increased in nfvPPA by 70.6 ms per year (95%CI [43.89, 97.34], *p*<.001) but remained stable in lvPPA (-1.63 ms per year, 95%CI [-23.59, 20.34], *p*=0.88).

##### Pairwise variability indices

For WS PVI, the diagnosis x time interaction was significant, *F*(1, 98.85) = 12.56, *p*<0.001, partial η^2^ = .11, b(SE) = -13.02(3.67) per year. Comparison of slopes showed that WS PVI declined in nfvPPA (12.41 per year, 95%CI [-18.0, -6.91], *p* <.001), but not in lvPPA (0.61 per year, 95% CI [-4.06, 5.29], *p*=.80). Finally, the SW PVI interaction was also significant, *F*(1, 86.43) = 4.85, *p*=.03, partial η^2^ = 0.05, b(SE) = -10.07(4.57) per year. Comparison of slopes showed that SW PVI declined in nfvPPA (-9.58 per year, 95%CI [-16.57, -2.60], *p*=.008), but not in lvPPA (-0.48 per year, 95% CI [-5.33, 6.30], *p*=.87). Group differences at individual time points, however, did not reach significance (all *p values* >.16), indicating diverging trajectories without a detectable group difference at a given time point (0, 365, 730, or 1095).

Full model parameters are reported in Supplementary Table 5-6.

### 3.3 White matter profiles at baseline and overtime

Distinct patterns of white matter degeneration were present between PPA syndromes. Here, nfvPPA predominantly affected frontal speech-motor pathways (Figure 4A), whereas lvPPA predominantly affected temporoparietal language networks (Figure 4B).

**Figure 4.**
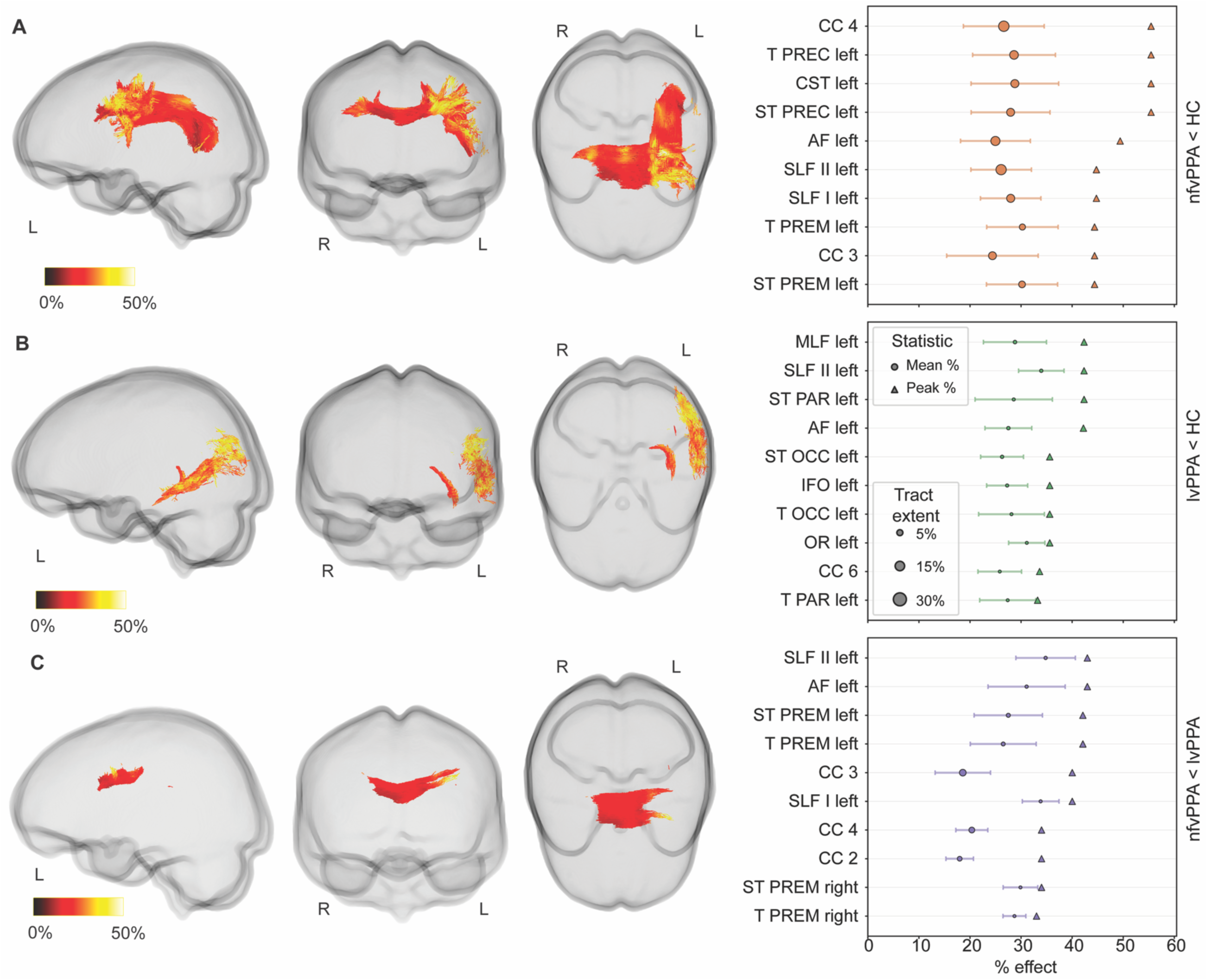
Baseline white matter changes in nfvPPA and lvPPA. *Note.* Whole-brain fixel-based analyses identified significant fibre density and cross-section (FDC) reductions (FWE-corrected *p* < .05) at baseline: A) nfvPPA < HC; B) lvPPA < HC; C) nfvPPA < lvPPA. Streamline colours represent percentage reductions in FDC. TractSeg was used for anatomical labelling, plotted via forest plots. Tracts are order by largest peak difference (%), see Supplementary Figure 1 for all tracts. Peak % (triangle) represents the peak difference based on group comparison. Mean % (circle) represents the mean difference compared based on group comparison within the tract space, error bars represent ±1SD. Circles are weighted by tract extent %, which was calculated as the proportion of significant fixels within a tract space from the whole-brain analysis. Tract extent legend gives a visual cue for interpreting result magnitude. Abbreviations: nfvPPA, non-fluent primary progressive aphasia; lvPPA, logopenic primary progressive aphasia; L = left; R = right. Tracts (alphabetical order): AF = arcuate fasciculus; CC2 = corpus callosum (genu); CC3 = corpus callosum (rostral body, premotor); CC4 = corpus callosum (anterior midbody, primary motor); CC6 = corpus callosum (isthmus); CST = corticospinal tract; IFO = inferior occipito-frontal fasciculus; MLF = middle longitudinal fasciculus; OR = optic radiation; MLF = middle longitudinal fasciculus; OR = optic radiation; SLF I = superior longitudinal fasciculus I; SLF II = superior longitudinal fasciculus II; ST OCC = striato-occipital; ST PAR = striato-parietal; ST PREC = striato-precentral; ST PREM = striato-premotor; T OCC = thalamo-occipital; T PAR = thalamo-parietal; T PREC = thalamo-precentral; T PREM = thalamo-premotor.

#### 3.3.1 Baseline white matter profiles in nfvPPA and lvPPA

Compared with HC, nfvPPA showed extensive FDC reductions in frontal and motor-related pathways (Figure 4A; Supplementary Table 7). The largest FDC reductions were observed in the anterior midbody of the corpus callosum and left superior longitudinal fasciculus II. These were followed by the left arcuate fasciculus, superior longitudinal fasciculus III and the thalamo-precentral pathway. Smaller reductions were found in superior longitudinal fasciculus I, the corticospinal tract, the striato-precentral and striato-premotor pathways, and the rostral midbody of the corpus callosum.

In lvPPA, FDC reductions were confined to the left hemisphere and centred on temporoparietal and temporo-occipital pathways (Figure 4B; Supplementary Table 8). The largest extents were in the middle longitudinal fasciculus, arcuate fasciculus, and superior longitudinal fasciculus II. Small reductions were found in ventral association tracts, namely the inferior fronto-occipital fasciculus and inferior longitudinal fasciculus. Significant results were also found in posterior projection pathways (striato-occipital, striato-parietal, thalamo-occipital and thalamo-parietal) and the optic radiation.

Between groups, only nfvPPA showed reduced FDC compared to lvPPA (Figure 4C, Supplementary Table 9). Specifically, reduced FDC was observed in the corpus callosum (genu, rostral body, anterior midbody and posterior midbody), and left lateralised tracts including the striato-premotor, thalamo-premotor, cortico-spinal, striato-precental, thalamo-precentral, and superior longitudinal fasciculus II. No significant differences were observed where lvPPA showed reduced FDC compared to nfvPPA.

#### 3.3.2 Longitudinal progression of white matter degeneration

Both syndromes demonstrated widespread white matter degeneration over time (Figure 5).

**Figure 5.**
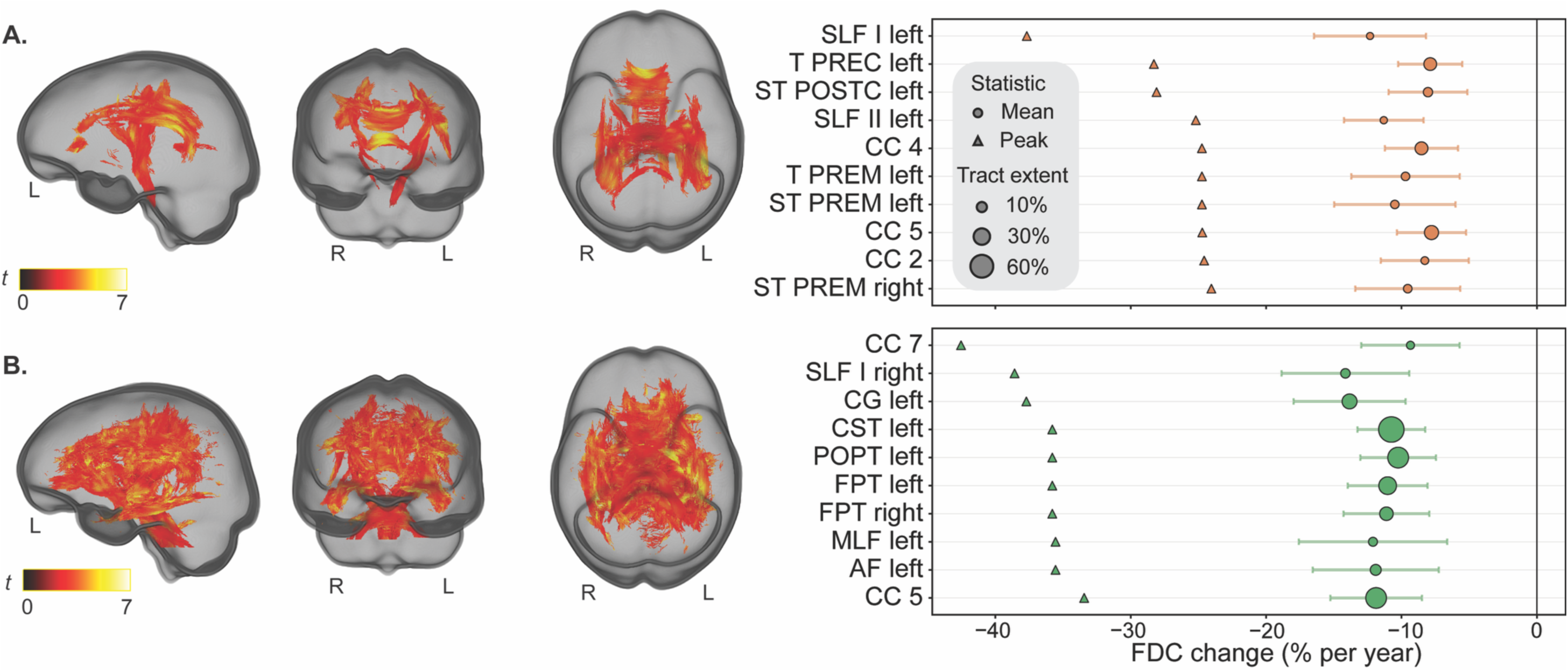
Longitudinal progression of white matter atrophy in nvPPA and lvPPA. *Note.* Significant decrease in FDC over time in A) nfvPPA; and B) lvPPA. All significant maps are reported at FWE-corrected *p* < 0.05. Streamline colours represent percentage reductions in FDC over time based on individual slopes. Colour bars show t-values. TractSeg was used for anatomical labelling (Wasserthal et al., 2018). Forrest plots show top regions impacted in each group, weighted by the peak decline. Full brain forest plots shown in Supplementary Figure 2. Peak (triangle) represents the peak decline rate (%). Mean % (circle) represents the mean FDC change within the tract space, error bars represent ±1SD. Circles are weighted by tract extent %, which was calculated as the proportion of significant fixels within a tract space from the whole-brain analysis. Tract extent legend gives a visual cue for interpreting result magnitude. Abbreviations: nfvPPA = nonfluent-variant PPA; lvPPA: logopenic-variant PPA; FDC = Fibre Density Cross-section; L = left; R = right. Tracts (alphabetical order): AF = arcuate fasciculus; CC2 = corpus callosum (genu); CC4 = corpus callosum (anterior midbody, primary motor); CC5 = corpus callosum (posterior midbody, primary somatosensory); CC7 = corpus callosum (splenium); CG = cingulum; CST = corticospinal tract; FPT = fronto-pontine tract; MLF = middle longitudinal fasciculus; POPT = parieto-occipital pontine tract; SLF I = superior longitudinal fasciculus I; SLF II = superior longitudinal fasciculus II; ST POSTC = striato-postcentral; ST PREM = striato-premotor; T PREC = thalamo-precentral; T PREM = thalamo-premotor.

In nfvPPA, the pattern of decline was circumscribed and mainly centred on association, commissural, and subcortical-cortical tracts bilaterally (Figure 5A, Supplementary Figure 2). Peak rates of decline were concentrated in the left dorsal frontal pathways including the left superior longitudinal fasciculus (I/II) and corpus callosum (genu, anterior, and posterior midbody). Peak rates of decline were also observed in thalamo-cortical pathways, including the left thalamo-precentral and thalamo-premotor pathways, and the striato-cortical pathways, including the bilateral striato-premotor and left striato-postcentral pathways. Ventral association, limbic, and cerebellar tracts were largely spared.

In lvPPA, the pattern of decline was extensive and diffuse, involving association, commissural, limbic, projection, and subcortical and cerebellar tracts (Figure 5B, Supplementary Figure 2). Peak rates of decline were observed in posterior and medial pathways, including the left arcuate fasciculus, left middle longitudinal fasciculus, bilateral superior longitudinal fasciculi (I), as well as the posterior corpus callosum (splenium, posterior midbody) and left cingulum. Peak rates of decline were also observed in projection pathways, including the bilateral fronto-pontine, left parieto-occipito-pontine, and left cortico-spinal tracts.

No significant group x time interactions were observed in either direction (FWE *p* values > .05, whole brain).

### 3.4. White matter networks underpinning speech impairment in PPA

#### 3.4.1. Baseline associations between speech measures and white matter integrity

Baseline articulation rate (WD) and speech rhythm (PVI) metrics were associated with white matter degeneration in frontal-subcortical motor pathways in nfvPPA only (Figure 6).

**Figure 6.**
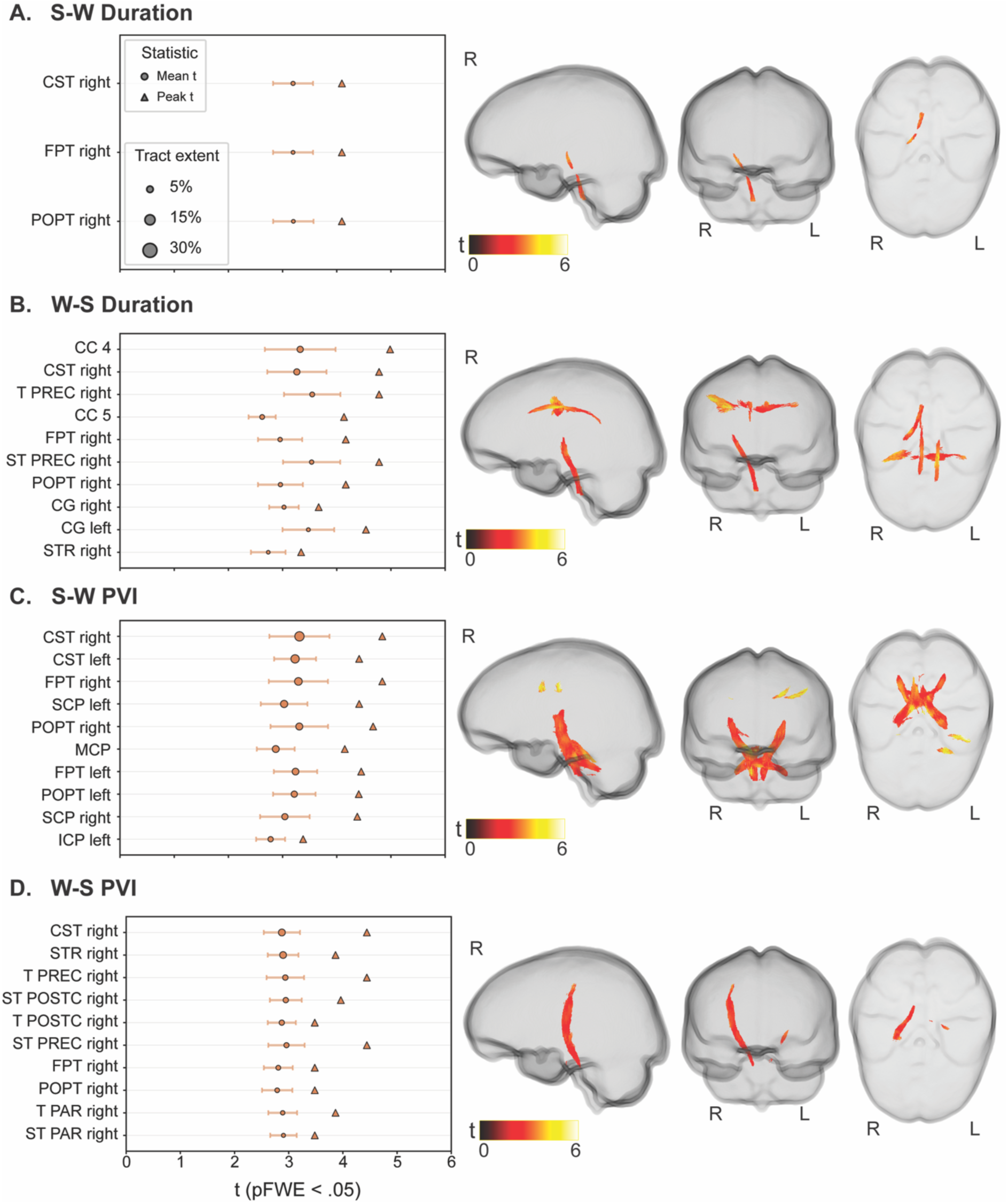
Whole-brain reduced FDC associated with speech measures at baseline in nfvPPA only. *Note.* White matter tracts were cropped from the template tractogram to include streamline points that correspond to fixels with a significant (*p* < 0.05 FWE) decline associated with A) increased SW duration (ms), B) increased WS duration (ms), C) decreased SW PVI, and D) decreased WS PVI. Streamlines are coloured by significant t-values.

For articulation metrics, greater SW duration was associated with reduced FDC in the right corticospinal, frontopontine, and parietal-occipital pathways (Figure 6A). Whereas greater WS duration was associated with reduced FDC in the corpus callosum (anterior midbody, posterior midbody), bilateral cingulum, and right lateralised corticospinal, thalamic-precentral, striato-precentral, superior thalamic radiation, and parietal-occipital pontine pathways (Figure 6B).

For speech rhythm metrics, lower SW PVI was associated with reduced FDC in bilateral corticospinal, fronto-pontine, parietal-occipital peduncle, and left superior cerebellar peduncle, inferior cerebellar peduncle and Middle cerebellar peduncle (Figure 6C). Whereas lower WS PVI was associated with reduced FDC in the right lateralised tracts including the right corticospinal, superior thalamic radiation, thalamic-associated (precentral, postcentral, parietal) and striato-associated precentral, postcentral, parietal) and parieto-occipital pathways (Figure 6D).

No significant associations between speech metrics were observed in lvPPA.

#### 3.4.2. Associations between speech decline and white matter degeneration over time

Progressive deterioration in speech timing was associated with degeneration of specific white matter pathways in nfvPPA only (Figure 7).

**Figure 7.**
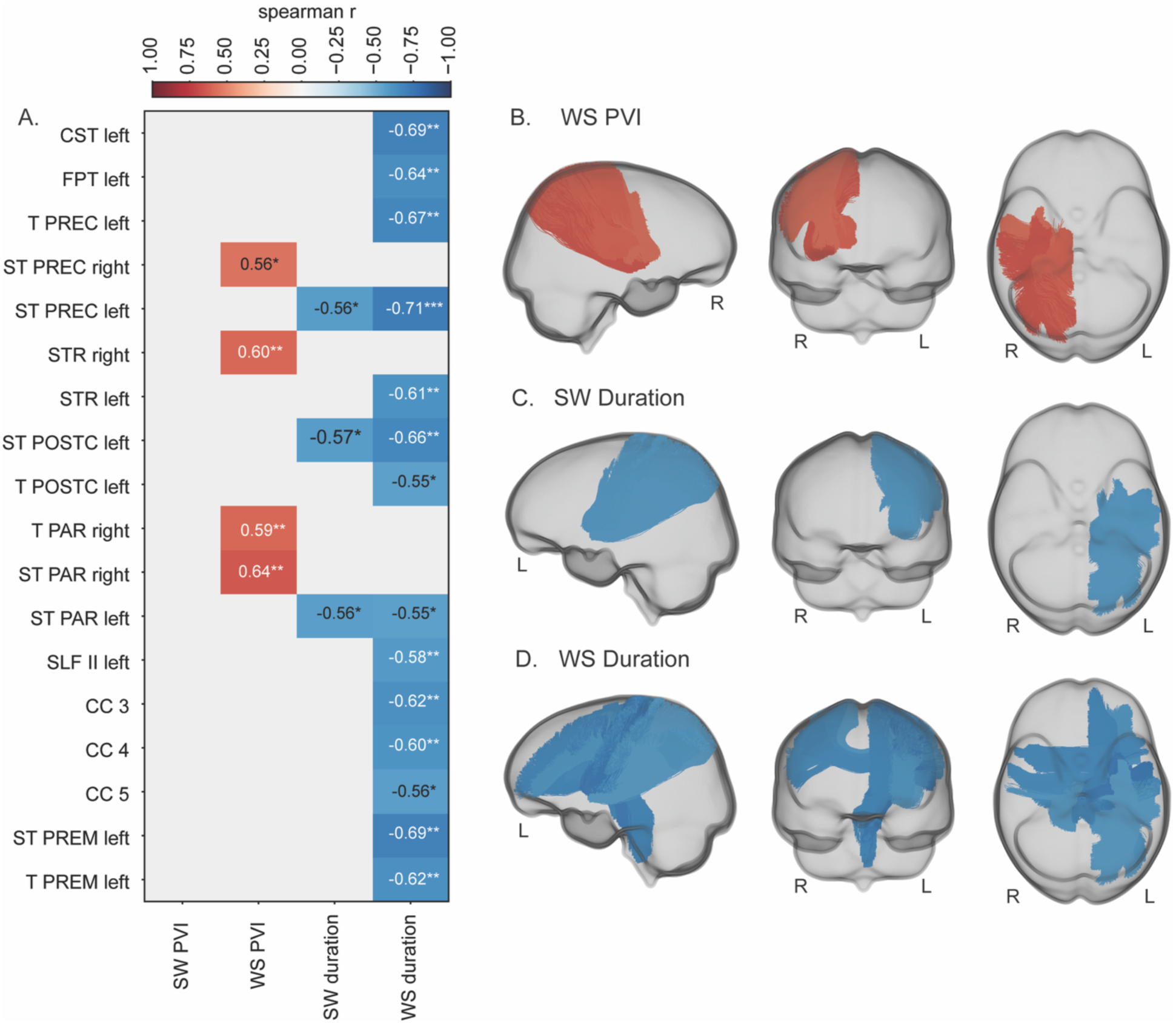
Associations between longitudinal change (SPC%) for each speech measure (WS PVI, SW PVI, SW duration; WS duration;) and selected WM tracts (mean FDC). A) Heat map shows correlations where spearman r > 0.55. B) C) D) *p < .05; ** p < .01; ***p<.001.

Increases in WS duration over time were associated with greater decline in left-lateralised tracts, including the striato-precentral, striato-premotor, and corticospinal pathways (all *p*FDR values = .05, all *p* values <.001 uncorrected). Significant associations were also observed between increased WS-duration and greater decline in the thalamic-precentral, striato-postcentral, fronto-pontine, thalamic premotor, corpus callosum (rostral), superior thalamic radiation, corpus callosum (anterior midbody), and superior longitudinal fasciculus II (all *p* values <.01 uncorrected). Decreases in WS PVI over time were associated with greater decline in right-lateralised tracts, including the striato-parietal, thalamic-parietal, and superior thalamic radiation.

For SW duration and SW PVI, no associations survived correction for multiple comparisons or *p*<.01 uncorrected threshold. No significant associations were observed in lvPPA (all p values > .05 uncorrected)(Supplementary Figure 7).

## Discussion

This study applied FBA methods and identified novel fibre-specific white matter degeneration in nfvPPA and lvPPA and the relationship between white matter degeneration and acoustic measures of speech production over time. From this study, four main findings emerged. Supporting our first hypothesis, nfvPPA showed progressive slowing of articulation and loss of syllabic stress contrast over time, whereas speech timing remained stable in lvPPA, in line with previous work (Ballard et al., 2014; Landin-Romero et al., 2021). Second, each syndrome showed distinct white matter signatures at baseline. In nfvPPA, regions including the callosal and left fronto-subcortical speech-motor pathways were preferentially targeted. In lvPPA, mild involvement of left temporoparietal and temporo-occipital language pathways were observed. Third, white matter degeneration in nfvPPA progressed within frontal and fronto-subcortical pathways implicated in speech motor control, while the spatial pattern in lvPPA was more widespread, extending bilaterally into posterior, medial, subcortical, and frontal pathways. Finally, our third hypothesis was supported in nfvPPA. Here, we found that speech measures at baseline were associated with the integrity of corticospinal, cortico-pontine, cerebellar and thalamo- and striato-cortical projection pathways. Overtime, progressive decline in WS speech timing tracked left-lateralised degeneration of these pathways over time. Whereas, worsening of WS PVI metrics were associated with degeneration of right-lateralised striato- and thalamo-cortical tracts. No such associations were found in lvPPA. In the following paragraphs, we interpret our findings in line with the network degeneration hypothesis, highlighting the relevance to disease staging models of primary progressive aphasia and utility in clinical applications.

### Progressive speech deterioration in nfvPPA

Our findings extend previous work (Landin-Romero et al., 2021) by showing that speech timing measures deteriorates selectively in nfvPPA and are useful in differential diagnosis from lvPPA (Antonicelli et al., 2026; Vonk et al., 2026). In nfvPPA, word duration increased by approximately 111 ms (SW) and 71 ms (WS) per year and PVI declined for both stress patterns, whereas both measures remained stable in lvPPA. Slowed articulation and equalised syllable durations are core features of AOS (Ballard et al., 2000; Duffy, 2012; Duffy et al., 2017; Josephs et al., 2012). In contrast, speech difficulties in lvPPA reflect lexical access and phonological deficits rather than impaired motor planning (Gorno-Tempini et al., 2011, Leyton et al., 2012, Josephs et al., 2014). Notably, word duration differentiated nfvPPA at baseline whereas PVI did not. Report of differentiation between nfvPPA and lvPPA at baseline for the PVI measure has been inconsistent (Ballard et al., 2014; Landin-Romero et al., 2021), possibly reflecting sample heterogeneity. nfvPPA can be diagnosed on the basis of agrammatism, AOS, or both (Gorno-Tempini et al., 2011), with AOS emerging over time in some patients (Tetzloff et al., 2018). PVI may therefore be more informative as an index of progression than as a diagnostic marker at first presentation, with word duration serving as a more global marker that may reflect disruption at multiple stages of speech production (Ash et al., 2019; Cordella et al., 2019). Clinically, both measures were derived from a brief repetition subtest of a standard language battery (Savage et al., 2013), providing sensitive markers of motor speech progression without additional assessment burden that could be used in endpoints in future clinical trials.

### Disease specific profiles of network degeneration

At baseline, the two syndromes showed distinct profiles of white matter generation, which largely mirror cortical signatures reported in each variant (Landin-Romero et al., 2024; Leyton et al., 2019). Here, nfvPPA showed reductions in the callosal midbody, left dorsal association pathways and thalamo- and striato-cortical projections to precentral and premotor cortex, whereas lvPPA showed milder left temporoparietal and temporo-occipital involvement at baseline. These findings extend on previous studies using DTI techniques (Agosta et al., 2013; Agosta et al., 2012; Galantucci et al., 2011; Lam et al., 2014; Mandelli et al., 2014), by attributing changes to specific fibre populations, including in crossing fibre regions where the corticospinal tract, corpus callosum, and superior longitudinal fasciculus intersect. Direct comparisons between groups showed reduced integrity in callosal and fronto-cortical motor pathways in nfvPPA compared to lvPPA, consistent with selective involvement of frontal speech pathways in nfvPPA (Mandelli et al., 2014).

### FBA as a biomarker for disease progression

The syndrome-specific peaks of white matter progression are consistent with the network degeneration hypothesis, which proposes that pathology may propagate along structurally connected networks (Raj et al., 2012; Seeley et al., 2009; Vogel et al., 2023; Vogel et al., 2020; Warren et al., 2013; Zhou et al., 2012). Our findings also highlight PPA as a lesion model for studying patterns of network-based neurodegeneration (Landin-Romero & Piguet, 2017). In nfvPPA, white matter decline was largely confined to the dorsal fronto-subcortical sensorimotor network that extended bilaterally through the anterior corpus callosum, while ventral, limbic, and cerebellar pathways were relatively spared. These findings are consistent with previously described cortical involvement of interconnected frontal, subcortical and contralateral regions (Landin-Romero et al., 2024; Landin-Romero et al., 2021). The progressive callosal degeneration may reflect involvement of interhemispheric pathways and is compatible with the tau pathology underlying many nfvPPA cases (Mesulam et al., 2008; Spinelli et al., 2017). In lvPPA, progression was more spatially widespread than previously reported (Singh et al., 2023), extending into bilateral posterior, limbic, and frontal pathways, in line with previous cortical thickness analyses (Landin-Romero et al., 2021; Preiß et al., 2019) and consistent with Alzheimer’s disease pathology (Bergeron et al., 2018). Although no significant group × time interaction was observed, these within-syndrome patterns remain informative. Importantly, in lvPPA, this progression occurred without change in speech timing. This finding indicates that the acoustic markers specifically index speech motor network degeneration, rather than global disease progression. Given the distinct pathology and trajectories of these syndromes, trials of emerging tau- and amyloid-targeted therapies will require sensitive, syndrome-specific outcome measures (Ahmadi et al., 2024). Acoustic measures from a brief repetition task, together with fibre-specific speech motor tract metrics from a clinically feasible single-shell acquisition, may provide complementary clinical and imaging endpoints for nfvPPA (Ahmadi et al., 2024; Antonicelli et al., 2026; Vonk et al., 2026). Future work in larger samples should estimate the sample sizes needed to detect treatment effects and test whether multi-shell diffusion further improves sensitivity.

### Network degeneration of motor speech pathways

Speech measures were associated with white matter integrity in nfvPPA only. These associations converged at baseline on projection and cerebellar pathways (i.e., corticospinal tract, fronto-pontine and parieto-occipito-pontine tracts, cerebellar peduncles, and thalamo- and striato-cortical projections) rather than on the dorsal association tracts. These pathways support the sequencing, initiation, and timing of speech motor programmes (Ackermann & Ziegler, 2010; Guenther, 2016; Guenther et al., 2006). Additionally, the association observed between the SW PVI and cerebellar peduncles may be explained by the cerebellar involvement reported in the temporal organisation of syllables (Ackermann & Ziegler, 2010). Longitudinally, increased WS duration reflecting slowed articulation rate was associated with progressive decline in left striato-precentral, striato-premotor, and corticospinal pathways. This finding suggests that degeneration of these pathways tracks motor speech decline within individuals. Further, associations were more consistent for WS stimuli, likely because this less frequent stress pattern in English (Cutler & Carter, 1987) places greater demands on motor planning.

Unexpectedly, several associations were right lateralised in nfvPPA when considering WS PVI. Left-hemisphere pathways may have been substantially degenerated at baseline, restricting variability and the power to detect associations over time. Alternatively, given the bilateral organisation of speech motor control, including right-hemisphere contributions to feedback-based control and prosody (Kearney & Guenther, 2019; Maas et al., 2015; New et al., 2015), associations between right-hemisphere integrity and articulation rate measures may reflect disease progression and emergence of a broad motor speech presentation in nfvPPA and may reflect contralateral extension of atrophy (Landin-Romero et al., 2024). These findings, however, should be interpreted with caution as although they are reported at a conservative threshold, they did not survive multiple comparison corrections. The absence of associations in lvPPA likely reflects limited variance in speech timing, reinforcing the specificity of these measures for motor speech impairment in nfvPPA.

### Limitations

Several limitations of this study warrant consideration. First, the study was limited by a moderate sample size in each group. We mitigated this limitation using linear mixed-effects models (Fitzmaurice et al., 2011) and calculated slopes for longitudinal imaging data (Genc et al., 2018) to make use of all available data and account for unequal numbers of observations. We also used a ROI approach for longitudinal associations between speech metrics and white matter tracts affected at baseline and known to be involved in speech production. We reported both FDR-corrected and a conversative threshold for these results, however, larger samples are needed to confirm our findings and explore advanced modelling approaches. Next, we used TractSeg to anatomically locate the significant findings in our study. Whilst TractSeg is widely used (Mito et al., 2018; Wasserthal et al., 2018), overlapping tract boundaries can occur in regions with crossing fibres. We mitigated this finding by visually checking the automated TractSeg output before further analyses; however, reported locations should be considered approximate. The study was motivated by previous work using PVI and duration; however, other speech metrics have also shown promise in differentiating PPAs, particularly with automated analysis of longer speech recordings (Antonicelli et al., 2026; García et al., 2022; Vonk et al., 2026). Finally, pathological confirmation was unavailable in the current study, so the direct relationship between the white matter patterns observed and the underlying proteinopathy remains to be established in future work.

### Conclusions

In summary, nfvPPA was characterised by progressive slowing of articulation and loss of stress contrast in polysyllabic words that was not observed in lvPPA. This motor speech decline was associated with fibre-specific degeneration of corticospinal, cortico-ponto-cerebellar and thalamo- and striato-cortical pathways. By resolving white matter degeneration at the level of individual fibre populations, FBA revealed distinct syndrome-specific signatures at baseline and divergent within-syndrome trajectories over time. Together, acoustic speech measures and fixel-based metrics of speech-motor pathways represent promising, clinically feasible markers for tracking disease progression in nfvPPA. This work advances the development of diffusion MRI biomarkers for disease monitoring and therapeutic trials in PPA and may be applied to other neurodegenerative diseases.

## Data Availability

All data produced in the present study are available upon reasonable request to the authors.

https://github.com/jhaz7639/WM_AOS_PPA

https://jhaz7639.github.io/ppa_results_viewer/

## Acknowledgements

The authors are grateful to the people living with primary progressive aphasia and their families for their continued support and contribution to our research. The authors acknowledge the support of Sydney Imaging, a Core Research Facility of the University of Sydney, for providing imaging facilities and technical expertise that contributed to this research. The authors also acknowledge the Sydney Informatics Hub, a Core Research Facility of the University of Sydney, for providing research computing infrastructure, technical support, and data analysis expertise. The authors acknowledge Dr Arkiev D’Souza for pipeline development.

## Author Contributions

**Jessica L Hazelton**:, Data Curation, Formal Analysis, Software, Visualisation, Writing – original draft, Writing - Reviewing and editing. **Ting-Chih Chuang**: Conceptualisation, Data curation, Formal analysis, Investigation, Writing – Original draft. **Sophie Matis**: Data curation, Formal analysis, Software, Writing – Reviewing and editing. **Halle Quang**: Data curation, Formal analysis, Writing – Reviewing and editing. **Penelope Monroe:** Data curation, Investigation. **Olivier Piguet**: Funding acquisition, Writing – Reviewing and editing. **Kirrie Ballard**: Conceptualisation, Formal analysis, Supervision, Writing – reviewing and editing. **Ramon Landin Romero:** Conceptualisation, Writing – Reviewing and editing, Supervision, Project administration, Funding acquisition.

## Declaration of AI use

Several icons used in Figure 1 were generated via Biorender’s AI generation tool (biorender.com. accessed November 2026) and were reviewed and edited by the authors for scientific accuracy. Code for analysis and figure creation (R, python) was developed with the assistance of Claude (Opus 5.5; Anthropic). All code was reviewed and run by the authors and is available here: https://github.com/jhaz7639/WM_AOS_PPA. AI was used for small editorial edits and grammar checking.

## Supplementary Materials

### Imaging methods

#### Baseline template creation sample characteristics

**Supplementary Table 1.**
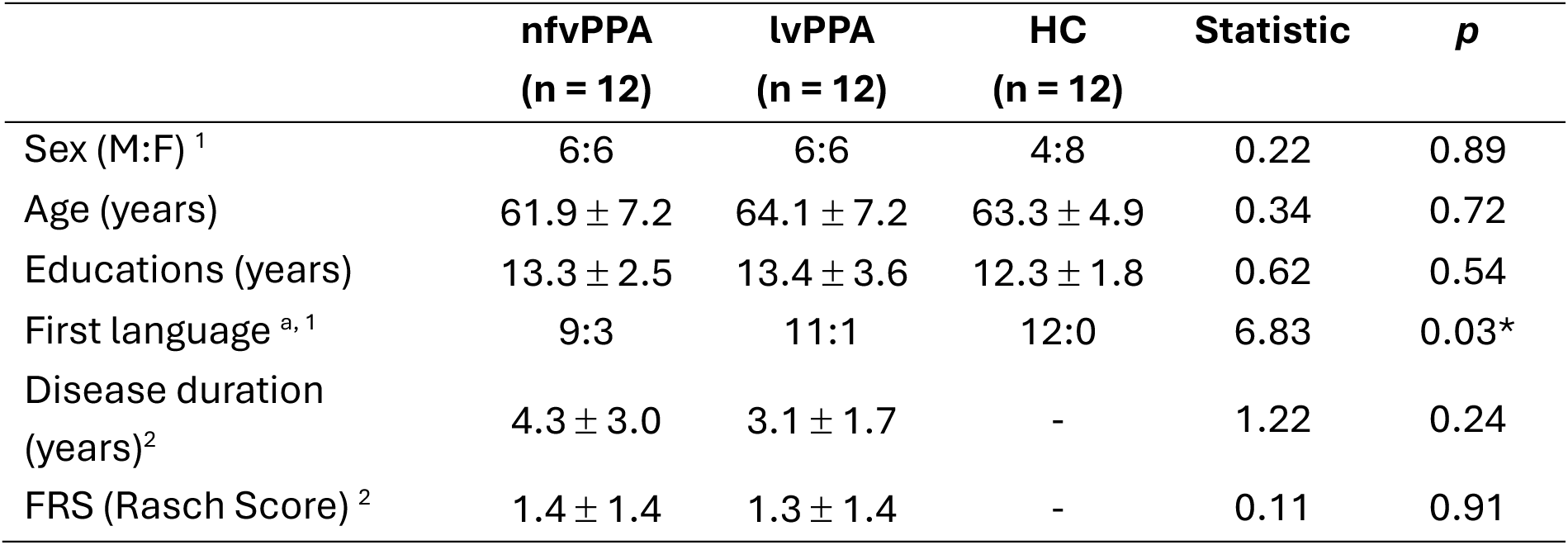
Demographic characteristics of participants included in baseline FBA template.

#### Longitudinal template creation sample characteristics

**Supplementary Table 2.**
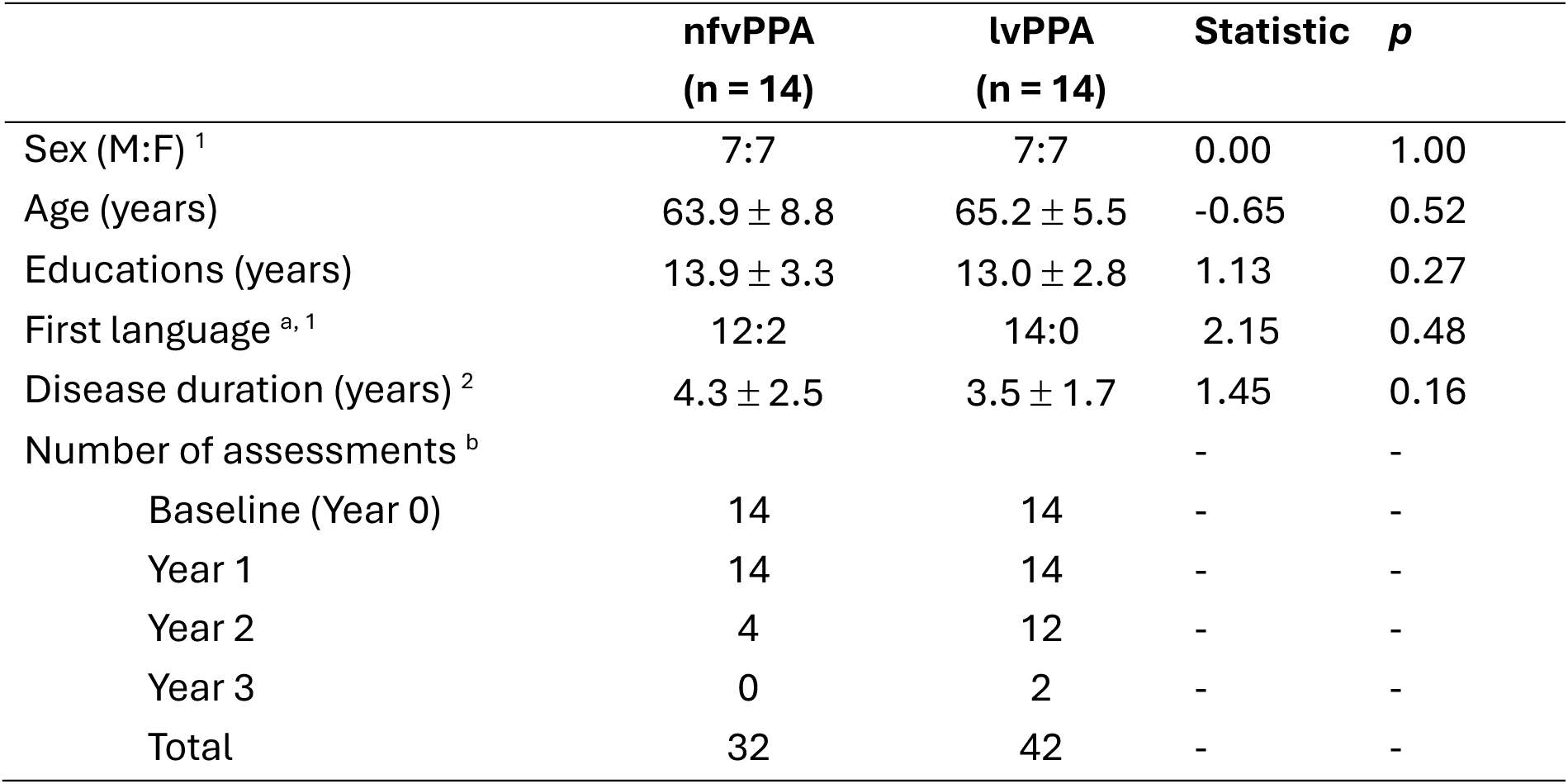
Baseline demographics of participants included in the longitudinal FBA template.

#### White matter ROI for longitudinal analyses

**Supplementary Table 3.**
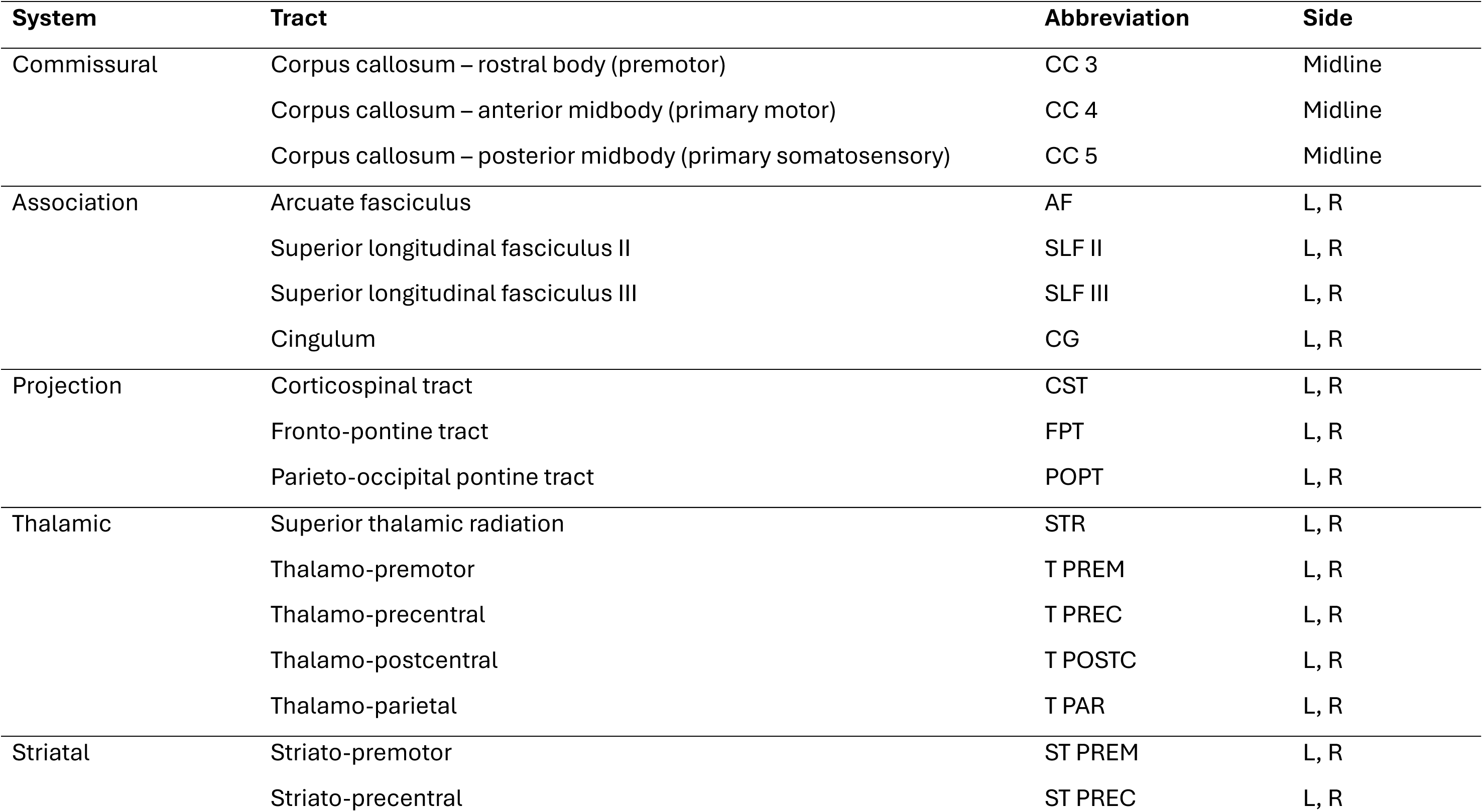
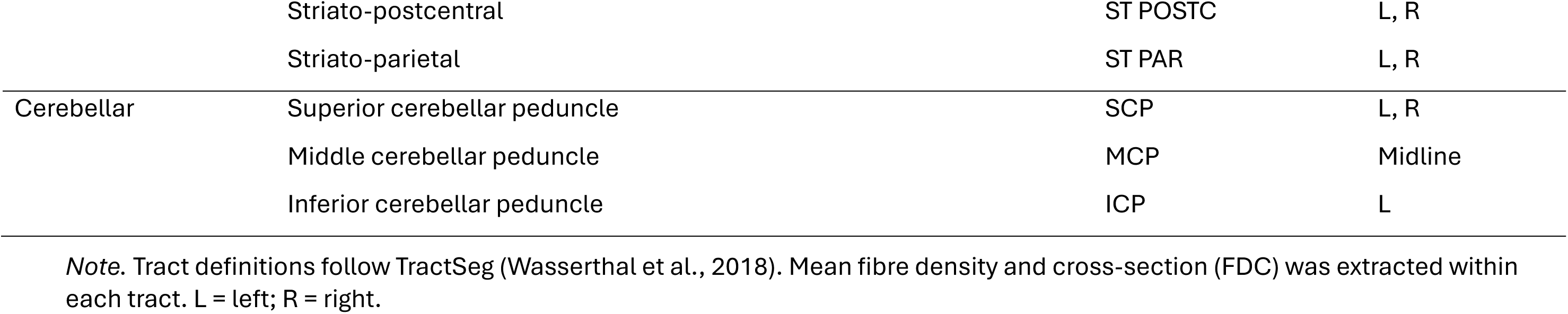
White matter tracts included in the longitudinal ROI analysis.

## Supplementary Results

### Behavioural results

**Supplementary Table 4.**
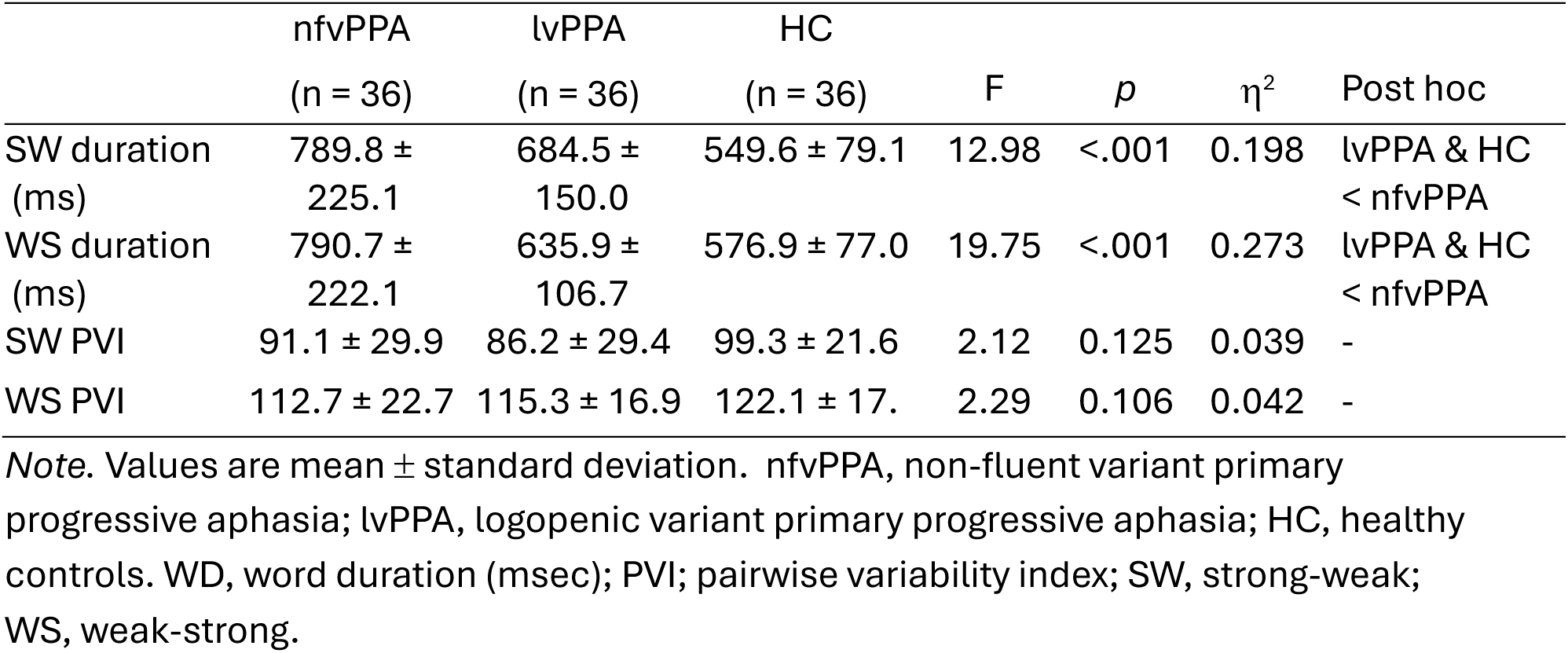
Group differences in word duration and PVI at baseline.

**Supplementary Table 5.**
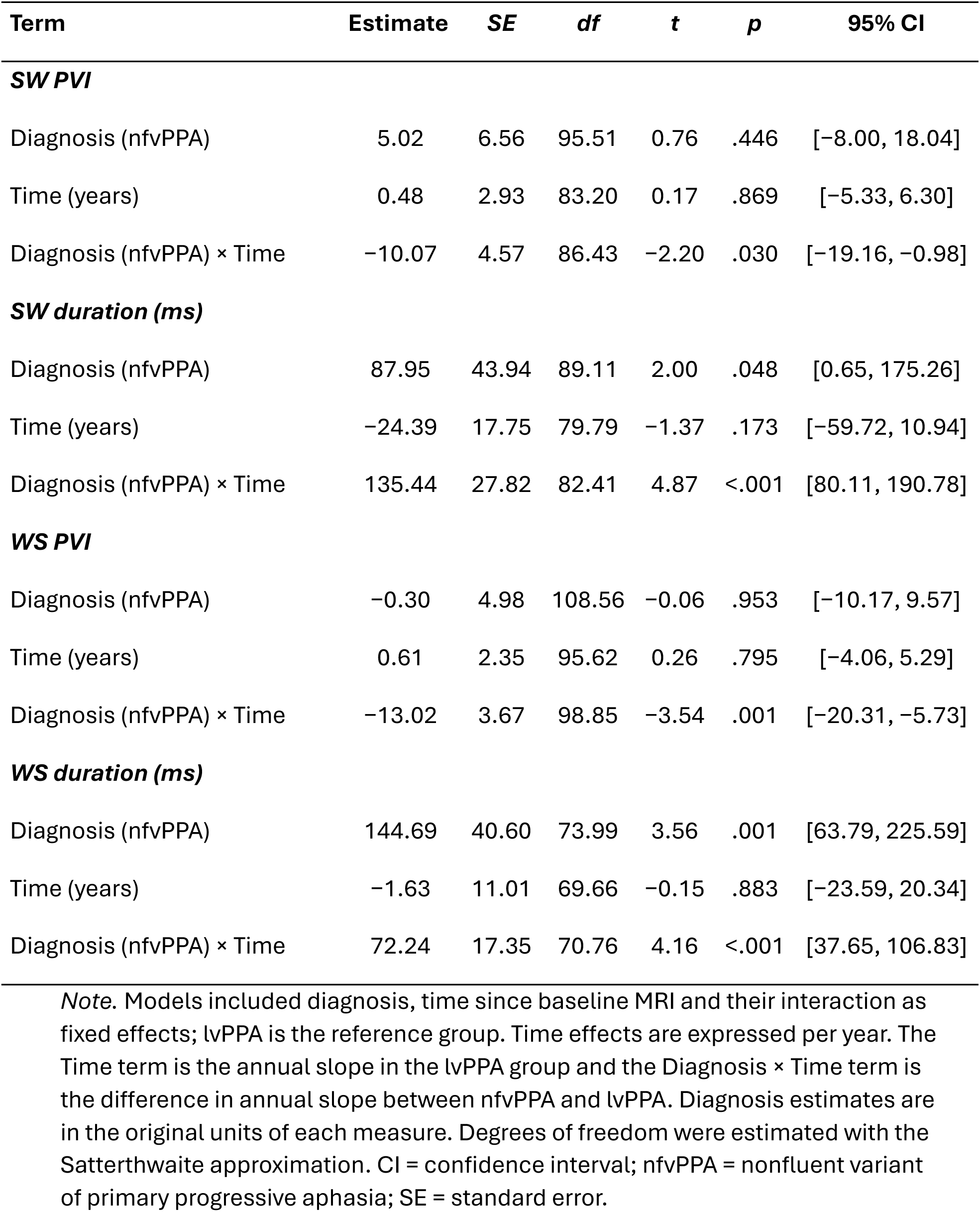
Fixed effects from linear mixed-effects models of each speech measure over time.

**Supplementary Table 6.**
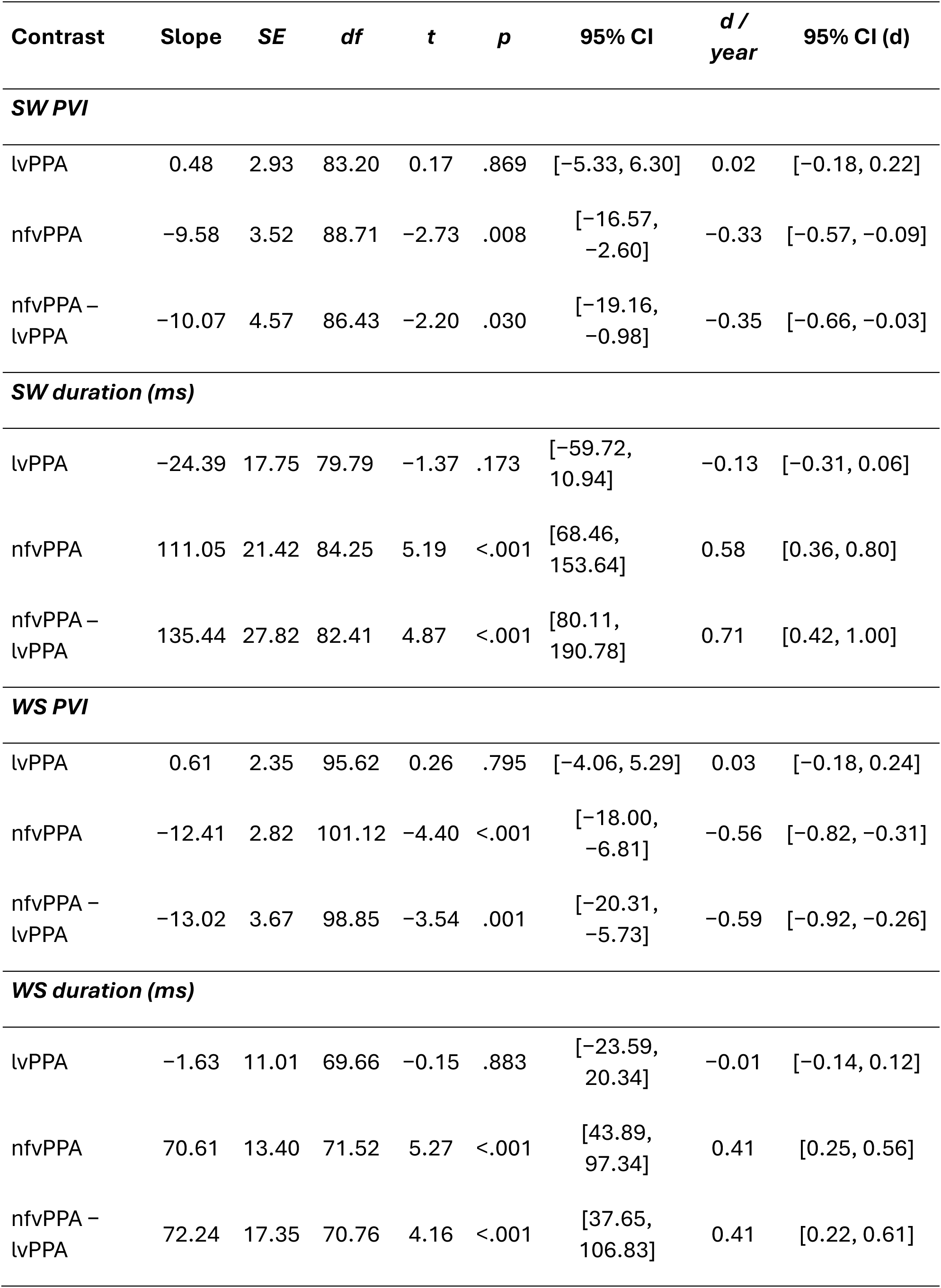
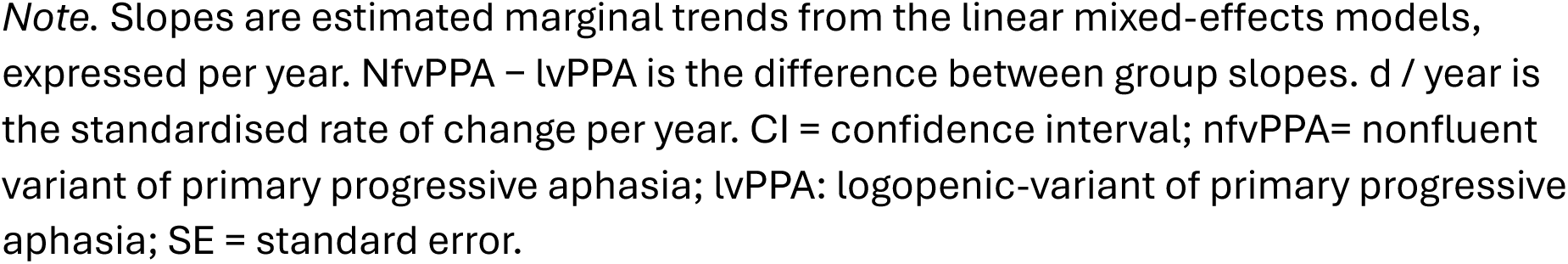
Estimated annual rate of change in each speech measure by group, and the between-group difference in slopes.

### Neuroimaging supplementary results

#### Baseline FDC results across all tracts

**Supplementary Table 7.**
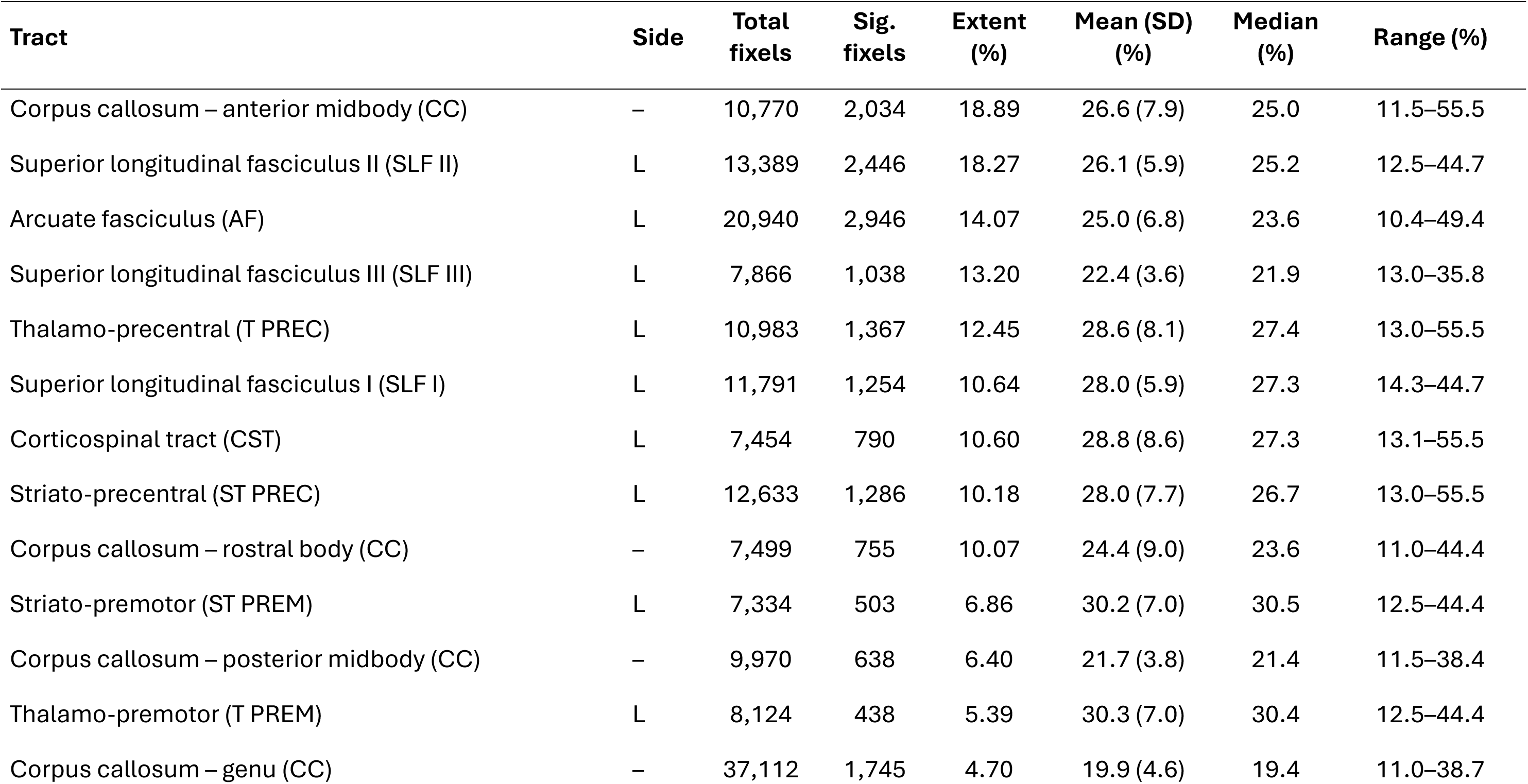
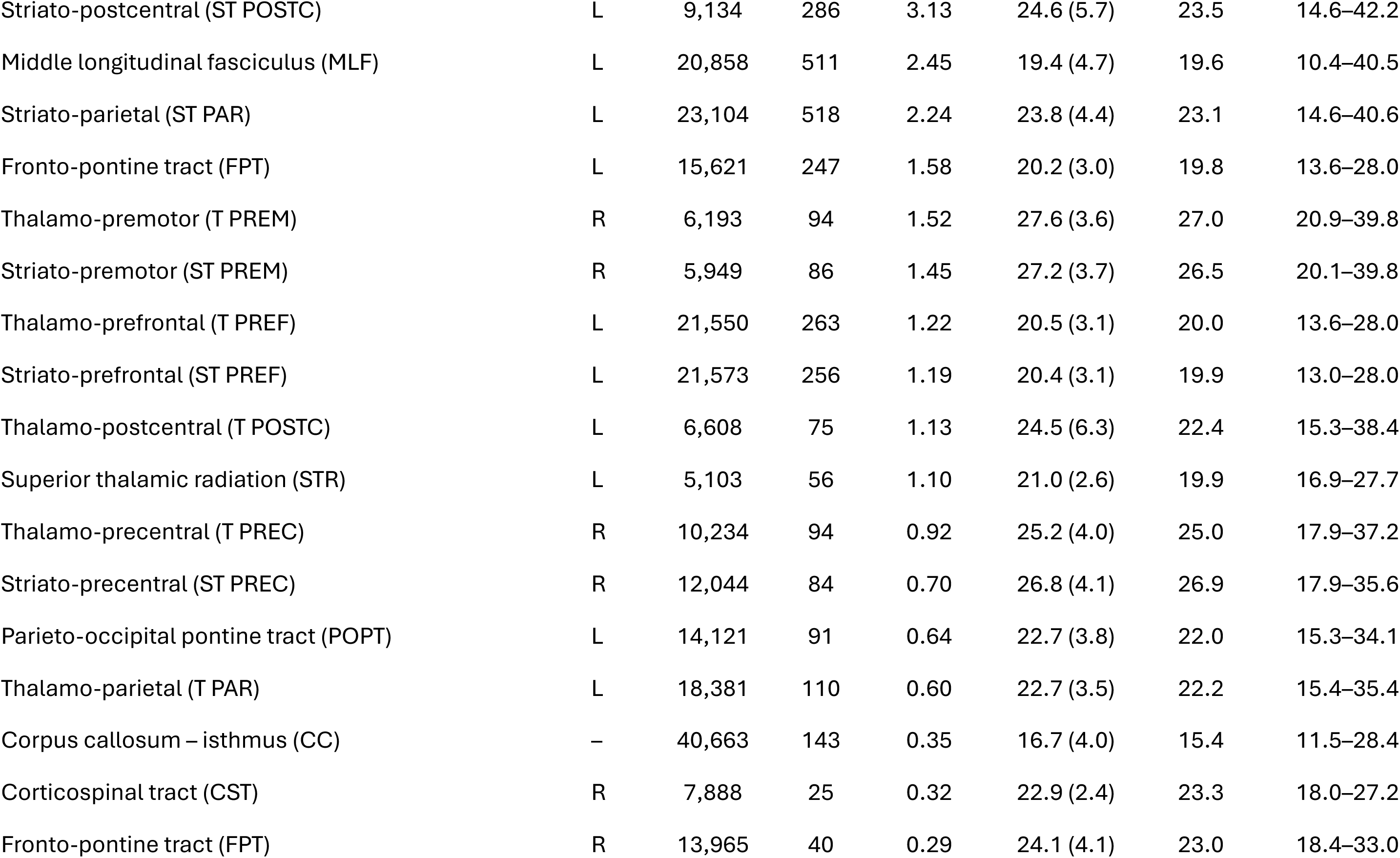
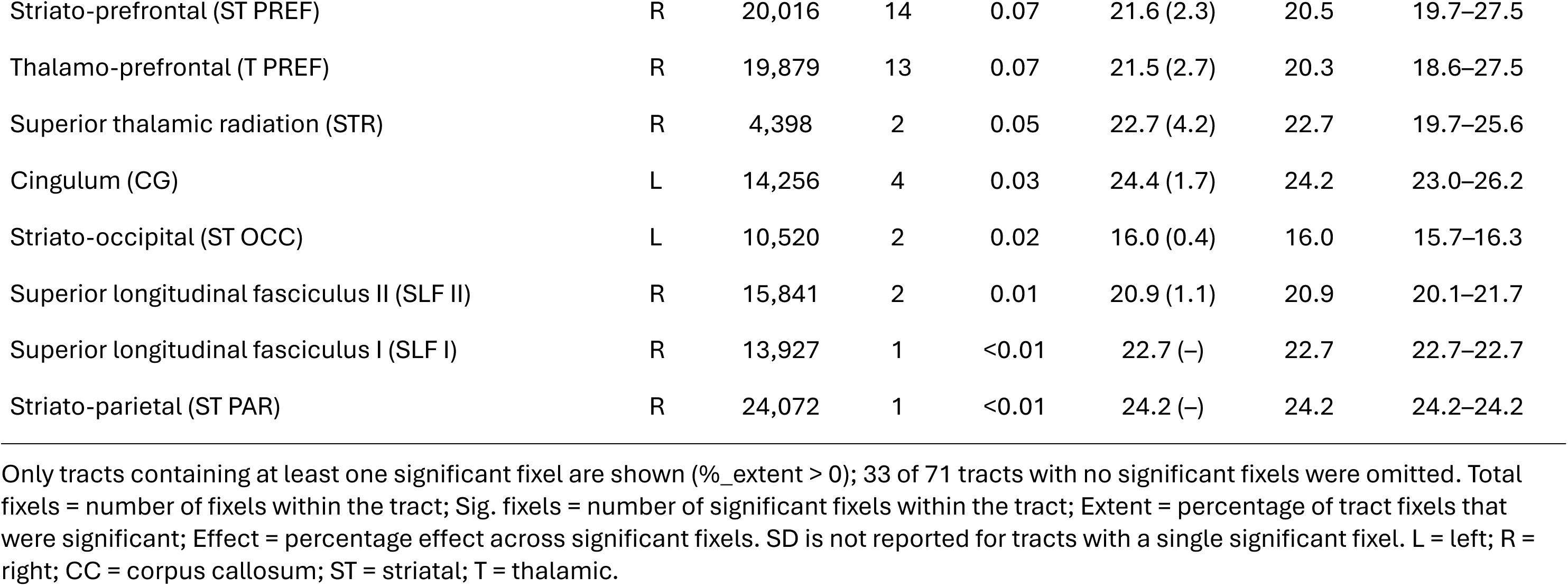
Baseline white matter tracts showing significant fibre density and cross-section (FDC) differences in nfvPPA compared to controls.

**Supplementary Table 8.**
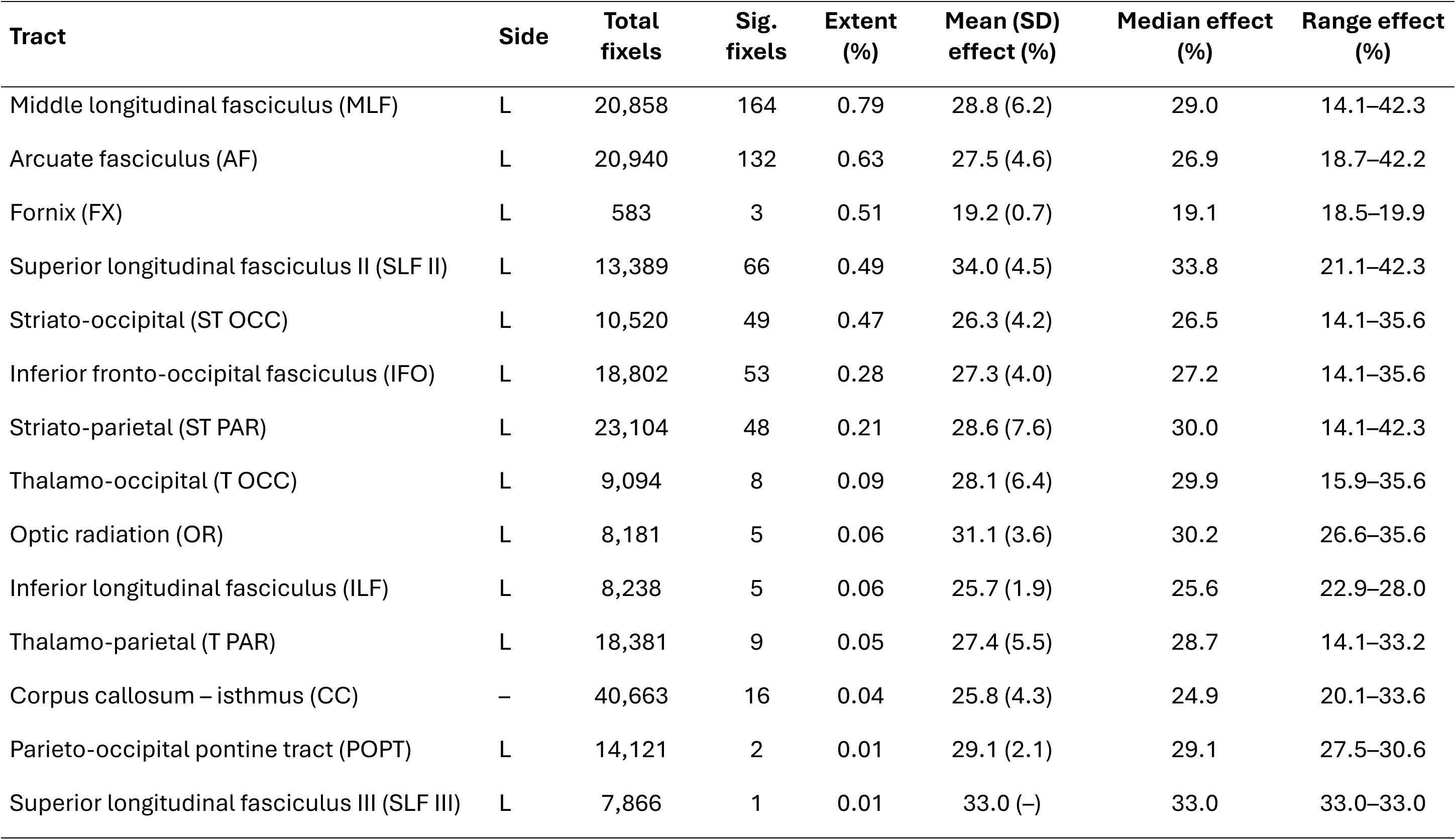
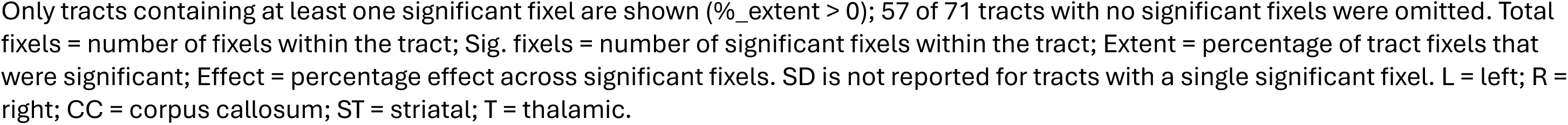
Baseline white matter tracts showing significant fibre density and cross-section (FDC) differences in lvPPA compared to controls.

**Supplementary Table 9.**
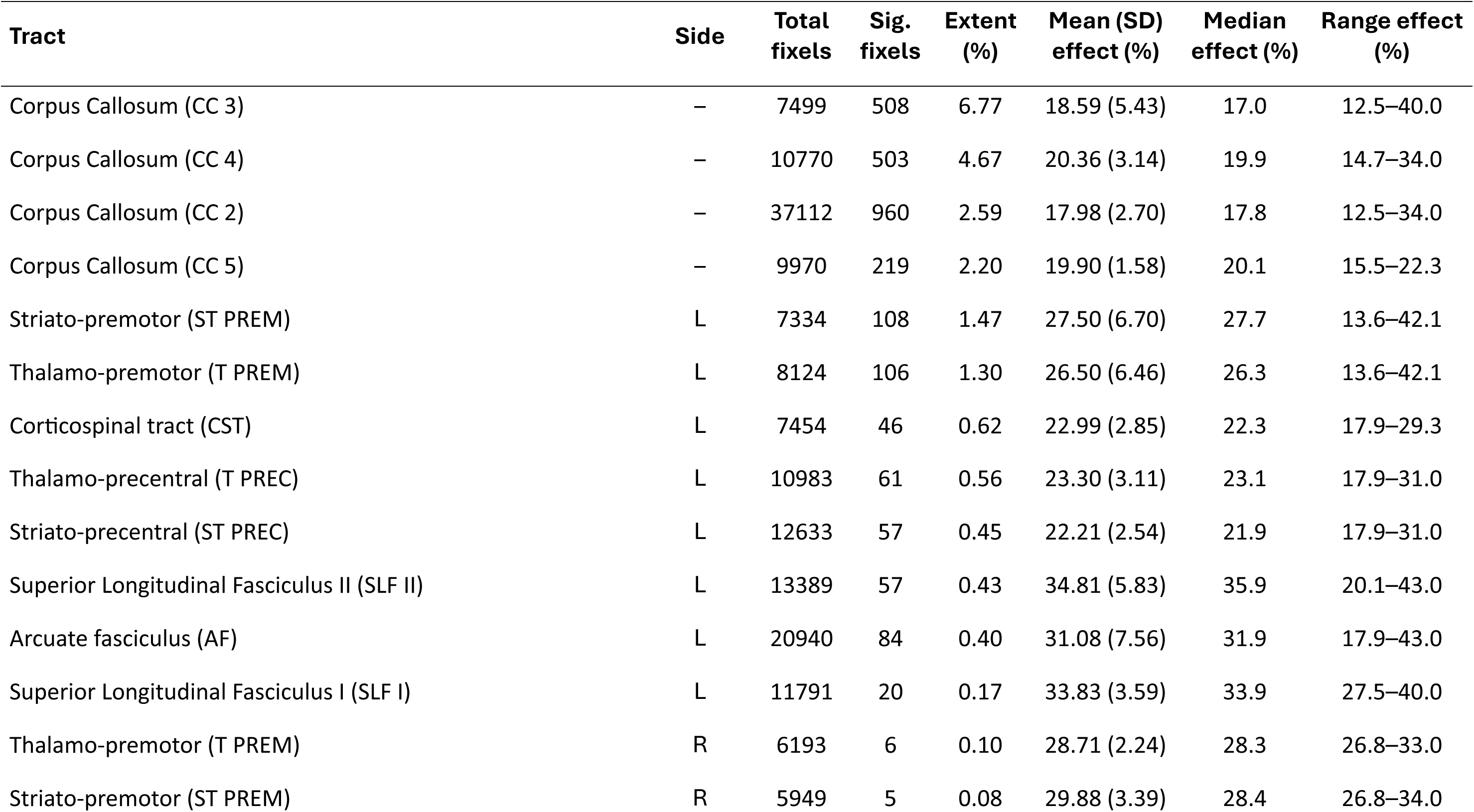
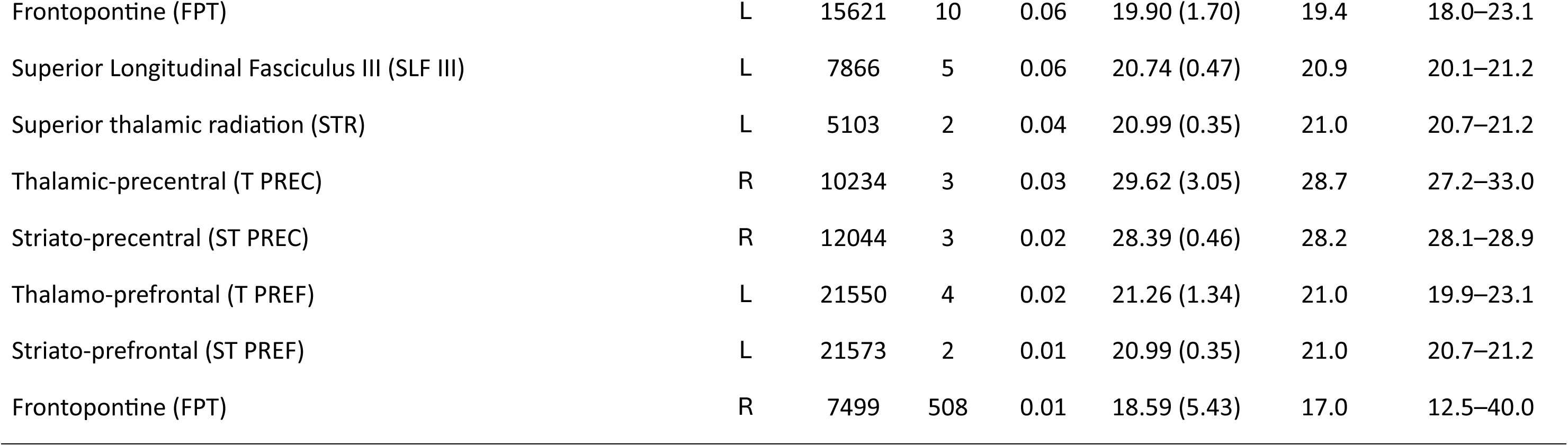
Baseline white matter tracts showing significant fibre density and cross-section (FDC) differences in nfvPPA compared to lvPPA.

**Supplementary Figure 1.**
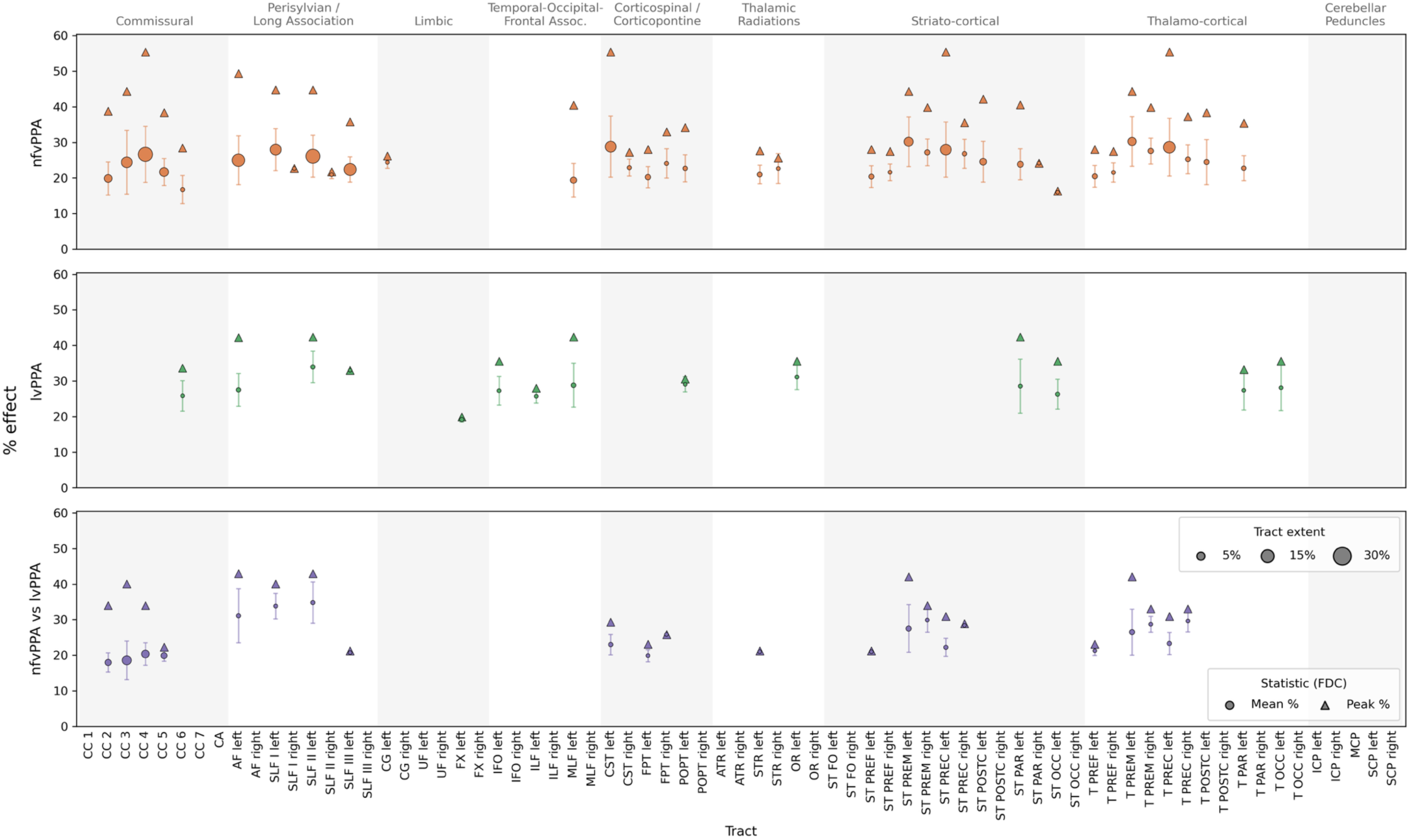
Tract-level summary of baseline FDC of whole-brain results comparing nfvPPA (top) and lvPPA (middle) to controls, and nfvPPA < lvPPA (bottom)

**Supplementary Figure 2.**
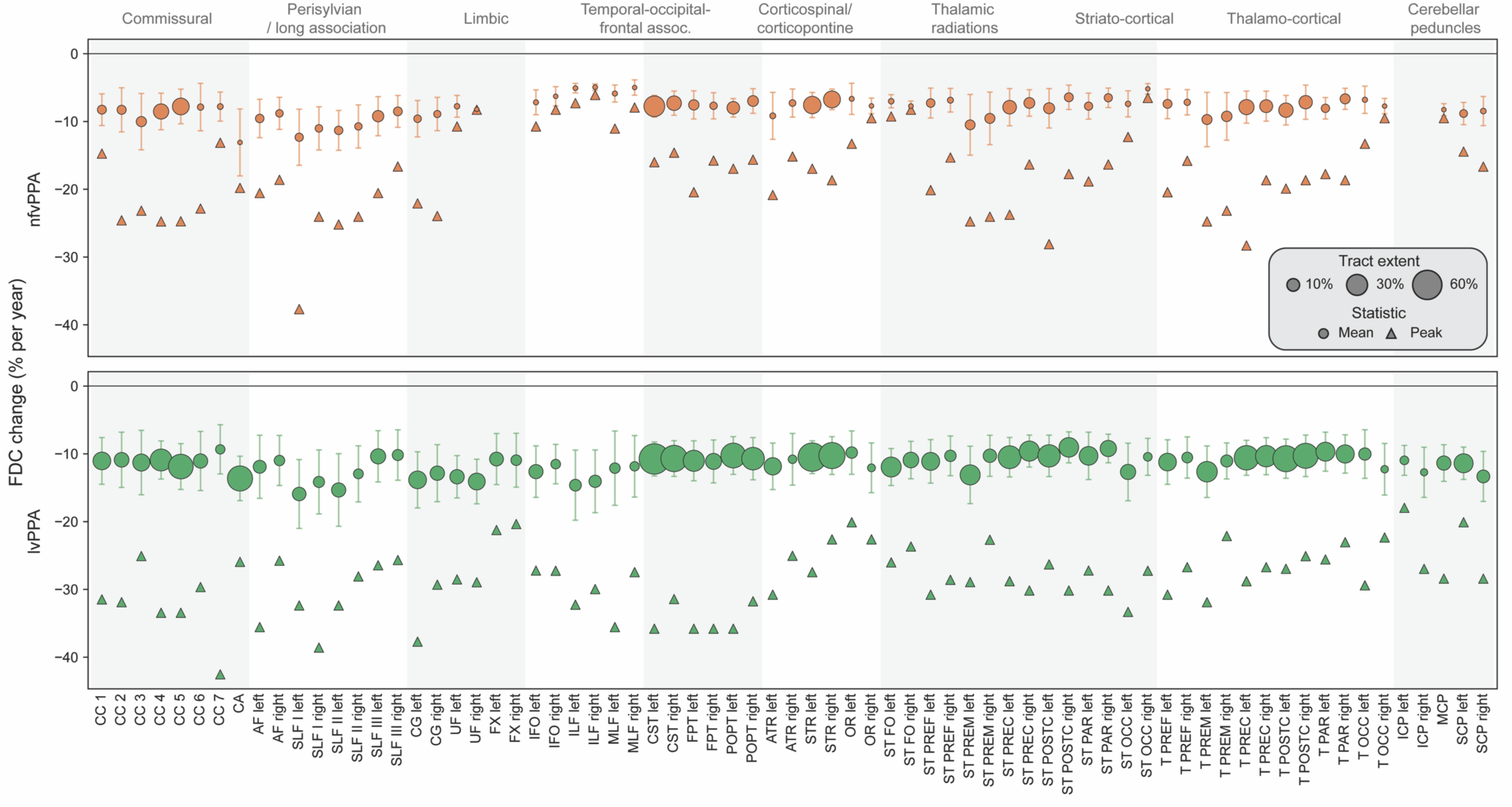
Tract-level summary of longitudinal FDC whole-brain results comparing nfvPPA slope (top) and lvPPA slope (bottom) over time.

**Supplementary Figure 3.**
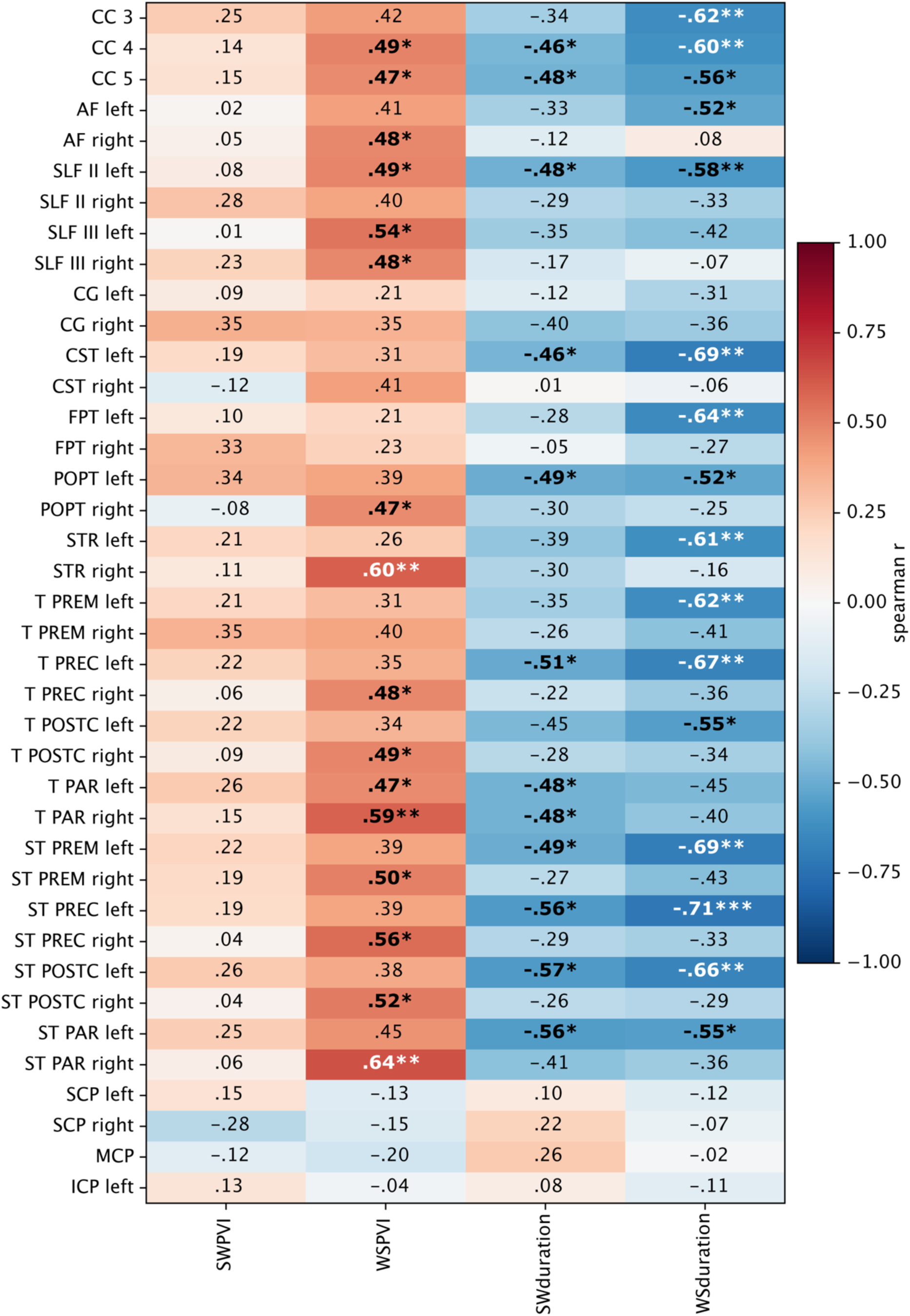
Associations between change in WM and change in speech metrics in nfvPPA Note. \**p*<.05; \*\**p*<.01; \*\*\**p*<.001 uncorrected. White bolded text where *r* > | .6|

**Supplementary Figure 4.**
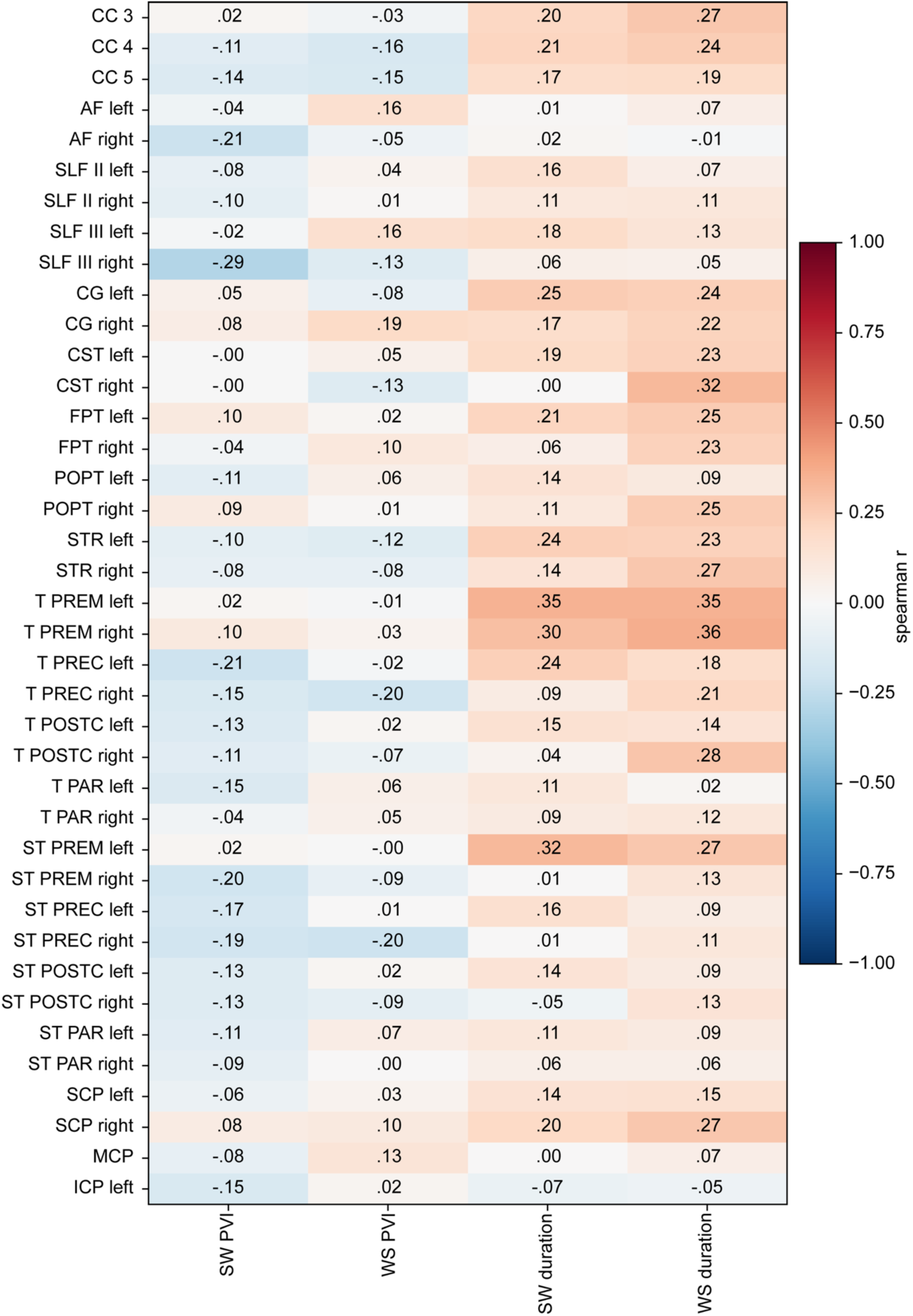
Associations between change in WM and change in speech metrics in lvPPA.

