## Supplementary Materials for "Longitudinal fixel-based analysis reveals degeneration of speech motor white matter networks in nonfluent primary progressive aphasia"

#### Imaging methods

##### *Baseline template creation sample characteristics*

Supplementary Table 1. Demographic characteristics of participants included in baseline FBA template

| | **nfvPPA<br>(n = 12)** | **lvPPA<br>(n = 12)** | **HC<br>(n = 12)** | **Statistic** | ***p*** |
|---|---|---|---|---|---|
| Sex (M:F) [1] | 6:6 | 6:6 | 4:8 | 0.22 | 0.89 |
| Age (years) | 61.9 ± 7.2 | 64.1 ± 7.2 | 63.3 ± 4.9 | 0.34 | 0.72 |
| Educations (years) | 13.3 ± 2.5 | 13.4 ± 3.6 | 12.3 ± 1.8 | 0.62 | 0.54 |
| First language [a, 1] | 9:3 | 11:1 | 12:0 | 6.83 | 0.03* |
| Disease duration (years)[2] | 4.3 ± 3.0 | 3.1 ± 1.7 | - | 1.22 | 0.24 |
| FRS (Rasch Score) [2] | 1.4 ± 1.4 | 1.3 ± 1.4 | - | 0.11 | 0.91 |

##### *Longitudinal template creation sample characteristics*

Supplementary Table 2. Baseline demographics of participants included in the longitudinal FBA template

| | **nfvPPA<br>(n = 14)** | **lvPPA<br>(n = 14)** | **Statistic** | ***p*** |
|---|---|---|---|---|
| Sex (M:F) [1] | 7:7 | 7:7 | 0.00 | 1.00 |
| Age (years) | 63.9 ± 8.8 | 65.2 ± 5.5 | -0.65 | 0.52 |
| Educations (years) | 13.9 ± 3.3 | 13.0 ± 2.8 | 1.13 | 0.27 |
| First language [a, 1] | 12:2 | 14:0 | 2.15 | 0.48 |
| Disease duration (years) [2] | 4.3 ± 2.5 | 3.5 ± 1.7 | 1.45 | 0.16 |
| Number of assessments [b] | | | - | - |
| Baseline (Year 0) | 14 | 14 | - | - |
| Year 1 | 14 | 14 | - | - |
| Year 2 | 4 | 12 | - | - |
| Year 3 | 0 | 2 | - | - |
| Total | 32 | 42 | - | - |

##### *White matter ROI for longitudinal analyses*

Supplementary Table 3. White matter tracts included in the longitudinal ROI analysis.

| System | Tract | Abbreviation | Side |
| --- | --- | --- | --- |
| Commissural | Corpus callosum – rostral body (premotor) | CC 3 | Midline |
| | Corpus callosum – anterior midbody (primary motor) | CC 4 | Midline |
| | Corpus callosum – posterior midbody (primary somatosensory) | CC 5 | Midline |
| Association | Arcuate fasciculus | AF | L, R |
| | Superior longitudinal fasciculus II | SLF II | L, R |
| | Superior longitudinal fasciculus III | SLF III | L, R |
| | Cingulum | CG | L, R |
| Projection | Corticospinal tract | CST | L, R |
| | Fronto-pontine tract | FPT | L, R |
| | Parieto-occipital pontine tract | POPT | L, R |
| Thalamic | Superior thalamic radiation | STR | L, R |
| | Thalamo-premotor | T PREM | L, R |
| | Thalamo-precentral | T PREC | L, R |
| | Thalamo-postcentral | T POSTC | L, R |
| | Thalamo-parietal | T PAR | L, R |
| Striatal | Striato-premotor | ST PREM | L, R |
| | Striato-precentral | ST PREC | L, R |

| | | | |
| --- | --- | --- | --- |
| | Striato-postcentral | ST POSTC | L, R |
| | Striato-parietal | ST PAR | L, R |
| Cerebellar | Superior cerebellar peduncle | SCP | L, R |
| | Middle cerebellar peduncle | MCP | Midline |
| | Inferior cerebellar peduncle | ICP | L |

*Note.* Tract definitions follow TractSeg (Wasserthal et al., 2018). Mean fibre density and cross-section (FDC) was extracted within each tract. L = left; R = right.

### Supplementary Results

#### Behavioural results

Supplementary Table 4. Group differences in word duration and PVI at baseline

| | nfvPPA<br>(n = 36) | lvPPA<br>(n = 36) | HC<br>(n = 36) | F | $p$ | $\eta^2$ | Post hoc |
|---|---|---|---|---|---|---|---|
| SW duration (ms) | 789.8 ± 225.1 | 684.5 ± 150.0 | 549.6 ± 79.1 | 12.98 | <.001 | 0.198 | lvPPA & HC < nfvPPA |
| WS duration (ms) | 790.7 ± 222.1 | 635.9 ± 106.7 | 576.9 ± 77.0 | 19.75 | <.001 | 0.273 | lvPPA & HC < nfvPPA |
| SW PVI | 91.1 ± 29.9 | 86.2 ± 29.4 | 99.3 ± 21.6 | 2.12 | 0.125 | 0.039 | - |
| WS PVI | 112.7 ± 22.7 | 115.3 ± 16.9 | 122.1 ± 17. | 2.29 | 0.106 | 0.042 | - |

*Note.* Values are mean ± standard deviation. nfvPPA, non-fluent variant primary progressive aphasia; lvPPA, logopenic variant primary progressive aphasia; HC, healthy controls. WD, word duration (msec); PVI; pairwise variability index; SW, strong-weak; WS, weak-strong.

Supplementary Table 5. Fixed effects from linear mixed-effects models of each speech measure over time

| Term | Estimate | *SE* | *df* | *t* | *p* | 95% CI |
|---|---|---|---|---|---|---|
| ***SW PVI*** | | | | | | |
| Diagnosis (nfvPPA) | 5.02 | 6.56 | 95.51 | 0.76 | .446 | [−8.00, 18.04] |
| Time (years) | 0.48 | 2.93 | 83.20 | 0.17 | .869 | [−5.33, 6.30] |
| Diagnosis (nfvPPA) × Time | −10.07 | 4.57 | 86.43 | −2.20 | .030 | [−19.16, −0.98] |
| ***SW duration (ms)*** | | | | | | |
| Diagnosis (nfvPPA) | 87.95 | 43.94 | 89.11 | 2.00 | .048 | [0.65, 175.26] |
| Time (years) | −24.39 | 17.75 | 79.79 | −1.37 | .173 | [−59.72, 10.94] |
| Diagnosis (nfvPPA) × Time | 135.44 | 27.82 | 82.41 | 4.87 | <.001 | [80.11, 190.78] |
| ***WS PVI*** | | | | | | |
| Diagnosis (nfvPPA) | −0.30 | 4.98 | 108.56 | −0.06 | .953 | [−10.17, 9.57] |
| Time (years) | 0.61 | 2.35 | 95.62 | 0.26 | .795 | [−4.06, 5.29] |
| Diagnosis (nfvPPA) × Time | −13.02 | 3.67 | 98.85 | −3.54 | .001 | [−20.31, −5.73] |
| ***WS duration (ms)*** | | | | | | |
| Diagnosis (nfvPPA) | 144.69 | 40.60 | 73.99 | 3.56 | .001 | [63.79, 225.59] |
| Time (years) | −1.63 | 11.01 | 69.66 | −0.15 | .883 | [−23.59, 20.34] |
| Diagnosis (nfvPPA) × Time | 72.24 | 17.35 | 70.76 | 4.16 | <.001 | [37.65, 106.83] |

*Note.* Models included diagnosis, time since baseline MRI and their interaction as fixed effects; lvPPA is the reference group. Time effects are expressed per year. The Time term is the annual slope in the lvPPA group and the Diagnosis × Time term is the difference in annual slope between nfvPPA and lvPPA. Diagnosis estimates are in the original units of each measure. Degrees of freedom were estimated with the Satterthwaite approximation. CI = confidence interval; nfvPPA = nonfluent variant of primary progressive aphasia; SE = standard error.

Supplementary Table 6. Estimated annual rate of change in each speech measure by group, and the between-group difference in slopes.

| **Contrast** | **Slope** | ***SE*** | ***df*** | ***t*** | ***p*** | **95% CI** | ***d / year*** | **95% CI (d)** |
| --- | --- | --- | --- | --- | --- | --- | --- | --- |
| ***SW PVI*** | | | | | | | | |
| lvPPA | 0.48 | 2.93 | 83.20 | 0.17 | .869 | [−5.33, 6.30] | 0.02 | [−0.18, 0.22] |
| nfvPPA | −9.58 | 3.52 | 88.71 | −2.73 | .008 | [−16.57, −2.60] | −0.33 | [−0.57, −0.09] |
| nfvPPA – lvPPA | −10.07 | 4.57 | 86.43 | −2.20 | .030 | [−19.16, −0.98] | −0.35 | [−0.66, −0.03] |
| ***SW duration (ms)*** | | | | | | | | |
| lvPPA | −24.39 | 17.75 | 79.79 | −1.37 | .173 | [−59.72, 10.94] | −0.13 | [−0.31, 0.06] |
| nfvPPA | 111.05 | 21.42 | 84.25 | 5.19 | <.001 | [68.46, 153.64] | 0.58 | [0.36, 0.80] |
| nfvPPA – lvPPA | 135.44 | 27.82 | 82.41 | 4.87 | <.001 | [80.11, 190.78] | 0.71 | [0.42, 1.00] |
| ***WS PVI*** | | | | | | | | |
| lvPPA | 0.61 | 2.35 | 95.62 | 0.26 | .795 | [−4.06, 5.29] | 0.03 | [−0.18, 0.24] |
| nfvPPA | −12.41 | 2.82 | 101.12 | −4.40 | <.001 | [−18.00, −6.81] | −0.56 | [−0.82, −0.31] |
| nfvPPA − lvPPA | −13.02 | 3.67 | 98.85 | −3.54 | .001 | [−20.31, −5.73] | −0.59 | [−0.92, −0.26] |
| ***WS duration (ms)*** | | | | | | | | |
| lvPPA | −1.63 | 11.01 | 69.66 | −0.15 | .883 | [−23.59, 20.34] | −0.01 | [−0.14, 0.12] |
| nfvPPA | 70.61 | 13.40 | 71.52 | 5.27 | <.001 | [43.89, 97.34] | 0.41 | [0.25, 0.56] |
| nfvPPA − lvPPA | 72.24 | 17.35 | 70.76 | 4.16 | <.001 | [37.65, 106.83] | 0.41 | [0.22, 0.61] |

*Note.* Slopes are estimated marginal trends from the linear mixed-effects models, expressed per year. NfvPPA − lvPPA is the difference between group slopes. d / year is the standardised rate of change per year. CI = confidence interval; nfvPPA= nonfluent variant of primary progressive aphasia; lvPPA: logopenic-variant of primary progressive aphasia; SE = standard error.

### Neuroimaging supplementary results

#### *Baseline FDC results across all tracts*

Supplementary Table 7. Baseline white matter tracts showing significant fibre density and cross-section (FDC) differences in nfvPPA compared to controls

| Tract | Side | Total fixels | Sig. fixels | Extent (%) | Mean (SD) (%) | Median (%) | Range (%) |
|---|---|---|---|---|---|---|---|
| Corpus callosum – anterior midbody (CC) | – | 10,770 | 2,034 | 18.89 | 26.6 (7.9) | 25.0 | 11.5–55.5 |
| Superior longitudinal fasciculus II (SLF II) | L | 13,389 | 2,446 | 18.27 | 26.1 (5.9) | 25.2 | 12.5–44.7 |
| Arcuate fasciculus (AF) | L | 20,940 | 2,946 | 14.07 | 25.0 (6.8) | 23.6 | 10.4–49.4 |
| Superior longitudinal fasciculus III (SLF III) | L | 7,866 | 1,038 | 13.20 | 22.4 (3.6) | 21.9 | 13.0–35.8 |
| Thalamo-precentral (T PREC) | L | 10,983 | 1,367 | 12.45 | 28.6 (8.1) | 27.4 | 13.0–55.5 |
| Superior longitudinal fasciculus I (SLF I) | L | 11,791 | 1,254 | 10.64 | 28.0 (5.9) | 27.3 | 14.3–44.7 |
| Corticospinal tract (CST) | L | 7,454 | 790 | 10.60 | 28.8 (8.6) | 27.3 | 13.1–55.5 |
| Striato-precentral (ST PREC) | L | 12,633 | 1,286 | 10.18 | 28.0 (7.7) | 26.7 | 13.0–55.5 |
| Corpus callosum – rostral body (CC) | – | 7,499 | 755 | 10.07 | 24.4 (9.0) | 23.6 | 11.0–44.4 |
| Striato-premotor (ST PREM) | L | 7,334 | 503 | 6.86 | 30.2 (7.0) | 30.5 | 12.5–44.4 |
| Corpus callosum – posterior midbody (CC) | – | 9,970 | 638 | 6.40 | 21.7 (3.8) | 21.4 | 11.5–38.4 |
| Thalamo-premotor (T PREM) | L | 8,124 | 438 | 5.39 | 30.3 (7.0) | 30.4 | 12.5–44.4 |
| Corpus callosum – genu (CC) | – | 37,112 | 1,745 | 4.70 | 19.9 (4.6) | 19.4 | 11.0–38.7 |

| | | | | | | | |
|---|---|---|---|---|---|---|---|
| Striato-postcentral (ST POSTC) | L | 9,134 | 286 | 3.13 | 24.6 (5.7) | 23.5 | 14.6–42.2 |
| Middle longitudinal fasciculus (MLF) | L | 20,858 | 511 | 2.45 | 19.4 (4.7) | 19.6 | 10.4–40.5 |
| Striato-parietal (ST PAR) | L | 23,104 | 518 | 2.24 | 23.8 (4.4) | 23.1 | 14.6–40.6 |
| Fronto-pontine tract (FPT) | L | 15,621 | 247 | 1.58 | 20.2 (3.0) | 19.8 | 13.6–28.0 |
| Thalamo-premotor (T PREM) | R | 6,193 | 94 | 1.52 | 27.6 (3.6) | 27.0 | 20.9–39.8 |
| Striato-premotor (ST PREM) | R | 5,949 | 86 | 1.45 | 27.2 (3.7) | 26.5 | 20.1–39.8 |
| Thalamo-prefrontal (T PREF) | L | 21,550 | 263 | 1.22 | 20.5 (3.1) | 20.0 | 13.6–28.0 |
| Striato-prefrontal (ST PREF) | L | 21,573 | 256 | 1.19 | 20.4 (3.1) | 19.9 | 13.0–28.0 |
| Thalamo-postcentral (T POSTC) | L | 6,608 | 75 | 1.13 | 24.5 (6.3) | 22.4 | 15.3–38.4 |
| Superior thalamic radiation (STR) | L | 5,103 | 56 | 1.10 | 21.0 (2.6) | 19.9 | 16.9–27.7 |
| Thalamo-precentral (T PREC) | R | 10,234 | 94 | 0.92 | 25.2 (4.0) | 25.0 | 17.9–37.2 |
| Striato-precentral (ST PREC) | R | 12,044 | 84 | 0.70 | 26.8 (4.1) | 26.9 | 17.9–35.6 |
| Parieto-occipital pontine tract (POPT) | L | 14,121 | 91 | 0.64 | 22.7 (3.8) | 22.0 | 15.3–34.1 |
| Thalamo-parietal (T PAR) | L | 18,381 | 110 | 0.60 | 22.7 (3.5) | 22.2 | 15.4–35.4 |
| Corpus callosum – isthmus (CC) | – | 40,663 | 143 | 0.35 | 16.7 (4.0) | 15.4 | 11.5–28.4 |
| Corticospinal tract (CST) | R | 7,888 | 25 | 0.32 | 22.9 (2.4) | 23.3 | 18.0–27.2 |
| Fronto-pontine tract (FPT) | R | 13,965 | 40 | 0.29 | 24.1 (4.1) | 23.0 | 18.4–33.0 |

| | | | | | | | |
|---|---|---|---|---|---|---|---|
| Striato-prefrontal (ST PREF) | R | 20,016 | 14 | 0.07 | 21.6 (2.3) | 20.5 | 19.7–27.5 |
| Thalamo-prefrontal (T PREF) | R | 19,879 | 13 | 0.07 | 21.5 (2.7) | 20.3 | 18.6–27.5 |
| Superior thalamic radiation (STR) | R | 4,398 | 2 | 0.05 | 22.7 (4.2) | 22.7 | 19.7–25.6 |
| Cingulum (CG) | L | 14,256 | 4 | 0.03 | 24.4 (1.7) | 24.2 | 23.0–26.2 |
| Striato-occipital (ST OCC) | L | 10,520 | 2 | 0.02 | 16.0 (0.4) | 16.0 | 15.7–16.3 |
| Superior longitudinal fasciculus II (SLF II) | R | 15,841 | 2 | 0.01 | 20.9 (1.1) | 20.9 | 20.1–21.7 |
| Superior longitudinal fasciculus I (SLF I) | R | 13,927 | 1 | <0.01 | 22.7 (–) | 22.7 | 22.7–22.7 |
| Striato-parietal (ST PAR) | R | 24,072 | 1 | <0.01 | 24.2 (–) | 24.2 | 24.2–24.2 |

Only tracts containing at least one significant fixel are shown (%_extent > 0); 33 of 71 tracts with no significant fixels were omitted. Total fixels = number of fixels within the tract; Sig. fixels = number of significant fixels within the tract; Extent = percentage of tract fixels that were significant; Effect = percentage effect across significant fixels. SD is not reported for tracts with a single significant fixel. L = left; R = right; CC = corpus callosum; ST = striatal; T = thalamic.

Supplementary Table 8. Baseline white matter tracts showing significant fibre density and cross-section (FDC) differences in lvPPA compared to controls

| Tract | Side | Total fixels | Sig. fixels | Extent (%) | Mean (SD) effect (%) | Median effect (%) | Range effect (%) |
| --- | --- | --- | --- | --- | --- | --- | --- |
| Middle longitudinal fasciculus (MLF) | L | 20,858 | 164 | 0.79 | 28.8 (6.2) | 29.0 | 14.1–42.3 |
| Arcuate fasciculus (AF) | L | 20,940 | 132 | 0.63 | 27.5 (4.6) | 26.9 | 18.7–42.2 |
| Fornix (FX) | L | 583 | 3 | 0.51 | 19.2 (0.7) | 19.1 | 18.5–19.9 |
| Superior longitudinal fasciculus II (SLF II) | L | 13,389 | 66 | 0.49 | 34.0 (4.5) | 33.8 | 21.1–42.3 |
| Striato-occipital (ST OCC) | L | 10,520 | 49 | 0.47 | 26.3 (4.2) | 26.5 | 14.1–35.6 |
| Inferior fronto-occipital fasciculus (IFO) | L | 18,802 | 53 | 0.28 | 27.3 (4.0) | 27.2 | 14.1–35.6 |
| Striato-parietal (ST PAR) | L | 23,104 | 48 | 0.21 | 28.6 (7.6) | 30.0 | 14.1–42.3 |
| Thalamo-occipital (T OCC) | L | 9,094 | 8 | 0.09 | 28.1 (6.4) | 29.9 | 15.9–35.6 |
| Optic radiation (OR) | L | 8,181 | 5 | 0.06 | 31.1 (3.6) | 30.2 | 26.6–35.6 |
| Inferior longitudinal fasciculus (ILF) | L | 8,238 | 5 | 0.06 | 25.7 (1.9) | 25.6 | 22.9–28.0 |
| Thalamo-parietal (T PAR) | L | 18,381 | 9 | 0.05 | 27.4 (5.5) | 28.7 | 14.1–33.2 |
| Corpus callosum – isthmus (CC) | – | 40,663 | 16 | 0.04 | 25.8 (4.3) | 24.9 | 20.1–33.6 |
| Parieto-occipital pontine tract (POPT) | L | 14,121 | 2 | 0.01 | 29.1 (2.1) | 29.1 | 27.5–30.6 |
| Superior longitudinal fasciculus III (SLF III) | L | 7,866 | 1 | 0.01 | 33.0 (–) | 33.0 | 33.0–33.0 |

Only tracts containing at least one significant fixel are shown (%_extent > 0); 57 of 71 tracts with no significant fixels were omitted. Total fixels = number of fixels within the tract; Sig. fixels = number of significant fixels within the tract; Extent = percentage of tract fixels that were significant; Effect = percentage effect across significant fixels. SD is not reported for tracts with a single significant fixel. L = left; R = right; CC = corpus callosum; ST = striatal; T = thalamic.

Supplementary Table 9. Baseline white matter tracts showing significant fibre density and cross-section (FDC) differences in nfvPPA compared to lvPPA

| Tract | Side | Total fixels | Sig. fixels | Extent (%) | Mean (SD) effect (%) | Median effect (%) | Range effect (%) |
| --- | --- | --- | --- | --- | --- | --- | --- |
| Corpus Callosum (CC 3) | – | 7499 | 508 | 6.77 | 18.59 (5.43) | 17.0 | 12.5–40.0 |
| Corpus Callosum (CC 4) | – | 10770 | 503 | 4.67 | 20.36 (3.14) | 19.9 | 14.7–34.0 |
| Corpus Callosum (CC 2) | – | 37112 | 960 | 2.59 | 17.98 (2.70) | 17.8 | 12.5–34.0 |
| Corpus Callosum (CC 5) | – | 9970 | 219 | 2.20 | 19.90 (1.58) | 20.1 | 15.5–22.3 |
| Striato-premotor (ST PREM) | L | 7334 | 108 | 1.47 | 27.50 (6.70) | 27.7 | 13.6–42.1 |
| Thalamo-premotor (T PREM) | L | 8124 | 106 | 1.30 | 26.50 (6.46) | 26.3 | 13.6–42.1 |
| Corticospinal tract (CST) | L | 7454 | 46 | 0.62 | 22.99 (2.85) | 22.3 | 17.9–29.3 |
| Thalamo-precentral (T PREC) | L | 10983 | 61 | 0.56 | 23.30 (3.11) | 23.1 | 17.9–31.0 |
| Striato-precentral (ST PREC) | L | 12633 | 57 | 0.45 | 22.21 (2.54) | 21.9 | 17.9–31.0 |
| Superior Longitudinal Fasciculus II (SLF II) | L | 13389 | 57 | 0.43 | 34.81 (5.83) | 35.9 | 20.1–43.0 |
| Arcuate fasciculus (AF) | L | 20940 | 84 | 0.40 | 31.08 (7.56) | 31.9 | 17.9–43.0 |
| Superior Longitudinal Fasciculus I (SLF I) | L | 11791 | 20 | 0.17 | 33.83 (3.59) | 33.9 | 27.5–40.0 |
| Thalamo-premotor (T PREM) | R | 6193 | 6 | 0.10 | 28.71 (2.24) | 28.3 | 26.8–33.0 |
| Striato-premotor (ST PREM) | R | 5949 | 5 | 0.08 | 29.88 (3.39) | 28.4 | 26.8–34.0 |

| | | | | | | | |
|---|---|---|---|---|---|---|---|
| Frontopontine (FPT) | L | 15621 | 10 | 0.06 | 19.90 (1.70) | 19.4 | 18.0–23.1 |
| Superior Longitudinal Fasciculus III (SLF III) | L | 7866 | 5 | 0.06 | 20.74 (0.47) | 20.9 | 20.1–21.2 |
| Superior thalamic radiation (STR) | L | 5103 | 2 | 0.04 | 20.99 (0.35) | 21.0 | 20.7–21.2 |
| Thalamic-precentral (T PREC) | R | 10234 | 3 | 0.03 | 29.62 (3.05) | 28.7 | 27.2–33.0 |
| Striato-precentral (ST PREC) | R | 12044 | 3 | 0.02 | 28.39 (0.46) | 28.2 | 28.1–28.9 |
| Thalamo-prefrontal (T PREF) | L | 21550 | 4 | 0.02 | 21.26 (1.34) | 21.0 | 19.9–23.1 |
| Striato-prefrontal (ST PREF) | L | 21573 | 2 | 0.01 | 20.99 (0.35) | 21.0 | 20.7–21.2 |
| Frontopontine (FPT) | R | 7499 | 508 | 0.01 | 18.59 (5.43) | 17.0 | 12.5–40.0 |

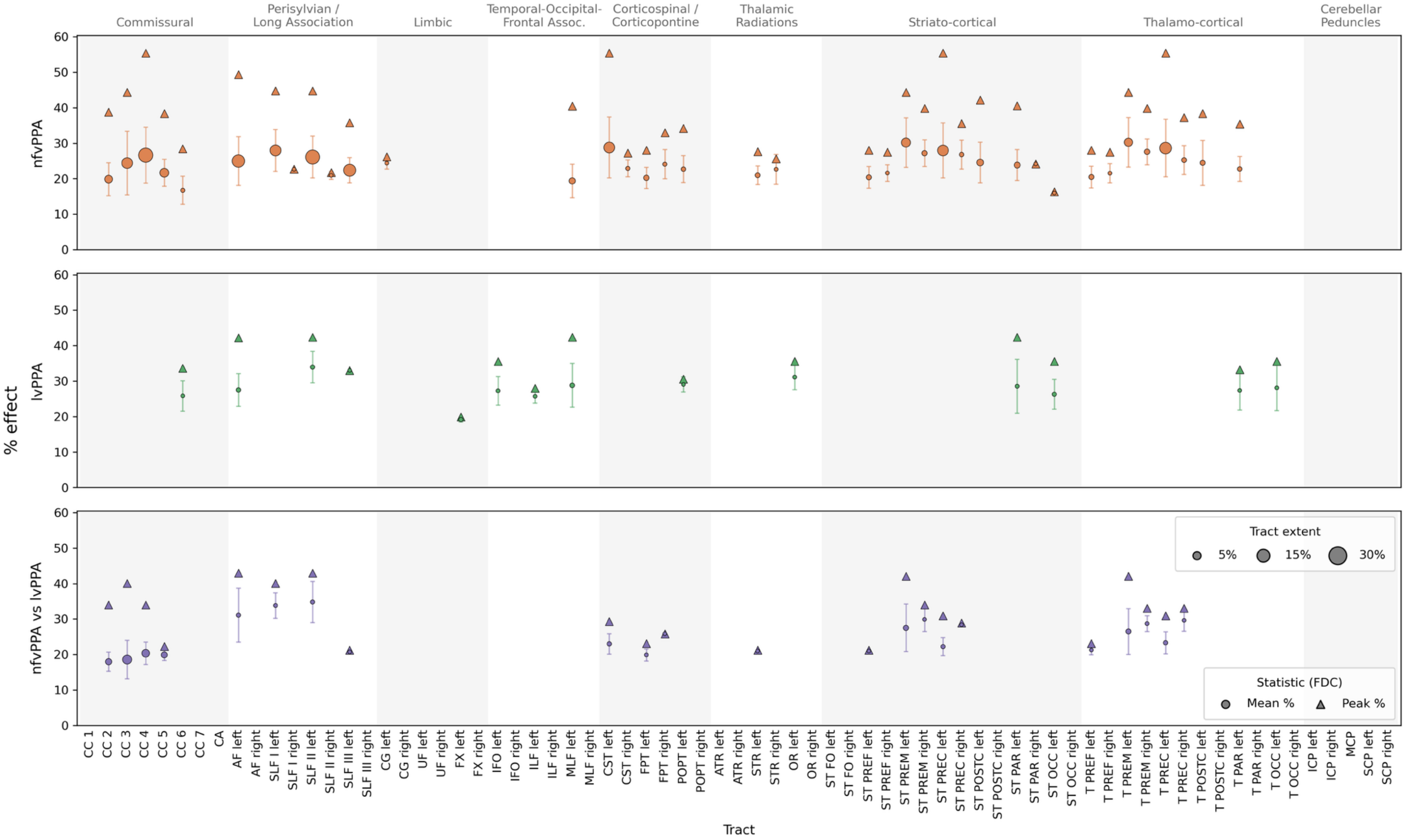


Supplementary Figure 1. Tract-level summary of baseline FDC of whole-brain results comparing nfvPPA (top) and lvPPA (middle) to controls, and nfvPPA < lvPPA (bottom)

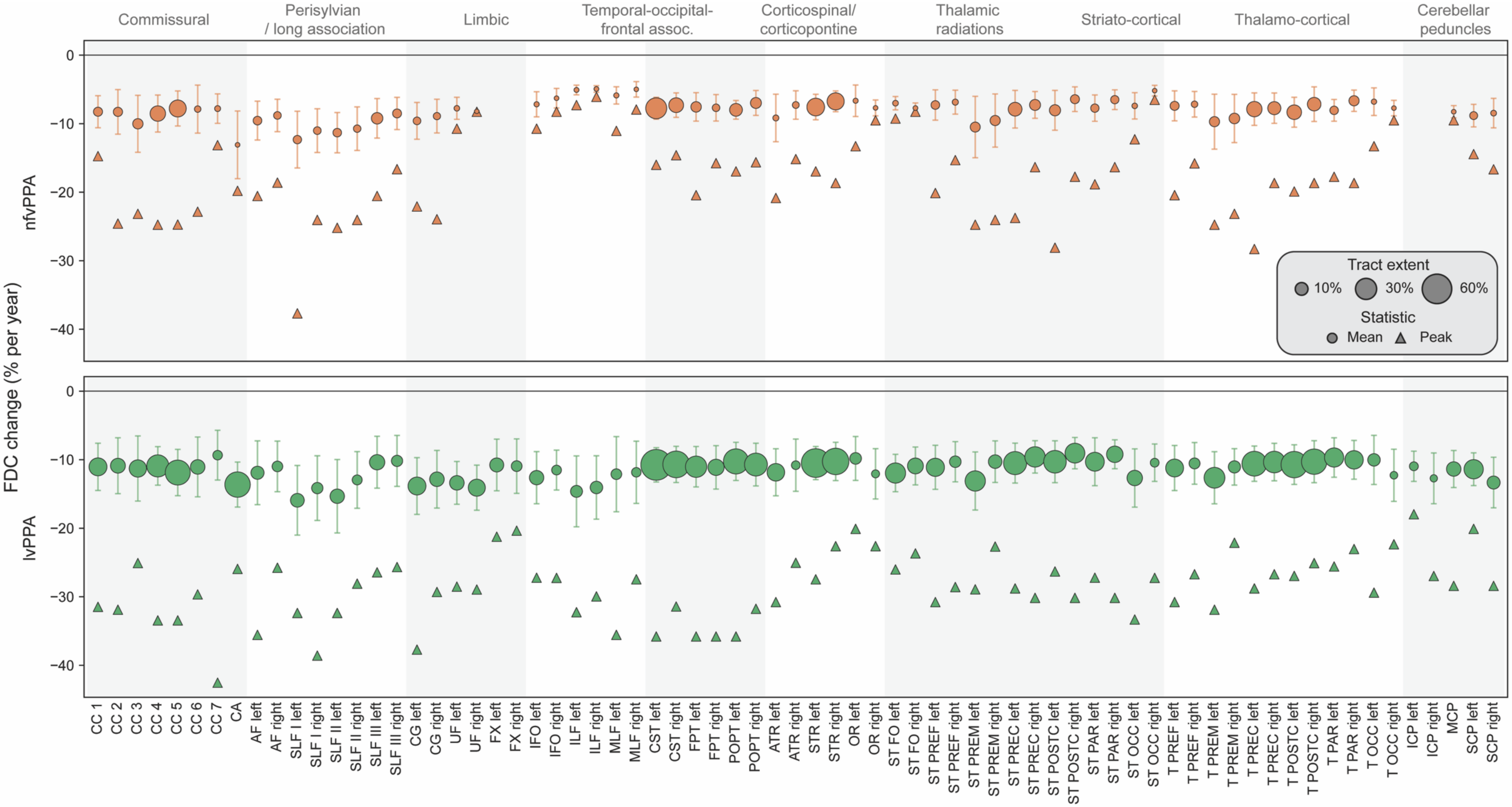


Supplementary Figure 2. Tract-level summary of longitudinal FDC whole-brain results comparing nfvPPA slope (top) and lvPPA slope (bottom) over time.

Supplementary Figure 3. Associations between change in WM and change in speech metrics in nfvPPA

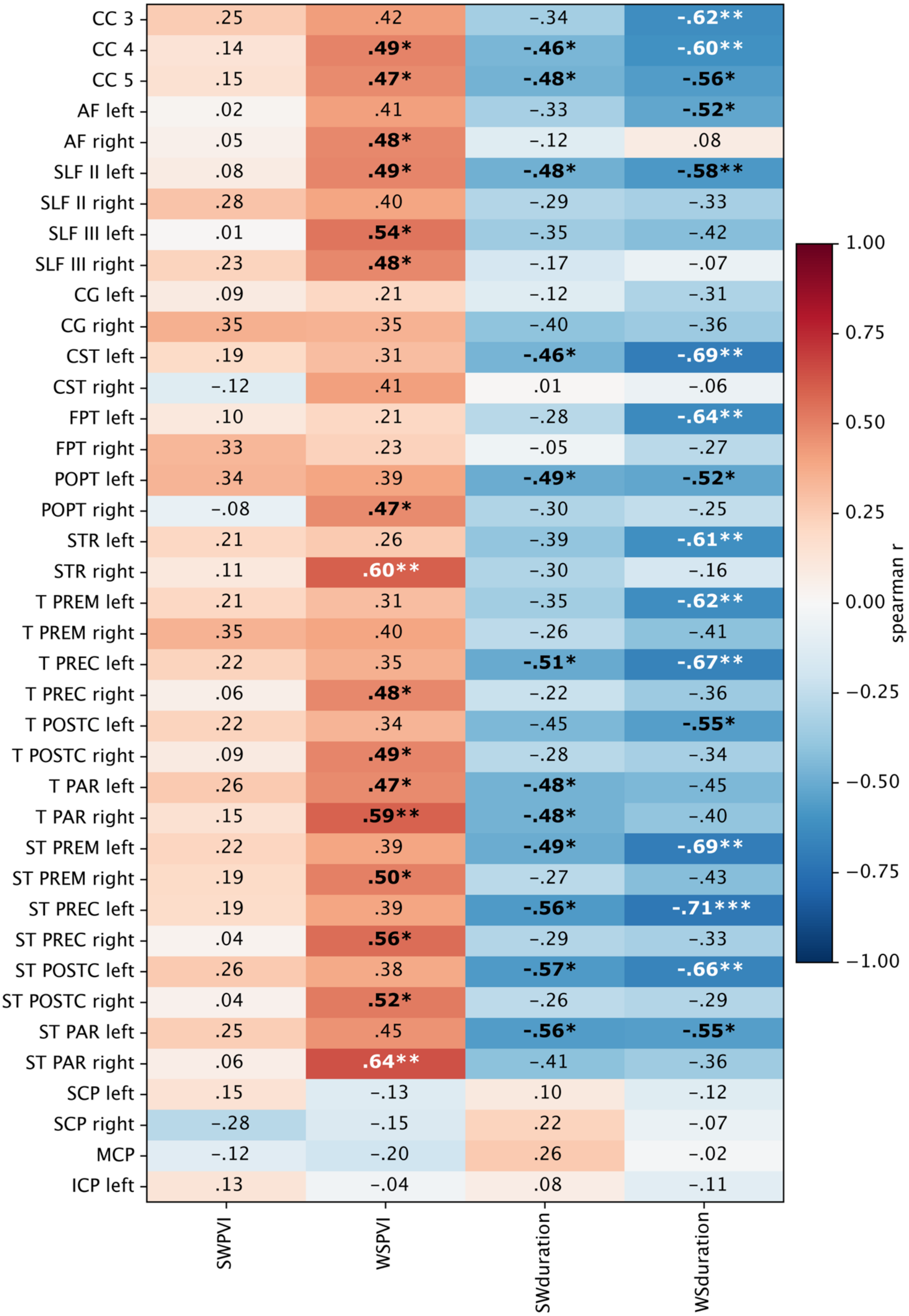

Note. *$p<.05$; **$p<.01$; ***$p<.001$ uncorrected. White bolded text where $r > | .6|$

Supplementary Figure 4. Associations between change in WM and change in speech metrics in lvPPA.

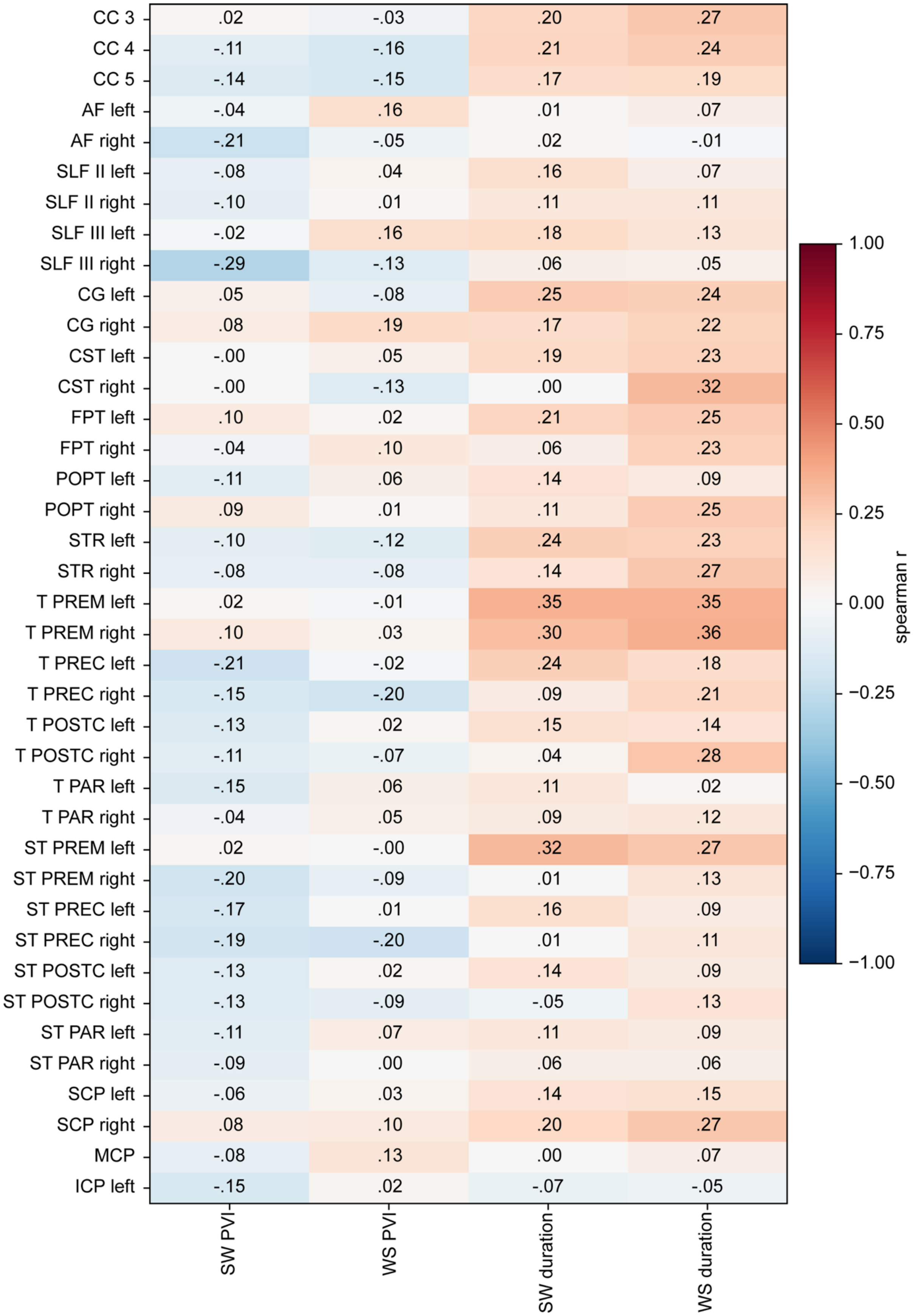


### Supplementary Materials

#### Imaging methods

##### *Baseline template creation sample characteristics*

Supplementary Table 1. Demographic characteristics of participants included in baseline FBA template

| | **nfvPPA**<br>**(n = 12)** | **lvPPA**<br>**(n = 12)** | **HC**<br>**(n = 12)** | **Statistic** | ***p*** |
| --- | --- | --- | --- | --- | --- |
| Sex (M:F) [1] | 6:6 | 6:6 | 4:8 | 0.22 | 0.89 |
| Age (years) | 61.9 ± 7.2 | 64.1 ± 7.2 | 63.3 ± 4.9 | 0.34 | 0.72 |
| Educations (years) | 13.3 ± 2.5 | 13.4 ± 3.6 | 12.3 ± 1.8 | 0.62 | 0.54 |
| First language [a, 1] | 9:3 | 11:1 | 12:0 | 6.83 | 0.03* |
| Disease duration (years)[2] | 4.3 ± 3.0 | 3.1 ± 1.7 | - | 1.22 | 0.24 |
| FRS (Rasch Score) [2] | 1.4 ± 1.4 | 1.3 ± 1.4 | - | 0.11 | 0.91 |

##### *Longitudinal template creation sample characteristics*

Supplementary Table 2. Baseline demographics of participants included in the longitudinal FBA template

| | **nfvPPA**<br>**(n = 14)** | **lvPPA**<br>**(n = 14)** | **Statistic** | ***p*** |
| --- | --- | --- | --- | --- |
| Sex (M:F) [1] | 7:7 | 7:7 | 0.00 | 1.00 |
| Age (years) | 63.9 ± 8.8 | 65.2 ± 5.5 | -0.65 | 0.52 |
| Educations (years) | 13.9 ± 3.3 | 13.0 ± 2.8 | 1.13 | 0.27 |
| First language [a, 1] | 12:2 | 14:0 | 2.15 | 0.48 |
| Disease duration (years) [2] | 4.3 ± 2.5 | 3.5 ± 1.7 | 1.45 | 0.16 |
| Number of assessments [b] | | | - | - |
| Baseline (Year 0) | 14 | 14 | - | - |
| Year 1 | 14 | 14 | - | - |
| Year 2 | 4 | 12 | - | - |
| Year 3 | 0 | 2 | - | - |
| Total | 32 | 42 | - | - |

##### *White matter ROI for longitudinal analyses*

Supplementary Table 3. White matter tracts included in the longitudinal ROI analysis.

| System | Tract | Abbreviation | Side |
| --- | --- | --- | --- |
| Commissural | Corpus callosum – rostral body (premotor) | CC 3 | Midline |
| | Corpus callosum – anterior midbody (primary motor) | CC 4 | Midline |
| | Corpus callosum – posterior midbody (primary somatosensory) | CC 5 | Midline |
| Association | Arcuate fasciculus | AF | L, R |
| | Superior longitudinal fasciculus II | SLF II | L, R |
| | Superior longitudinal fasciculus III | SLF III | L, R |
| | Cingulum | CG | L, R |
| Projection | Corticospinal tract | CST | L, R |
| | Fronto-pontine tract | FPT | L, R |
| | Parieto-occipital pontine tract | POPT | L, R |
| Thalamic | Superior thalamic radiation | STR | L, R |
| | Thalamo-premotor | T PREM | L, R |
| | Thalamo-precentral | T PREC | L, R |
| | Thalamo-postcentral | T POSTC | L, R |
| | Thalamo-parietal | T PAR | L, R |
| Striatal | Striato-premotor | ST PREM | L, R |
| | Striato-precentral | ST PREC | L, R |

| | | | |
| --- | --- | --- | --- |
| | Striato-postcentral | ST POSTC | L, R |
| | Striato-parietal | ST PAR | L, R |
| Cerebellar | Superior cerebellar peduncle | SCP | L, R |
| | Middle cerebellar peduncle | MCP | Midline |
| | Inferior cerebellar peduncle | ICP | L |

*Note.* Tract definitions follow TractSeg (Wasserthal et al., 2018). Mean fibre density and cross-section (FDC) was extracted within each tract. L = left; R = right.

### Supplementary Results

#### Behavioural results

Supplementary Table 4. Group differences in word duration and PVI at baseline

| | nfvPPA (n = 36) | lvPPA (n = 36) | HC (n = 36) | F | *p* | $\eta^2$ | Post hoc |
|---|---|---|---|---|---|---|---|
| SW duration (ms) | 789.8 ± 225.1 | 684.5 ± 150.0 | 549.6 ± 79.1 | 12.98 | <.001 | 0.198 | lvPPA & HC < nfvPPA |
| WS duration (ms) | 790.7 ± 222.1 | 635.9 ± 106.7 | 576.9 ± 77.0 | 19.75 | <.001 | 0.273 | lvPPA & HC < nfvPPA |
| SW PVI | 91.1 ± 29.9 | 86.2 ± 29.4 | 99.3 ± 21.6 | 2.12 | 0.125 | 0.039 | - |
| WS PVI | 112.7 ± 22.7 | 115.3 ± 16.9 | 122.1 ± 17. | 2.29 | 0.106 | 0.042 | - |

*Note.* Values are mean ± standard deviation. nfvPPA, non-fluent variant primary progressive aphasia; lvPPA, logopenic variant primary progressive aphasia; HC, healthy controls. WD, word duration (msec); PVI; pairwise variability index; SW, strong-weak; WS, weak-strong.

Supplementary Table 5. Fixed effects from linear mixed-effects models of each speech measure over time

| **Term** | **Estimate** | ***SE*** | ***df*** | ***t*** | ***p*** | **95% CI** |
|---|---|---|---|---|---|---|
| ***SW PVI*** | | | | | | |
| Diagnosis (nfvPPA) | 5.02 | 6.56 | 95.51 | 0.76 | .446 | [−8.00, 18.04] |
| Time (years) | 0.48 | 2.93 | 83.20 | 0.17 | .869 | [−5.33, 6.30] |
| Diagnosis (nfvPPA) × Time | −10.07 | 4.57 | 86.43 | −2.20 | .030 | [−19.16, −0.98] |
| ***SW duration (ms)*** | | | | | | |
| Diagnosis (nfvPPA) | 87.95 | 43.94 | 89.11 | 2.00 | .048 | [0.65, 175.26] |
| Time (years) | −24.39 | 17.75 | 79.79 | −1.37 | .173 | [−59.72, 10.94] |
| Diagnosis (nfvPPA) × Time | 135.44 | 27.82 | 82.41 | 4.87 | <.001 | [80.11, 190.78] |
| ***WS PVI*** | | | | | | |
| Diagnosis (nfvPPA) | −0.30 | 4.98 | 108.56 | −0.06 | .953 | [−10.17, 9.57] |
| Time (years) | 0.61 | 2.35 | 95.62 | 0.26 | .795 | [−4.06, 5.29] |
| Diagnosis (nfvPPA) × Time | −13.02 | 3.67 | 98.85 | −3.54 | .001 | [−20.31, −5.73] |
| ***WS duration (ms)*** | | | | | | |
| Diagnosis (nfvPPA) | 144.69 | 40.60 | 73.99 | 3.56 | .001 | [63.79, 225.59] |
| Time (years) | −1.63 | 11.01 | 69.66 | −0.15 | .883 | [−23.59, 20.34] |
| Diagnosis (nfvPPA) × Time | 72.24 | 17.35 | 70.76 | 4.16 | <.001 | [37.65, 106.83] |

*Note.* Models included diagnosis, time since baseline MRI and their interaction as fixed effects; lvPPA is the reference group. Time effects are expressed per year. The Time term is the annual slope in the lvPPA group and the Diagnosis × Time term is the difference in annual slope between nfvPPA and lvPPA. Diagnosis estimates are in the original units of each measure. Degrees of freedom were estimated with the Satterthwaite approximation. CI = confidence interval; nfvPPA = nonfluent variant of primary progressive aphasia; SE = standard error.

Supplementary Table 6. Estimated annual rate of change in each speech measure by group, and the between-group difference in slopes.

| Contrast | Slope | *SE* | *df* | *t* | *p* | 95% CI | *d / year* | 95% CI (d) |
|---|---|---|---|---|---|---|---|---|
| ***SW PVI*** | | | | | | | | |
| lvPPA | 0.48 | 2.93 | 83.20 | 0.17 | .869 | [−5.33, 6.30] | 0.02 | [−0.18, 0.22] |
| nfvPPA | −9.58 | 3.52 | 88.71 | −2.73 | .008 | [−16.57, −2.60] | −0.33 | [−0.57, −0.09] |
| nfvPPA – lvPPA | −10.07 | 4.57 | 86.43 | −2.20 | .030 | [−19.16, −0.98] | −0.35 | [−0.66, −0.03] |
| ***SW duration (ms)*** | | | | | | | | |
| lvPPA | −24.39 | 17.75 | 79.79 | −1.37 | .173 | [−59.72, 10.94] | −0.13 | [−0.31, 0.06] |
| nfvPPA | 111.05 | 21.42 | 84.25 | 5.19 | <.001 | [68.46, 153.64] | 0.58 | [0.36, 0.80] |
| nfvPPA – lvPPA | 135.44 | 27.82 | 82.41 | 4.87 | <.001 | [80.11, 190.78] | 0.71 | [0.42, 1.00] |
| ***WS PVI*** | | | | | | | | |
| lvPPA | 0.61 | 2.35 | 95.62 | 0.26 | .795 | [−4.06, 5.29] | 0.03 | [−0.18, 0.24] |
| nfvPPA | −12.41 | 2.82 | 101.12 | −4.40 | <.001 | [−18.00, −6.81] | −0.56 | [−0.82, −0.31] |
| nfvPPA − lvPPA | −13.02 | 3.67 | 98.85 | −3.54 | .001 | [−20.31, −5.73] | −0.59 | [−0.92, −0.26] |
| ***WS duration (ms)*** | | | | | | | | |
| lvPPA | −1.63 | 11.01 | 69.66 | −0.15 | .883 | [−23.59, 20.34] | −0.01 | [−0.14, 0.12] |
| nfvPPA | 70.61 | 13.40 | 71.52 | 5.27 | <.001 | [43.89, 97.34] | 0.41 | [0.25, 0.56] |
| nfvPPA − lvPPA | 72.24 | 17.35 | 70.76 | 4.16 | <.001 | [37.65, 106.83] | 0.41 | [0.22, 0.61] |

*Note.* Slopes are estimated marginal trends from the linear mixed-effects models, expressed per year. NfvPPA − lvPPA is the difference between group slopes. d / year is the standardised rate of change per year. CI = confidence interval; nfvPPA= nonfluent variant of primary progressive aphasia; lvPPA: logopenic-variant of primary progressive aphasia; SE = standard error.

Neuroimaging supplementary results

##### *Baseline FDC results across all tracts*

Supplementary Table 7. Baseline white matter tracts showing significant fibre density and cross-section (FDC) differences in nfvPPA compared to controls

| Tract | Side | Total fixels | Sig. fixels | Extent (%) | Mean (SD) (%) | Median (%) | Range (%) |
| --- | --- | --- | --- | --- | --- | --- | --- |
| Corpus callosum – anterior midbody (CC) | – | 10,770 | 2,034 | 18.89 | 26.6 (7.9) | 25.0 | 11.5–55.5 |
| Superior longitudinal fasciculus II (SLF II) | L | 13,389 | 2,446 | 18.27 | 26.1 (5.9) | 25.2 | 12.5–44.7 |
| Arcuate fasciculus (AF) | L | 20,940 | 2,946 | 14.07 | 25.0 (6.8) | 23.6 | 10.4–49.4 |
| Superior longitudinal fasciculus III (SLF III) | L | 7,866 | 1,038 | 13.20 | 22.4 (3.6) | 21.9 | 13.0–35.8 |
| Thalamo-precentral (T PREC) | L | 10,983 | 1,367 | 12.45 | 28.6 (8.1) | 27.4 | 13.0–55.5 |
| Superior longitudinal fasciculus I (SLF I) | L | 11,791 | 1,254 | 10.64 | 28.0 (5.9) | 27.3 | 14.3–44.7 |
| Corticospinal tract (CST) | L | 7,454 | 790 | 10.60 | 28.8 (8.6) | 27.3 | 13.1–55.5 |
| Striato-precentral (ST PREC) | L | 12,633 | 1,286 | 10.18 | 28.0 (7.7) | 26.7 | 13.0–55.5 |
| Corpus callosum – rostral body (CC) | – | 7,499 | 755 | 10.07 | 24.4 (9.0) | 23.6 | 11.0–44.4 |
| Striato-premotor (ST PREM) | L | 7,334 | 503 | 6.86 | 30.2 (7.0) | 30.5 | 12.5–44.4 |
| Corpus callosum – posterior midbody (CC) | – | 9,970 | 638 | 6.40 | 21.7 (3.8) | 21.4 | 11.5–38.4 |
| Thalamo-premotor (T PREM) | L | 8,124 | 438 | 5.39 | 30.3 (7.0) | 30.4 | 12.5–44.4 |
| Corpus callosum – genu (CC) | – | 37,112 | 1,745 | 4.70 | 19.9 (4.6) | 19.4 | 11.0–38.7 |

| | | | | | | | |
| --- | --- | --- | --- | --- | --- | --- | --- |
| Striato-postcentral (ST POSTC) | L | 9,134 | 286 | 3.13 | 24.6 (5.7) | 23.5 | 14.6–42.2 |
| Middle longitudinal fasciculus (MLF) | L | 20,858 | 511 | 2.45 | 19.4 (4.7) | 19.6 | 10.4–40.5 |
| Striato-parietal (ST PAR) | L | 23,104 | 518 | 2.24 | 23.8 (4.4) | 23.1 | 14.6–40.6 |
| Fronto-pontine tract (FPT) | L | 15,621 | 247 | 1.58 | 20.2 (3.0) | 19.8 | 13.6–28.0 |
| Thalamo-premotor (T PREM) | R | 6,193 | 94 | 1.52 | 27.6 (3.6) | 27.0 | 20.9–39.8 |
| Striato-premotor (ST PREM) | R | 5,949 | 86 | 1.45 | 27.2 (3.7) | 26.5 | 20.1–39.8 |
| Thalamo-prefrontal (T PREF) | L | 21,550 | 263 | 1.22 | 20.5 (3.1) | 20.0 | 13.6–28.0 |
| Striato-prefrontal (ST PREF) | L | 21,573 | 256 | 1.19 | 20.4 (3.1) | 19.9 | 13.0–28.0 |
| Thalamo-postcentral (T POSTC) | L | 6,608 | 75 | 1.13 | 24.5 (6.3) | 22.4 | 15.3–38.4 |
| Superior thalamic radiation (STR) | L | 5,103 | 56 | 1.10 | 21.0 (2.6) | 19.9 | 16.9–27.7 |
| Thalamo-precentral (T PREC) | R | 10,234 | 94 | 0.92 | 25.2 (4.0) | 25.0 | 17.9–37.2 |
| Striato-precentral (ST PREC) | R | 12,044 | 84 | 0.70 | 26.8 (4.1) | 26.9 | 17.9–35.6 |
| Parieto-occipital pontine tract (POPT) | L | 14,121 | 91 | 0.64 | 22.7 (3.8) | 22.0 | 15.3–34.1 |
| Thalamo-parietal (T PAR) | L | 18,381 | 110 | 0.60 | 22.7 (3.5) | 22.2 | 15.4–35.4 |
| Corpus callosum – isthmus (CC) | – | 40,663 | 143 | 0.35 | 16.7 (4.0) | 15.4 | 11.5–28.4 |
| Corticospinal tract (CST) | R | 7,888 | 25 | 0.32 | 22.9 (2.4) | 23.3 | 18.0–27.2 |
| Fronto-pontine tract (FPT) | R | 13,965 | 40 | 0.29 | 24.1 (4.1) | 23.0 | 18.4–33.0 |

| | | | | | | | |
|---|---|---|---|---|---|---|---|
| Striato-prefrontal (ST PREF) | R | 20,016 | 14 | 0.07 | 21.6 (2.3) | 20.5 | 19.7–27.5 |
| Thalamo-prefrontal (T PREF) | R | 19,879 | 13 | 0.07 | 21.5 (2.7) | 20.3 | 18.6–27.5 |
| Superior thalamic radiation (STR) | R | 4,398 | 2 | 0.05 | 22.7 (4.2) | 22.7 | 19.7–25.6 |
| Cingulum (CG) | L | 14,256 | 4 | 0.03 | 24.4 (1.7) | 24.2 | 23.0–26.2 |
| Striato-occipital (ST OCC) | L | 10,520 | 2 | 0.02 | 16.0 (0.4) | 16.0 | 15.7–16.3 |
| Superior longitudinal fasciculus II (SLF II) | R | 15,841 | 2 | 0.01 | 20.9 (1.1) | 20.9 | 20.1–21.7 |
| Superior longitudinal fasciculus I (SLF I) | R | 13,927 | 1 | <0.01 | 22.7 (–) | 22.7 | 22.7–22.7 |
| Striato-parietal (ST PAR) | R | 24,072 | 1 | <0.01 | 24.2 (–) | 24.2 | 24.2–24.2 |

Only tracts containing at least one significant fixel are shown (%_extent > 0); 33 of 71 tracts with no significant fixels were omitted. Total fixels = number of fixels within the tract; Sig. fixels = number of significant fixels within the tract; Extent = percentage of tract fixels that were significant; Effect = percentage effect across significant fixels. SD is not reported for tracts with a single significant fixel. L = left; R = right; CC = corpus callosum; ST = striatal; T = thalamic.

Supplementary Table 8. Baseline white matter tracts showing significant fibre density and cross-section (FDC) differences in lvPPA compared to controls

| Tract | Side | Total fixels | Sig. fixels | Extent (%) | Mean (SD) effect (%) | Median effect (%) | Range effect (%) |
|---|---|---|---|---|---|---|---|
| Middle longitudinal fasciculus (MLF) | L | 20,858 | 164 | 0.79 | 28.8 (6.2) | 29.0 | 14.1–42.3 |
| Arcuate fasciculus (AF) | L | 20,940 | 132 | 0.63 | 27.5 (4.6) | 26.9 | 18.7–42.2 |
| Fornix (FX) | L | 583 | 3 | 0.51 | 19.2 (0.7) | 19.1 | 18.5–19.9 |
| Superior longitudinal fasciculus II (SLF II) | L | 13,389 | 66 | 0.49 | 34.0 (4.5) | 33.8 | 21.1–42.3 |
| Striato-occipital (ST OCC) | L | 10,520 | 49 | 0.47 | 26.3 (4.2) | 26.5 | 14.1–35.6 |
| Inferior fronto-occipital fasciculus (IFO) | L | 18,802 | 53 | 0.28 | 27.3 (4.0) | 27.2 | 14.1–35.6 |
| Striato-parietal (ST PAR) | L | 23,104 | 48 | 0.21 | 28.6 (7.6) | 30.0 | 14.1–42.3 |
| Thalamo-occipital (T OCC) | L | 9,094 | 8 | 0.09 | 28.1 (6.4) | 29.9 | 15.9–35.6 |
| Optic radiation (OR) | L | 8,181 | 5 | 0.06 | 31.1 (3.6) | 30.2 | 26.6–35.6 |
| Inferior longitudinal fasciculus (ILF) | L | 8,238 | 5 | 0.06 | 25.7 (1.9) | 25.6 | 22.9–28.0 |
| Thalamo-parietal (T PAR) | L | 18,381 | 9 | 0.05 | 27.4 (5.5) | 28.7 | 14.1–33.2 |
| Corpus callosum – isthmus (CC) | – | 40,663 | 16 | 0.04 | 25.8 (4.3) | 24.9 | 20.1–33.6 |
| Parieto-occipital pontine tract (POPT) | L | 14,121 | 2 | 0.01 | 29.1 (2.1) | 29.1 | 27.5–30.6 |
| Superior longitudinal fasciculus III (SLF III) | L | 7,866 | 1 | 0.01 | 33.0 (–) | 33.0 | 33.0–33.0 |

Only tracts containing at least one significant fixel are shown (%_extent > 0); 57 of 71 tracts with no significant fixels were omitted. Total fixels = number of fixels within the tract; Sig. fixels = number of significant fixels within the tract; Extent = percentage of tract fixels that were significant; Effect = percentage effect across significant fixels. SD is not reported for tracts with a single significant fixel. L = left; R = right; CC = corpus callosum; ST = striatal; T = thalamic.

Supplementary Table 9. Baseline white matter tracts showing significant fibre density and cross-section (FDC) differences in nfvPPA compared to lvPPA

| Tract | Side | Total fixels | Sig. fixels | Extent (%) | Mean (SD) effect (%) | Median effect (%) | Range effect (%) |
| --- | --- | --- | --- | --- | --- | --- | --- |
| Corpus Callosum (CC 3) | – | 7499 | 508 | 6.77 | 18.59 (5.43) | 17.0 | 12.5–40.0 |
| Corpus Callosum (CC 4) | – | 10770 | 503 | 4.67 | 20.36 (3.14) | 19.9 | 14.7–34.0 |
| Corpus Callosum (CC 2) | – | 37112 | 960 | 2.59 | 17.98 (2.70) | 17.8 | 12.5–34.0 |
| Corpus Callosum (CC 5) | – | 9970 | 219 | 2.20 | 19.90 (1.58) | 20.1 | 15.5–22.3 |
| Striato-premotor (ST PREM) | L | 7334 | 108 | 1.47 | 27.50 (6.70) | 27.7 | 13.6–42.1 |
| Thalamo-premotor (T PREM) | L | 8124 | 106 | 1.30 | 26.50 (6.46) | 26.3 | 13.6–42.1 |
| Corticospinal tract (CST) | L | 7454 | 46 | 0.62 | 22.99 (2.85) | 22.3 | 17.9–29.3 |
| Thalamo-precentral (T PREC) | L | 10983 | 61 | 0.56 | 23.30 (3.11) | 23.1 | 17.9–31.0 |
| Striato-precentral (ST PREC) | L | 12633 | 57 | 0.45 | 22.21 (2.54) | 21.9 | 17.9–31.0 |
| Superior Longitudinal Fasciculus II (SLF II) | L | 13389 | 57 | 0.43 | 34.81 (5.83) | 35.9 | 20.1–43.0 |
| Arcuate fasciculus (AF) | L | 20940 | 84 | 0.40 | 31.08 (7.56) | 31.9 | 17.9–43.0 |
| Superior Longitudinal Fasciculus I (SLF I) | L | 11791 | 20 | 0.17 | 33.83 (3.59) | 33.9 | 27.5–40.0 |
| Thalamo-premotor (T PREM) | R | 6193 | 6 | 0.10 | 28.71 (2.24) | 28.3 | 26.8–33.0 |
| Striato-premotor (ST PREM) | R | 5949 | 5 | 0.08 | 29.88 (3.39) | 28.4 | 26.8–34.0 |

| | | | | | | | |
|---|---|---|---|---|---|---|---|
| Frontopontine (FPT) | L | 15621 | 10 | 0.06 | 19.90 (1.70) | 19.4 | 18.0–23.1 |
| Superior Longitudinal Fasciculus III (SLF III) | L | 7866 | 5 | 0.06 | 20.74 (0.47) | 20.9 | 20.1–21.2 |
| Superior thalamic radiation (STR) | L | 5103 | 2 | 0.04 | 20.99 (0.35) | 21.0 | 20.7–21.2 |
| Thalamic-precentral (T PREC) | R | 10234 | 3 | 0.03 | 29.62 (3.05) | 28.7 | 27.2–33.0 |
| Striato-precentral (ST PREC) | R | 12044 | 3 | 0.02 | 28.39 (0.46) | 28.2 | 28.1–28.9 |
| Thalamo-prefrontal (T PREF) | L | 21550 | 4 | 0.02 | 21.26 (1.34) | 21.0 | 19.9–23.1 |
| Striato-prefrontal (ST PREF) | L | 21573 | 2 | 0.01 | 20.99 (0.35) | 21.0 | 20.7–21.2 |
| Frontopontine (FPT) | R | 7499 | 508 | 0.01 | 18.59 (5.43) | 17.0 | 12.5–40.0 |

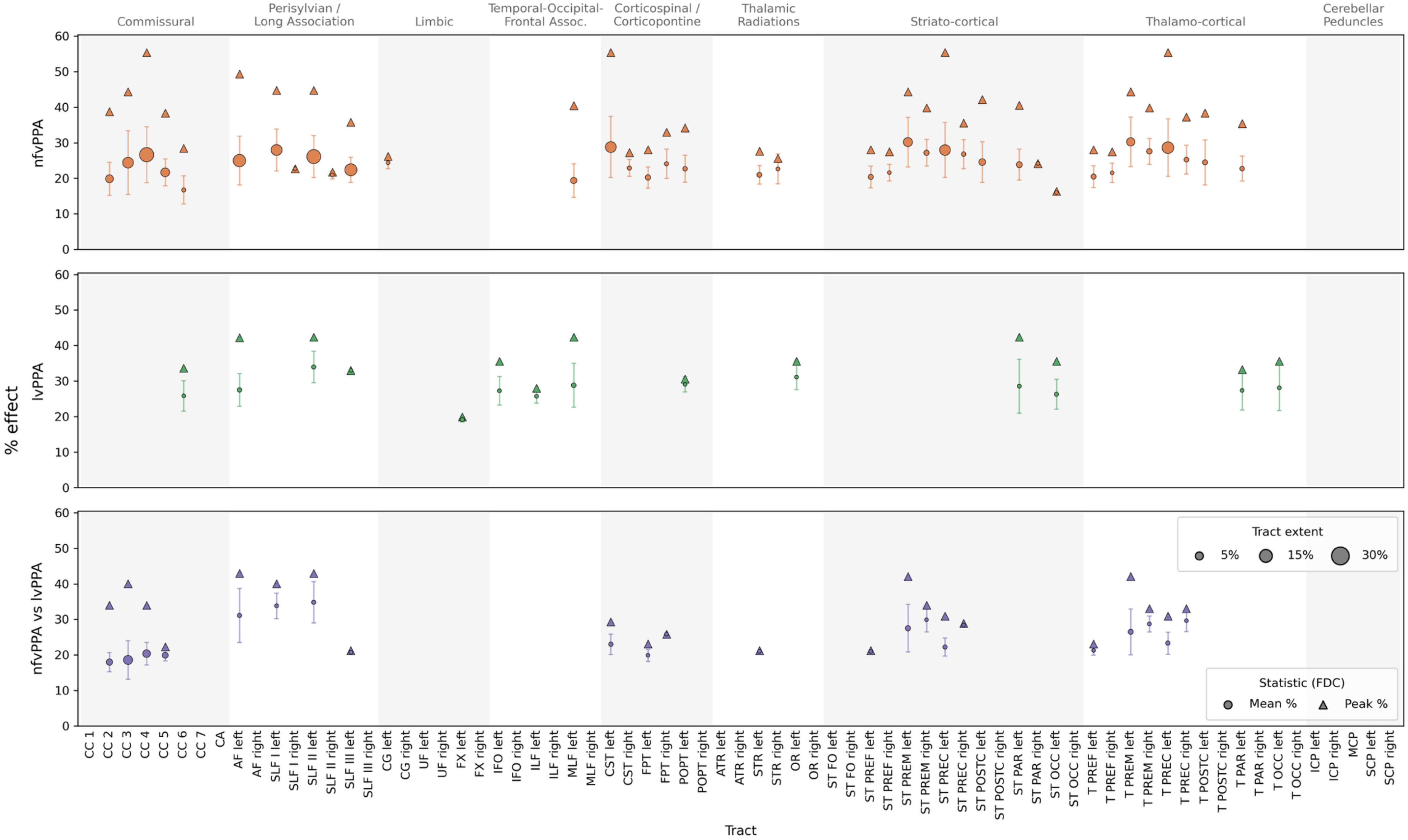


Supplementary Figure 1. Tract-level summary of baseline FDC of whole-brain results comparing nfvPPA (top) and lvPPA (middle) to controls, and nfvPPA < lvPPA (bottom)

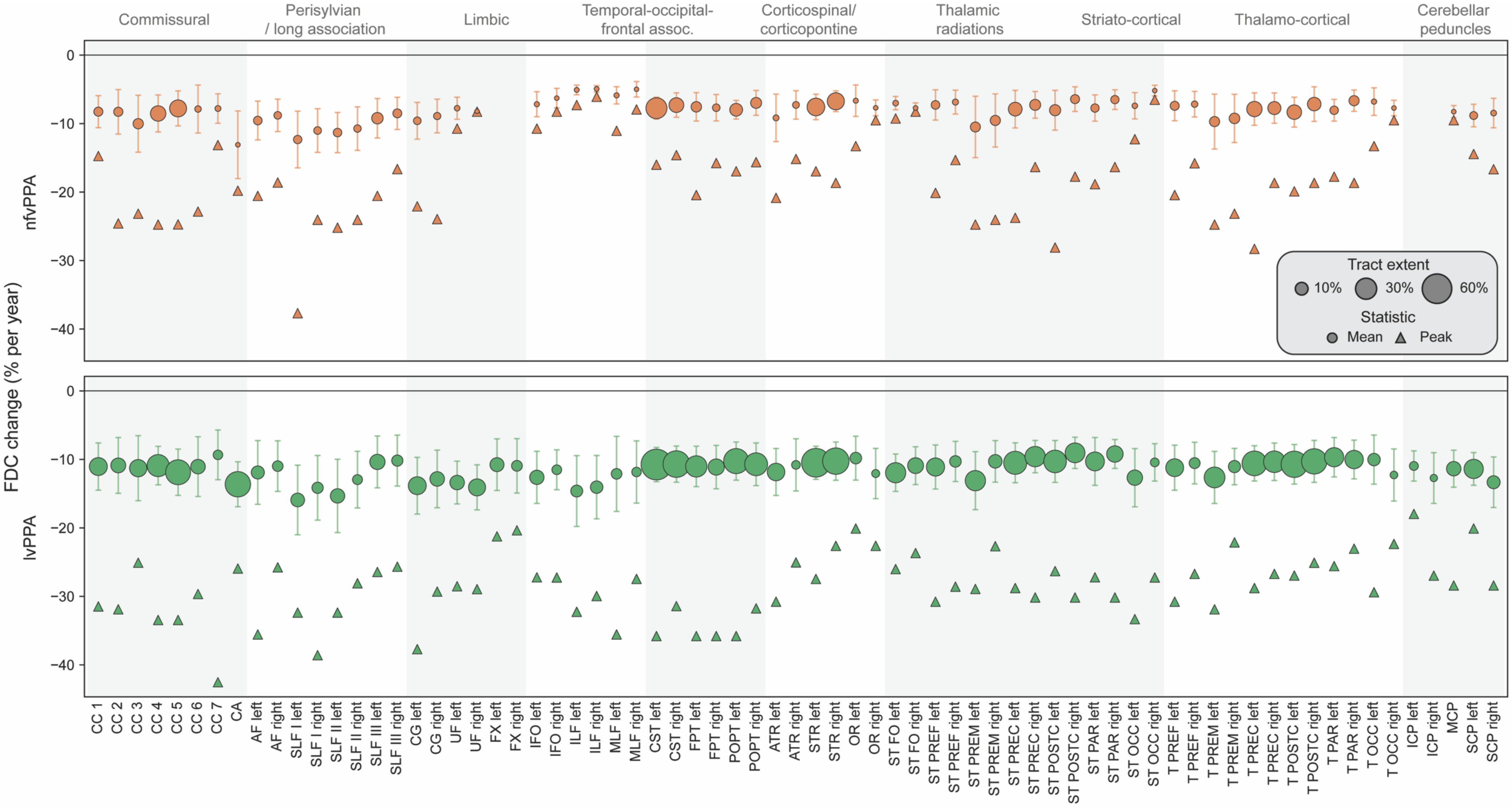


Supplementary Figure 2. Tract-level summary of longitudinal FDC whole-brain results comparing nfvPPA slope (top) and lvPPA slope (bottom) over time.

Supplementary Figure 3. Associations between change in WM and change in speech metrics in nfvPPA

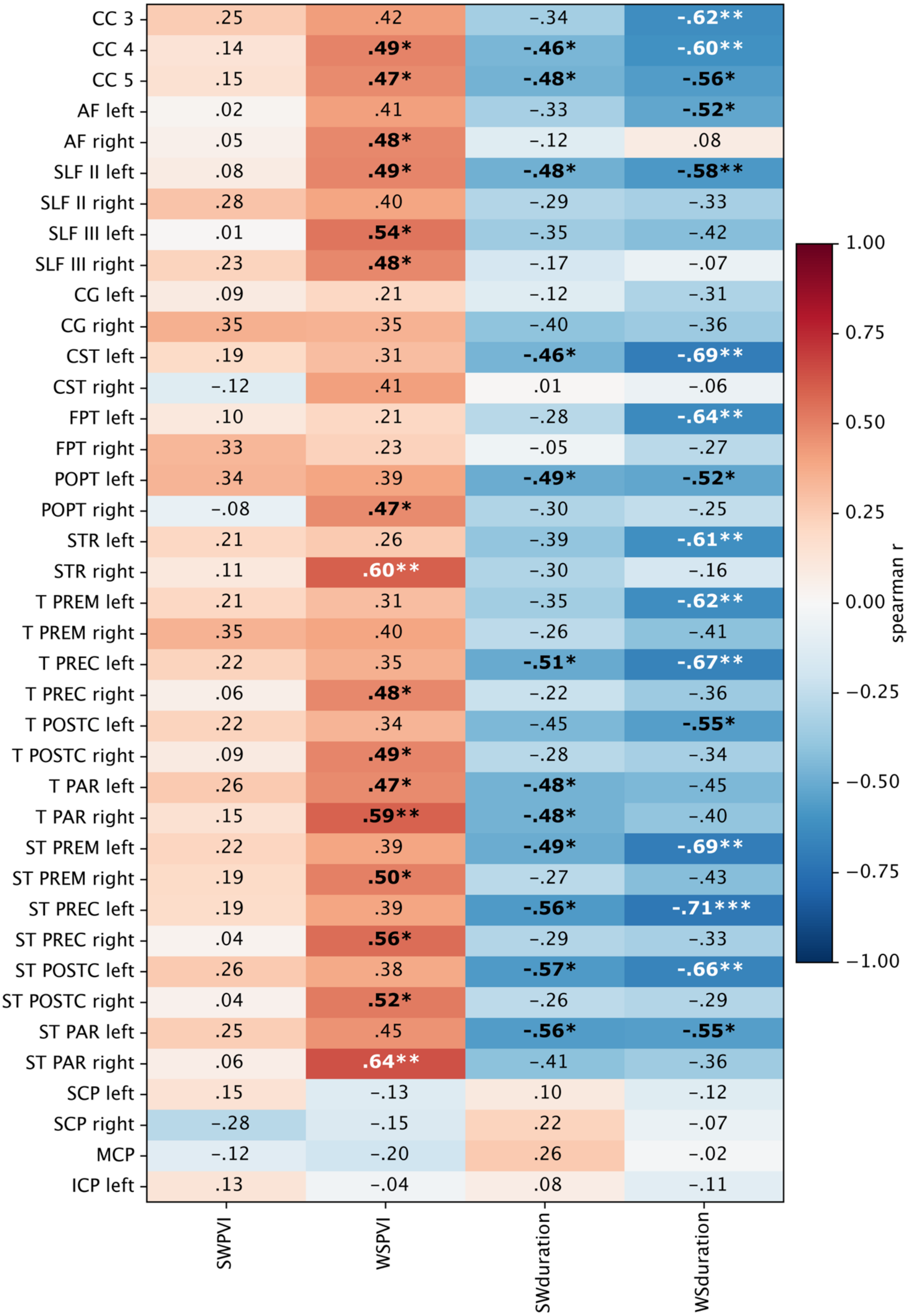

Note. *$p<.05$; **$p<.01$; ***$p<.001$ uncorrected. White bolded text where $r > | .6|$

Supplementary Figure 4. Associations between change in WM and change in speech metrics in lvPPA.

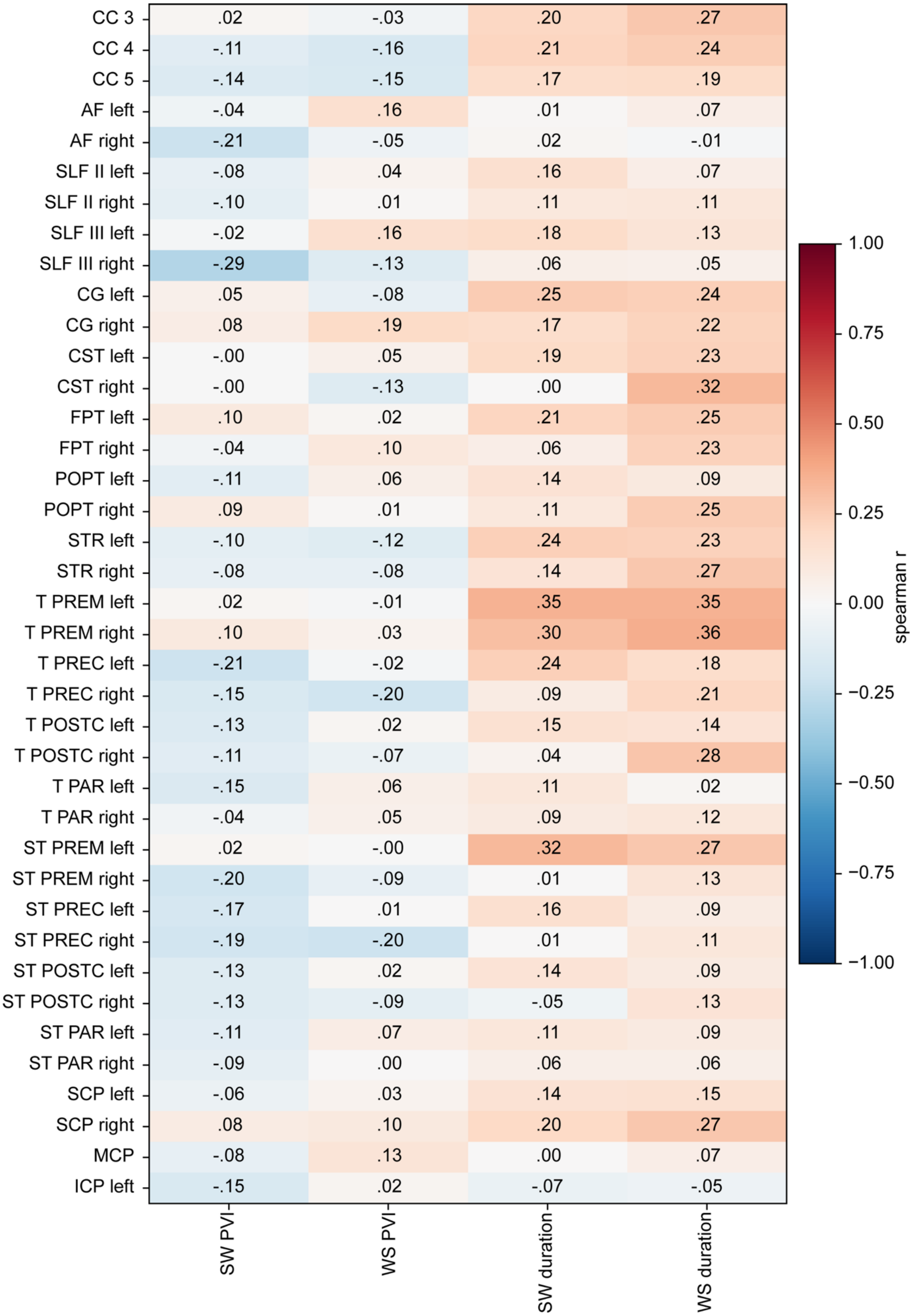
